# The replicability of depression-related gray matter findings: a series of preregistered direct replications

**DOI:** 10.64898/2026.12.17.26370773

**Authors:** Janik Goltermann, Luisa Altegoer, Linnea Bennemann, Cara Böhmer, Melissa Bortfeldt, Lisa Brüwer, Chiara Frigge, Joana Gebker, Aleksandra Gladysh, Rebekka Hänisch, Ibrahim Haj Mustafa, Alpay Kantoglu, Emma Kleimann, Moritz Kokalj, Emma Kosmalla, Berit Lauf, Annika Monnerjahn, Mona Ortjohann, Annika Rohde, Mailin Seckinger, Viktoria Stachnik, Pauline von Seckendorff, Tessa Vormweg, Juan Weber García, Dorothee Weyers, Natalia Zacarías Föhrding, Jochen Bauer, Dunya Bedir, Katharina Dohm, Kira Flinkenflügel, Dominik Grotegerd, Marius Gruber, Tim Hahn, Vincent Hammes, Anne Hildebrand, Hamidreza Jamalabadi, Anna Kraus, Hannah Meinert, Susanne Meinert, Sara Papenbrock, Elisa Rehbein, Sophia-Marie Reinel, Jonathan Repple, Theresa Slump, Frederike Stein, Lea Teutenberg, Sarah Wellms, Nils R. Winter, Elisabeth J. Leehr, Ronny Redlich, Klaus Berger, Tilo Kircher, Udo Dannlowski, Nils Opel

## Abstract

**Background:** The replicability of psychiatric neuroimaging findings has been increasingly questioned. Yet direct replications of individual findings in this domain are rare. Also, it is unclear how MRI replications can be conducted and how replication success should be evaluated.

**Methods:** We applied a preregistered, standardized protocol to a series of direct replications of published voxel-based gray matter findings related to depression, including associations with diagnosis, clinical subtypes, symptoms, traits and risk factors. We assessed the feasibility and validity of the protocol and its success criteria, and estimated replication success rates. Published findings were selected from a systematic literature search and replicated in data from five cohorts focused on depression comprising MRI data from more than 6,000 participants with and without depression. Replication success was defined as a significant effect within an anatomical region of interest (primary criterion), within spheres around the original peak, or at the peak coordinate itself. Study-level correlates of replication success were explored, including sample size and forecasts of replication success by the replication teams and the original authors.

**Results:** Twenty-nine replications were completed. Replication samples (median N = 481, range 34– 2,608) were a median of 4.2 times larger than the original samples (median N = 103, range 10–370). Depending on the criterion, 7% to 38% of original findings replicated successfully (primary criterion: 14%). Successful or partially successful replications included differences between adolescent- and adult-onset depression, associations with body-mass index, and gray matter increases after electroconvulsive therapy. No study-level characteristics significantly distinguished successful from unsuccessful replications. Descriptively, successful replications had larger original and replication samples (median 164 versus 103 and 1,307 versus 442) and higher field-weighted citation impact (2.6 versus 1.3). Forecasts by replication teams (estimated probability of success given the analysis plan, 46%) and original authors (65%) exceeded the observed success rates.

**Conclusion:** The results provide preliminary evidence of low replication rates for voxel-based gray matter findings related to depression. While the sole focus on one imaging modality and one disorder limit generalizability to the broader mental health neuroimaging literature, our findings warrant larger replication efforts in this domain.

## Introduction

MRI research has substantially shaped neurobiological models of depression, yet few of the individual findings underlying these models have been directly replicated. Gray matter structure is among the most frequently investigated outcomes. Voxel-based morphometry studies have related it to diagnosis and clinical subtypes, symptom dimensions, personality traits, clinical course and its prediction, treatment effects, and genetic and environmental risk factors. Many of these findings come from single studies with a few dozen to a few hundred participants.[1] Once published, they are cited, summarized in reviews and pooled in meta-analyses, thereby directly influencing neurobiological models and hypothesis generation for future studies.

Whether these individual findings replicate in new data remains largely unknown. In other fields, this question has been addressed through large-scale direct replication projects. When published findings in psychology, the social and behavioral sciences and preclinical biomedical research were systematically retested, only 36%, 55% and approximately 20% of findings were replicated, respectively.[2–4] There are compelling reasons to anticipate similar challenges in neuroimaging. Typical studies combine small samples with a very large number of statistical tests and considerable analytical flexibility, conditions under which false-positive and inflated results are likely.[1,5–8]

Empirical evidence increasingly supports these concerns, although it has mainly emerged from resampling analyses of large datasets and from studies of the cross-site replicability of case-control differences. Resampling analyses show that brain-wide associations with behavioral phenotypes are small and that estimates from small samples are unstable and inflated.[9] Similarly, in multi-site samples, maps of morphometric case-control differences for psychiatric and neurological disorders showed low agreement in their spatial pattern between sites, and for depression agreement did not exceed chance (median r = .01).[10] Another study showed that even in large samples (1,809 participants, including 861 patients with depression), maximum group differences were small across functional and structural MRI modalities (partial η^2^ ≤ .017).[11] In several thousand participants from cohorts that partly overlap with those used in the analyses reported here, gray matter reductions in depression replicated in some regions but not in the hippocampus (n = 4,021),[12] and gray matter correlates of childhood maltreatment largely did not replicate (n = 3,225).[13] Neither approach tests whether individual published findings hold up under the conditions in which they were obtained, although reviews, meta-analyses and neurobiological theories build on such findings.

A direct replication repeats a published analysis as closely as possible in independent data, testing the same hypothesis with the same methods.[17,29] It tests one specific claim under conditions defined before the data are analyzed, so that both success and failure are informative. Informal convergence, that is, similar results across studies that differ in samples, measures and analyses, can make a finding appear better established than it is. Reduced hippocampal volume, for example, is among the most frequently reported findings in depression, yet large-sample studies found the effect to be small or absent.[12,14,15]

Publication bias adds to this problem, as non-significant results often remain unpublished.[7,8] Preregistered direct replications are committed to being reported regardless of their outcome and, conducted systematically, estimate how much of a literature holds up and which study characteristics predict replicability. Yet they remain extremely rare in neuroimaging. When Boekel et al. directly replicated 17 published structural brain-behavior correlations, most were not supported.[16] To our knowledge, no systematic series of direct replications has been conducted in psychiatric neuroimaging.[1,16]

Two obstacles have limited the use of direct replications in neuroimaging. New data collection is expensive, and the spatially distributed nature of imaging findings makes it unclear what counts as a successful replication. Large, deeply phenotyped cohorts offer a way around the first obstacle, because they allow many findings to be replicated with existing data, often in larger samples. For the second obstacle, we recently proposed an MRI-tailored replication framework, including formal, quantifiable spatial criteria for replication success, which however has not been validated in practice yet.[17]

Here, we report a preregistered series of direct replications of published voxel-based gray matter findings related to depression, conducted with existing data from five cohorts. Findings were selected from a systematic literature search, and every replication followed the same standardized protocol: the key finding, sample and analysis plan were preregistered before any analysis, which was disclosed to the original study authors for additional feedback, original authors and replication teams forecast replication success, and success was evaluated with predefined spatial criteria. The primary criterion was a significant effect within the anatomical region of the original finding after family-wise error correction. We asked whether systematic direct replication with existing cohort data is feasible, how often the findings replicate, and which characteristics of the original studies and the replications are associated with replication success. We also assessed how the proposed formal criteria agree with each other and with subjective ratings of the replication teams.

## Results

### Overview of individual replications

#### Identification and selection of findings

To identify replication targets, we conducted a systematic literature search for voxel-based gray matter findings related to depression (see Methods), which yielded 6,243 records. Of these, 107 studies met the eligibility criteria (Fig. S5). Sixty of them were randomly selected and offered to the replication teams as the eligibility rating progressed, and teams chose freely among them, so that the selection was semi-random (see Methods). We report the 29 replications completed by November 2026 (Table S1).

#### Topics of original findings

The original findings were published between 2012 and 2024 (median 2016) and covered a broad range of topics: eleven group comparisons (six between patient subgroups, one before and after treatment, four between patients and healthy controls), eleven associations with continuous clinical or trait measures, six associations with genetic, environmental or familial risk factors, and one prediction of treatment response (Table S1). Two original findings came from cohorts that were also used for the replications (Opel et al., 2015; Redlich et al., 2015). For these, original and replication samples did not overlap. All findings except one (Sartorius et al., 2016; gray matter before and after electroconvulsive therapy) were cross-sectional.

#### Sample sizes

All replications used existing data from five large, deeply phenotyped cohorts with MRI data from more than 6,000 participants (see Methods), which allowed large replication samples. The median original sample size was 103 (interquartile range [IQR] 54–224, range 10–370) and the median replication sample size was 481 (IQR 282–1,050, range 34–2,608). Replication samples were larger than the original samples in all 29 replications, with a median 4.2-fold sample size increase (range 1.05–50.15; Fig. 1b).

**Figure 1.**
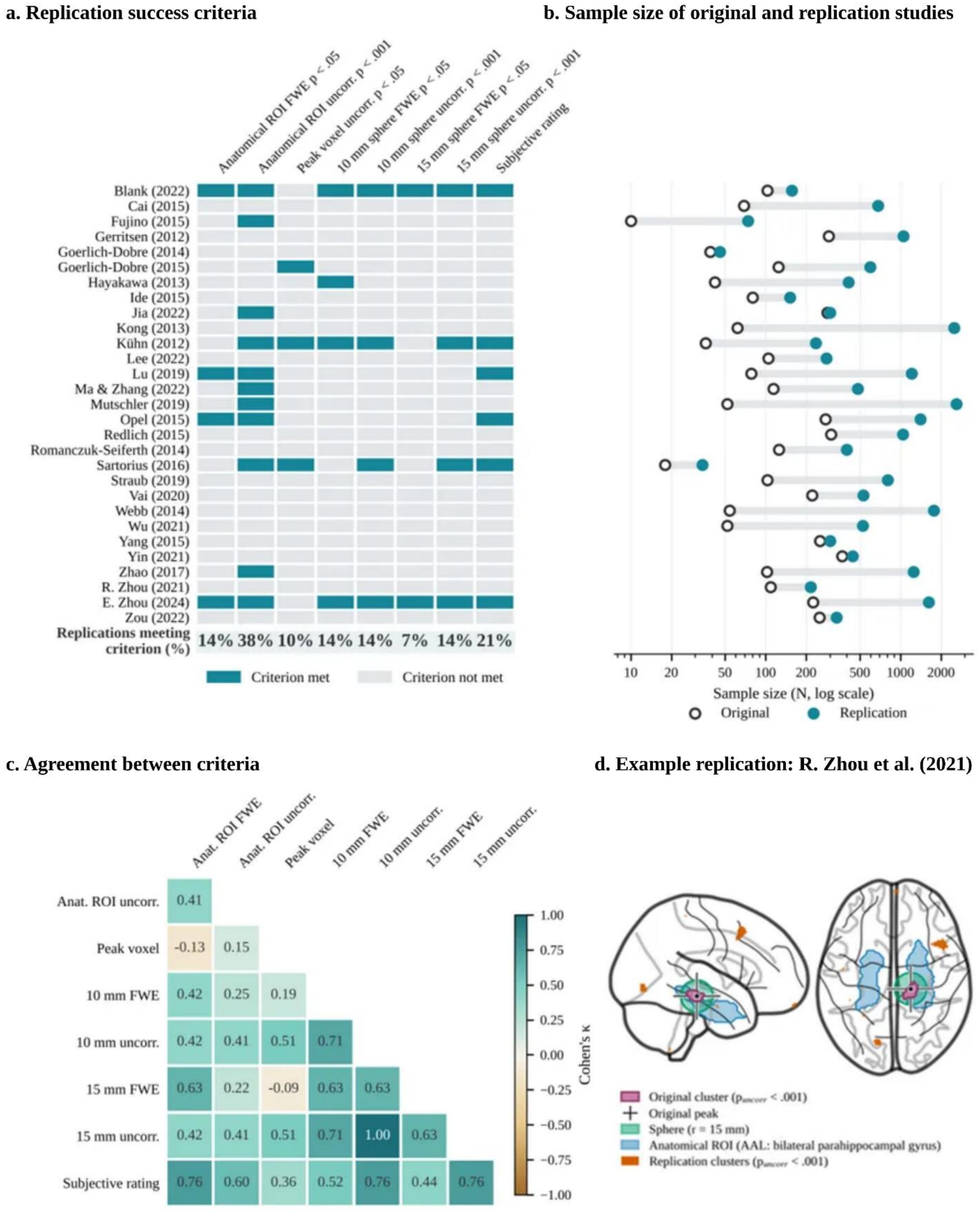
Replication outcomes. **a**, Criteria met by each replication (filled cells), sorted alphabetically, with the percentage of replications meeting each criterion. **b**, Original and replication sample sizes for each replication (log scale). **c**, Agreement between criteria (Cohen’s κ). **d**, Example replication of R. Zhou et al. (2021): original cluster and peak, 15-mm sphere, anatomical region of interest (AAL, bilateral parahippocampal gyrus) and replication clusters at uncorrected p < .001. FWE, family-wise error corrected; uncorr., uncorrected; ROI, region of interest. n = 29 replications.

#### Similarity to the original studies

The original predictor instrument and operationalization were used in 21 replications and the most similar available measure in the remaining 8 (Table S2). Replication teams rated the similarity between the original and the replication study at a mean of 4.1 (range 3.3–4.7; 20 replications) on a scale from 1 (not at all) to 5 (exact), and original authors of 11 findings at a mean of 3.6 (range 2.7–4.9; Table S5). Across the four rated domains, teams rated the predictor (mean 4.4) and the statistical analysis (4.3) as most similar, and the participant sample (3.7) as least similar. Original authors rated all domains lower and more uniformly (3.5–3.8).

#### Feasibility and original author feedback

Most replications were conducted within bachelor’s, master’s or medical doctoral theses and were supervised, or conducted entirely, by one doctoral researcher (L.A.). Including preregistration and author contact, a replication required about two months of part-time work by the doctoral researcher, or two to six months by a supervised student. The main practical obstacles were obtaining sufficiently detailed information from the original studies and defining the key finding. Original authors responded for 10 of the 29 replications (34%), but provided thresholded statistical maps for only 3, precluding evaluation of the planned criterion based on the original map. Ten of the original findings were statements resulting from multiple statistical tests. For example smaller volume in one group than in each of two other groups, an interaction with a specific direction in each subgroup, or both paths of a mediation (Supplementary Note 4 and Table S10). This resulted replication success to depend on several adjunctive criteria.

### Replication outcomes

#### Success rates

Four of 29 replications (14%; 95%-CI [5–31%]) met the primary criterion, a significant effect in the direction of the original finding within the anatomical region of the original cluster after family-wise error (FWE) correction (Fig. 1a). Success rates for the six secondary spatial criteria ranged from 7% to 38% (Fig. 2 and Table S3), and 13 replications (45%; 95%-CI [28–62%]) met at least one formal criterion. The preregistered hypothesis that fewer than 40% of findings would replicate was supported for the primary criterion (one-sided exact binomial test, p = .002) and for 5 of the 6 secondary criteria (Table S3).

**Figure 2.**
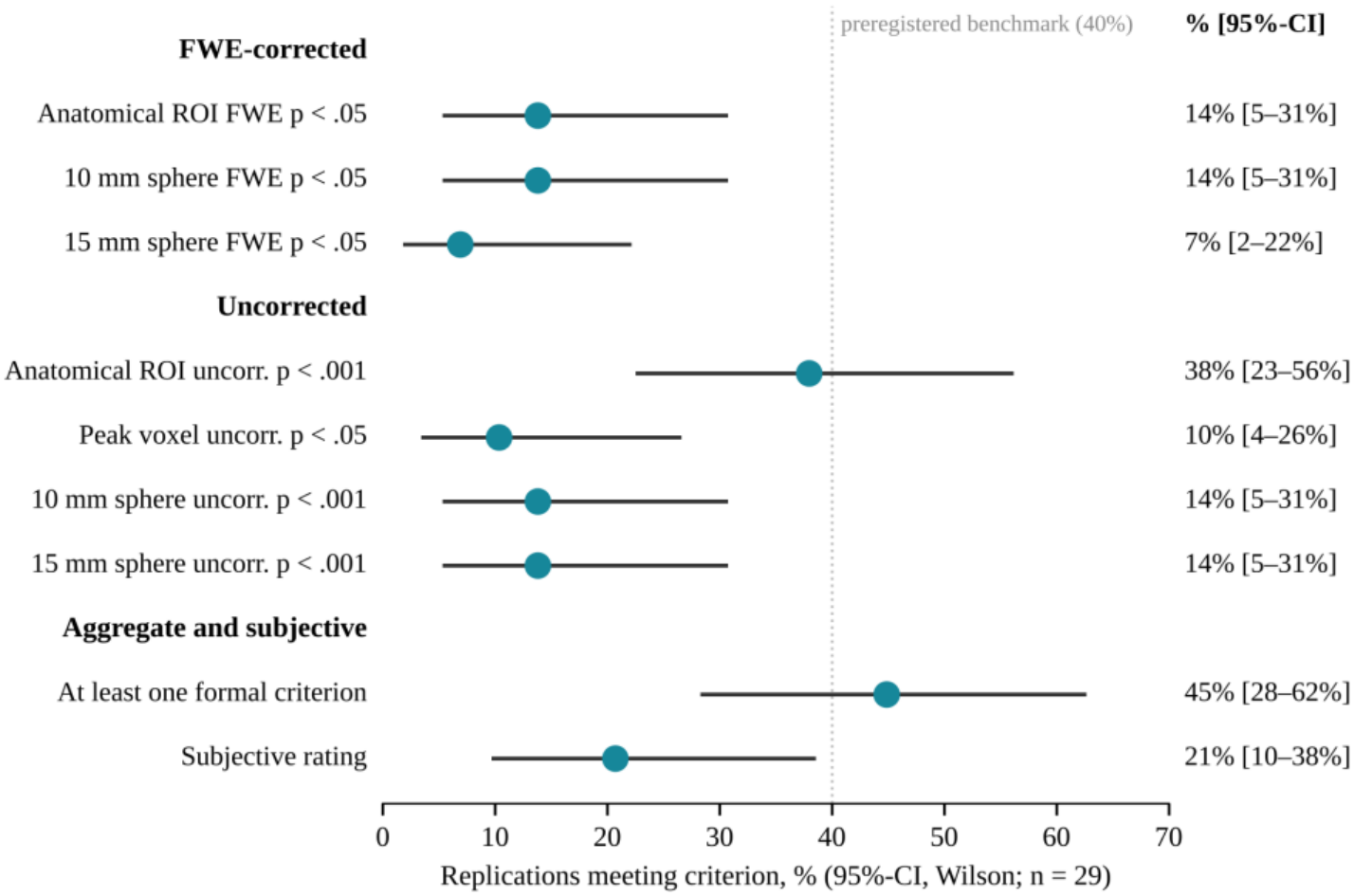
Replication success rates. Percentage of the 29 replications meeting each criterion, with 95%-CIs (Wilson). Criteria are grouped into FWE-corrected and uncorrected spatial criteria and into aggregate and subjective measures. At least one formal criterion, any of the seven spatial criteria met. Subjective rating, binary judgment of the replication team after the analysis. Dotted line, preregistered benchmark of 40%. FWE, family-wise error corrected; ROI, region of interest; uncorr., uncorrected.

As a preregistered informal criterion, replication teams also rated replication success subjectively after the analysis. Six of 29 replications (21%; 95%-CI [10–38%]) were rated as successful: the four that met the primary criterion and two that met most secondary criteria (Kühn et al., 2012; Sartorius et al., 2016). Rated probabilities of success had a median of 0% (range 0–95%; 16 of 29 rated 0%) and correlated with the number of formal criteria met (Spearman ρ = .76, p < .001). These ratings were not blind to the formal results (Supplementary Note 3).

#### Effect sizes

Original effect sizes were converted to partial r from the reported peak statistics. This was possible for 26 of 29 original findings. Of the remaining three, one reported only effects of a mediation model (Yin et al., 2021; path r = −.10 and −.20), one only an omnibus F statistic without direction (Vai et al., 2020; partial η = .41), and one no test statistics (Mutschler et al., 2019). The 26 original effects were large (median partial r = .48, IQR .33–.54, range .19–.95).

Replication effect sizes were computed as partial r for all 29 replications from the replication statistical maps, both at the original peak coordinate and as the largest effect within the anatomical region of interest (Table S7; test statistics for all spatial criteria in Figs. S6–S34). For findings defined by several pairwise contrasts, the effect of one contrast is given, as indicated in Table S7. At the original peak coordinates, replication effects were close to zero (median partial r = .02, IQR .00–.06, range −.11 to .43). They were in the original direction in 19 of the 28 replications with data at the peak. Within the anatomical region, the largest replication effects were also small (median partial r = .14, IQR .08–.16, range .03–.43). The largest effects within the 10-mm and 15-mm spheres around the original peak were similarly small (median partial r = .08, range .01–.43, and .11, range .02–.43; Table S7). For the 26 findings with both estimates, the replication effect was smaller than the original effect in all 26 at the peak (median ratio .04) and in 25 within the anatomical region (median ratio .32, IQR .19–.47; Wilcoxon signed-rank test, two-sided p < .001). The exception was adolescent- versus adult-onset depression (Blank et al., 2022; .39 versus .34). Original effect sizes and the largest replication effects in the anatomical region were not significantly correlated (ρ = .25, p = .21). For context, the largest effect in the original direction anywhere in the brain (exploratory whole-brain analysis) had a median partial r of .20 (IQR .14–.24, range .08–.49; Table S7), still well below the original effects.

#### Replication outcomes across depression-related variables

The four findings that met the primary criterion concerned adolescent- versus adult-onset depression, lower left dorsolateral prefrontal volume in adults reporting childhood trauma, associations of body-mass index with gray matter in depression, and anxious versus non-anxious depression. Findings on rumination and on temporal gray matter increases after electroconvulsive therapy met most secondary criteria. Seven findings met only a single criterion. The remaining 16 met none, including effects of a BDNF polymorphism, bipolar versus unipolar depression, sex differences and several symptom, trait, sleep and physical-activity measures (Fig. 1a and Figs. S6–S34).

#### Agreement between criteria

As an indicator of convergent validity, we examined agreement between the criteria. The criteria largely agreed but diverged in individual cases (Fig. 1a,c). Agreement ranged from κ = −.13 to κ = 1.00 (median .42). The sphere criteria agreed closely with each other (κ = .63–1.00). The peak-voxel criterion agreed least with the other criteria. It was the only criterion met in one replication and was not met in any of the four replications that met the primary criterion.

### Study-level characteristics associated with replication success

We examined characteristics of the original studies (sample size, open science practices, original authors’ forecasts, original effect size, journal impact factor and field-weighted citation impact) and of the replications (sample size, statistical power, similarity ratings and team forecasts) in relation to replication success. In line with the preregistration, we refer to them as predictors. They are distinct from the depression-related predictor variables tested within each study. Given the small number of successful replications, they were analyzed descriptively and exploratorily.

No predictor was significantly associated with the primary criterion after correction (all uncorrected p ≥.11 and p-FDR ≥ .67; Fig. 3). For the number of criteria met (0–7), no predictor was significant after correction either (strongest: team forecasts given the analysis plan, ρ = .50, p = .025, and field-weighted citation impact, ρ = .39, p = .044; all p-FDR ≥ .29; Table S5). Associations of each predictor with each success criterion varied in size and direction across criteria (Fig. 5). Uncorrected p < .05 occurred for field-weighted citation impact (four criteria and the number of criteria met), team forecasts given the analysis plan (anatomical ROI uncorrected and number of criteria met) and team forecasts under ideal conditions (peak voxel), none of them for the primary criterion.

**Figure 3.**
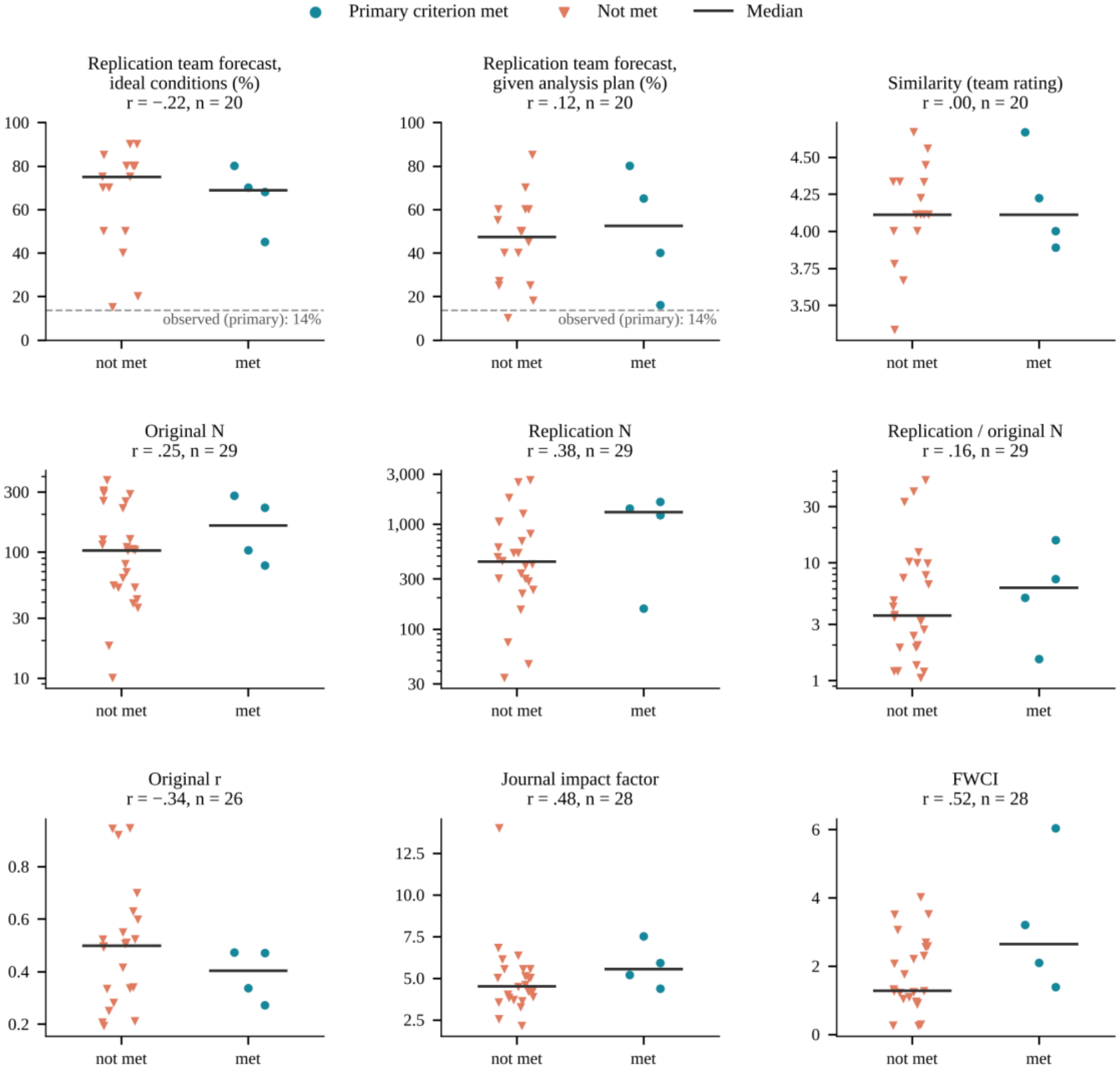
Replication team forecasts and study characteristics by primary criterion. Each panel shows the values of one variable for replications that met (teal circles) or did not meet (rust triangles) the primary criterion, with medians (horizontal bars). Panel titles give the rank-biserial r (positive values indicate higher values in successful replications) and the number of replications with available data. All p-FDR ≥ .67 after Benjamini–Hochberg correction across 13 predictors. Dashed line in the forecast panels, observed success rate for the primary criterion (14%). Sample sizes are shown on a log scale. The remaining predictors (open-science score, power, similarity ratings and binary forecasts of the original authors) are reported in Figs. S1 and S3 and Table S5. FWCI, field-weighted citation impact.

#### Sample size

Replications meeting the primary criterion had larger original samples (median 164 versus 103) and larger replication samples (median 1,306.5 versus 442) than unsuccessful replications. Neither difference was statistically significant (original sample size: rank-biserial r = .25, one-sided p = .22; replication sample size: r = .38, one-sided p = .13; both p-FDR = .40, corrected across the 9 predictors tested), and with only four successful replications these estimates were highly uncertain (Table S5).

#### Forecasts

Replication teams and original authors forecast replication success twice: under ideal replication conditions and for the replication as actually planned (given the replication analysis plan), each as a probability and as a binary yes/no judgment. Replication teams provided forecasts and similarity ratings for 20 of the 29 replications, and original authors for 11 findings. Given the replication analysis plan, teams forecast a mean probability of success of 46% (range 10–85%), and 10 of 20 expected their replication to succeed in binary ratings (Fig. 3). For the forecasts under ideal replication conditions, the corresponding values were 66% (15–90%) and 13 of 20. Original authors forecast a mean probability of 65% (20–90%) given the analysis plan and 72% (20–90%) under ideal conditions, and for binary ratings 10 of 11 expected their finding to replicate under both conditions. One of these 10 findings met the primary criterion. Team forecasts did not differ clearly between findings that met the primary criterion and those that did not, either given the analysis plan (median 53% versus 48%; rank-biserial r = .12, one-sided p = .38) or under ideal conditions (median 69% versus 75%; r = −.22, one-sided p = .75). They were also less accurate than a naive forecast that assigns every replication the observed success rate of 20% (Brier score .25 versus .16, where lower scores indicate more accurate forecasts).

#### Similarity

Similarity rated by the replication teams was not associated with replication success (median 4.1 in both groups; r = .00, one-sided p = .52). Exploratory analyses of the four rated domains gave a similar picture: no domain was clearly associated with success, and the largest descriptive association was for the similarity of the predictor (rank-biserial r = .48, one-sided p = .10), whereas similarity of MRI data and analysis and of the statistical model were descriptively negatively associated (r = −.06 and −.30; Table S11).

#### Power and original effect size

Assuming the original peak effect sizes, all 26 replications with available effect sizes had a power close to 1 at one-sided α = .05 (minimum .996) to detect an effect at this peak voxel. For half the original effect sizes, median power was .99 (range .67–1.00), and 22 of 26 replications had a power of at least .80. Conversely, the smallest effect that each replication could detect with 80% power at the peak voxel was a partial r of .11 at the median (range .05–.42 across replications), far below the original effect sizes (median .48; Fig. 4a,c). Despite this, the peak-voxel criterion, a single test at the original peak, was met in only 3 of 29 replications (Fig. S2). Because power for the original effect did not vary (all ≥ .996), it was not analyzed as a predictor. Original effect sizes decreased with original sample size (Spearman ρ = −.78; Fig. 4b) and were descriptively smaller for findings that met the primary criterion (median partial r = .40 versus .49; r = −.34, two-sided p = .32).

**Figure 4.**
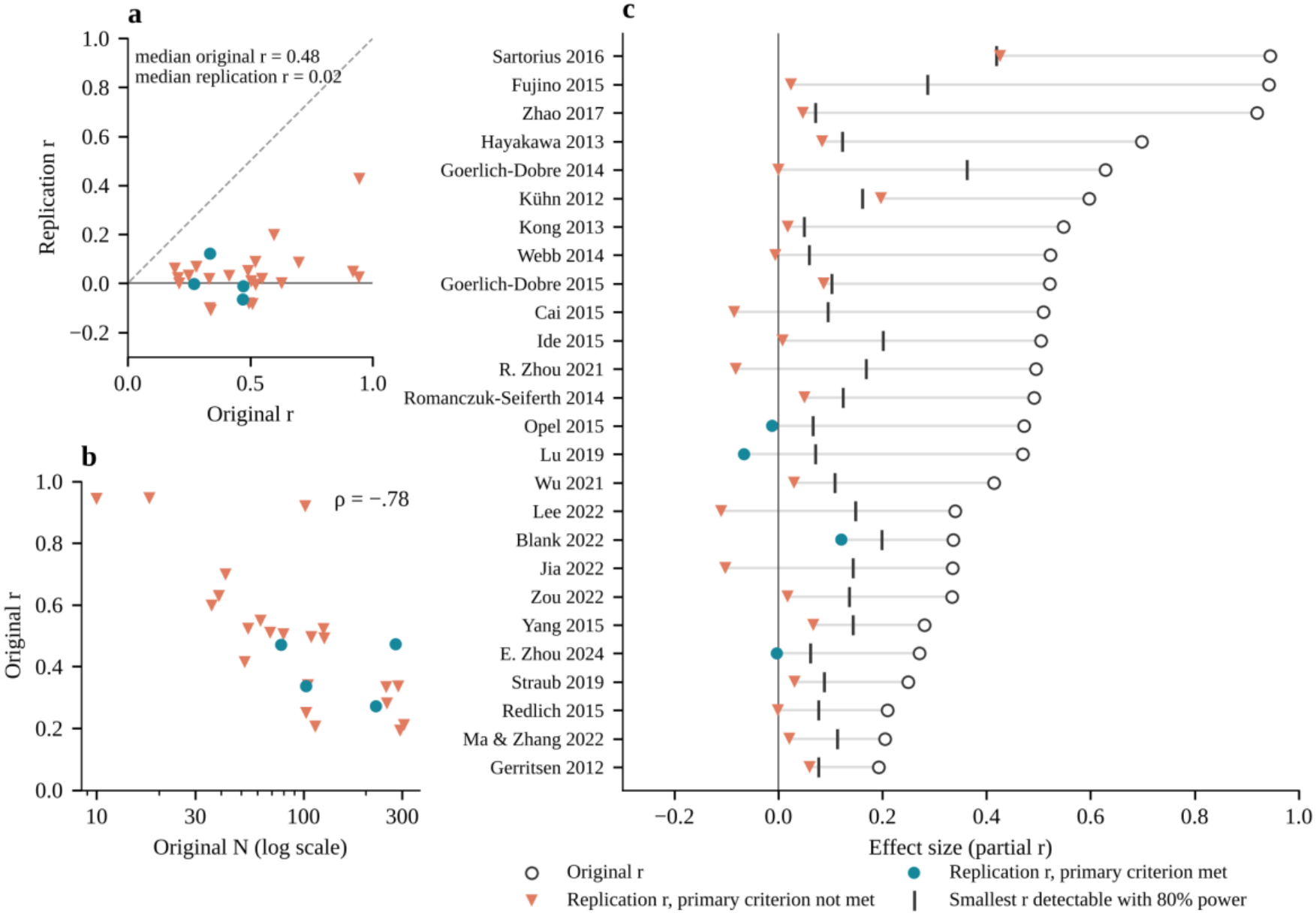
Effect sizes at the original peak coordinate. **a**, Original effect sizes (partial r at the reported peak) against replication effect sizes at the same coordinate, with the line of identity. **b**, Original effect size against original sample size (log scale); ρ, Spearman correlation. **c**, Original and replication effect sizes per replication, sorted by original effect size, with the smallest effect detectable with 80% power at the replication sample size (one-sided test at p < .05; vertical bars). Teal circles, primary criterion met; rust triangles, not met. n = 26 findings with an original effect size.

**Figure 5.**
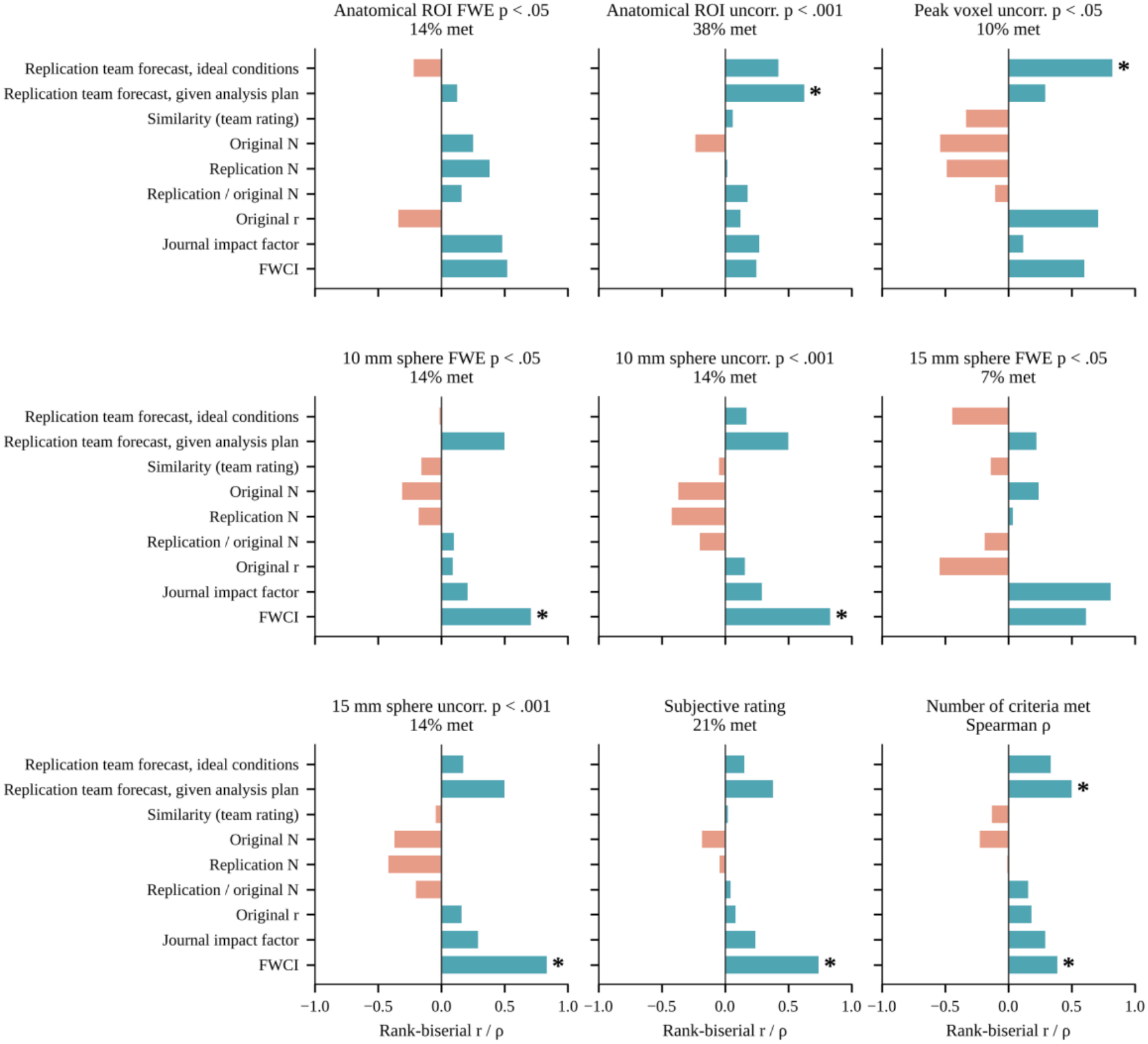
Associations of predictors with each success criterion. Rank-biserial r between each predictor and each binary criterion (positive values indicate higher values in replications that met the criterion) and Spearman ρ with the number of formal criteria met (0–7). Teal bars, positive associations; rust bars, negative associations. * p < .05, not corrected for the 81 tests shown. Panel titles give the percentage of replications meeting each criterion. Several criteria were met by only 2–4 replications, so these estimates are unstable. FWCI, field-weighted citation impact.

#### Open science practices

Open science practices were rare in the original studies (median score 0 of 6, range 0–1; all 29 studies rated). None of the studies had preregistered hypotheses or analysis plans, shared data or code, or initially provided unthresholded statistical maps. Three reported a within-study replication or validation. Two studies reported an a priori power analysis and four reported another justification of their sample size. Given this limited variation, the association with replication success was not informative (r = .17, one-sided p = .17).

#### Bibliometric characteristics

The original studies were published in journals with a median 5-year impact factor of 4.8 (range 2.1– 14.0; 28 studies) and had a median field-weighted citation impact of 1.57 (range 0.24–6.03; 28 studies), that is, they were cited about 1.6 times as often as comparable publications. Findings that met the primary criterion had descriptively higher values on both (impact factor median 5.5 versus 4.5, r = .48, two-sided p = .14; field-weighted citation impact median 2.6 versus 1.3, r = .52, two-sided p = .11).

Post hoc, we examined the volume of the anatomical regions of interest (median 33 cm^3^, range 3–284 cm^3^). Replications that met the uncorrected anatomical criterion had descriptively larger regions than those that did not (median 46 versus 29 cm^3^; r = .25, two-sided p = .28). The same held for the FWE-corrected (primary) criterion (median 104 versus 29 cm^3^; r = .40, two-sided p = .22). These post hoc tests were not included in the FDR correction.

## Discussion

This preregistered series of direct replications provides evidence that the replicability of published depression-related gray matter findings is low. Only 14% of replications yielded an effect in the targeted anatomical region after multiplicity correction. The study shows that systematic direct replication of published neuroimaging findings is feasible with existing cohort data. Twenty-nine replications were completed with replication samples a median of four times larger than the original samples.

Each replication provides additional evidence for or against the original claim. However, more importantly, because findings were drawn at random from the eligible literature before teams chose among them, the series as a whole gives a first, approximate estimate of how often published voxel-based gray matter findings related to depression replicate under a standardized protocol.

Our findings indicate that most of these individual voxel-based gray matter findings do not replicate in independent datasets when closely mirroring the original methods. This was the case despite using substantially larger replication samples, with many replications including thousands of participants. Even the most lenient replication success criteria yielded a rate of only 38% of successful replications, while appropriate correction for multiple testing resulted in a 14% success rate for an effect within the originally reported anatomical region.

In our series, no study characteristic was significantly associated with replication success, likely because of insufficient power (i.e., regarding the number of replications). Descriptively, findings were more often replicated when the original and replication samples were larger and when the original study was published in a journal with a higher impact factor and was cited more often. Team forecasts, mostly made by students with little neuroimaging experience, were well above the observed success rates and did not distinguish successful from unsuccessful replications. These patterns may indicate which characteristics to test in larger replication series. Replication failures need to be interpreted in the context of each original study, including its sample size and spatial target.

The replication success criteria agreed moderately to highly, which supports their convergent validity, but the choice of criterion changed the estimated success rate from 7% to 38%. This illustrates why replications of spatial findings need criteria defined before analysis.[17] The peak-voxel criterion diverged from the other criteria, which may indicate that a single coordinate is a less reliable target, as peak locations vary with smoothing, registration and sampling error.[18] Replications should therefore combine an anatomical criterion with a proximity-based criterion and report results at stringent and lenient thresholds. The size of the region where a replication effect is expected can also affect the corresponding replication success criteria. Larger target regions raise the chance of an uncorrected significant effect but make FWE correction stricter. In our data, replications that met either anatomical criterion had descriptively larger regions, so region size may have contributed to successes at both thresholds. Spheres and the peak voxel keep the search volume constant and therefore allow a fairer comparison across findings.

The observed success rates are a first, preliminary estimate from 29 findings in one domain and should not be generalized to neuroimaging as a whole. However, they are consistent with large-sample studies showing that gray matter correlates of depression are small and spatially diffuse.[11,12] Failures can have several reasons. The original findings may be false positives or inflated estimates, which is plausible given that original samples were small (median 103) relative to the effects that are realistic in this field.[8,9,11] The original effect sizes (median partial r = .48) were much larger than the effects typically observed in large samples.[9,11] All replications had high power to detect the original effect sizes at the peak voxel, and most also were highly powered to detect even an effect half of the original effect size (Table S7), so low power is unlikely to explain most failures. The replications also differed from the original studies in ways that can shift the location and size of effects. All replications used the same harmonized preprocessing rather than the original pipeline, scanners and acquisition protocols differed, and in some replications the instruments or the clinical characteristics of the samples differed, for example in medication status, illness stage or cultural background. At the same time, replication teams rated their replications as highly similar to the original studies (mean 4.1 on a scale from 1 to 5, original authors 3.6), 21 of 29 replications used the original instrument, and similarity was not even descriptively associated with replication success (r = .00). These differences are therefore unlikely to explain most failures, although they may matter for individual findings.[18]

These success rates are lower than or similar to those of replication projects in other fields, for example 36% in psychology,[2] although rates depend strongly on the success criterion and are hard to compare across fields.[3,4] In neuroimaging, Boekel et al. found little support for 17 structural brain-behavior correlations,[16] multi-cohort studies from our cohorts found small, partly replicating effects of depression on gray matter and non-replicating correlates of childhood maltreatment,[12,13] and case-control maps of psychiatric disorders showed low consistency across sites (median r ≤ .16).[10] The strong negative association between original sample size and original effect size in our series (ρ = −.78) is consistent with the inflation of effect sizes in small samples.[9,13]

The findings that replicated were heterogeneous, but several concerned effects that are large or well documented in independent work. Gray matter increases after electroconvulsive therapy were partly replicated despite a small replication sample (n = 34), consistent with large within-subject effects reported in multicenter studies[30,31]. This suggests that the original effect was not merely inflated but likely large. Associations between body-mass index and gray matter have likewise been reported in large samples[32]. By contrast, effects of genetic polymorphisms and associations with specific symptoms or traits did not replicate under any criterion. With 29 findings, this pattern should be interpreted as preliminary. It is, however, consistent with the expectation that findings with independently corroborated effects are more robust than findings from single studies. A large effect in a single small study is by itself not a reliable sign of robustness, as the inflated original effect sizes in our series show. Direct replication can separate these cases: it can confirm a truly large effect from a small study, as for electroconvulsive therapy, or show that a large effect was inflated.

The successful replication of lower left dorsolateral prefrontal volume in adults reporting childhood trauma (Lu et al., 2019) is noteworthy and seemingly at odds with earlier work by our own group. In a multiverse analysis of largely the same cohorts, gray matter correlates of childhood maltreatment did not replicate across cohorts.[13] The two studies used different approaches: the direct replication of one previously published finding and a systematic test of many brain-wide associations. Mirroring the original methods, including the characteristics of the population, the categorical operationalization of trauma exposure and the statistical model, may account for the different results.

Several challenges we encountered are relevant for future replication studies. First, findings that combined several analysis steps or tests were difficult to evaluate, so a replication should either test one prespecified, directional effect or define precisely how several tests are combined into one criterion, which may make the test more conservative. Second, the definition of the target region involved researcher degrees of freedom that need to be considered. Replication teams selected the atlas labels for the bilateral target region and could combine several clusters. This choice implies which spatial aspect of an effect is defined as the replication target: an effect anywhere within a broad area such as the temporal lobe, within one structure such as the hippocampus, or within a specific subregion such as the dentate gyrus. Even when an original study reports multiple clusters, it may discuss one specific region as its main finding. Replication protocols should therefore state this level explicitly a-priori. Third, original statistical maps were rarely available, so they can serve only as a secondary criterion.

The study has several limitations. First, despite this being the largest series of direct replications in the field of clinical MRI findings to date, the number of 29 replications is limited. This renders the success rates preliminary. Analyses of study-level predictors in particular had low power, and testing them requires a larger number of replications in future studies. Second, replication teams chose which eligible studies to replicate, and eligibility required that the original sample and predictor could be reconstructed in the available cohorts. The findings are therefore not a random sample of the literature and may favor common phenotypes and instruments. This limitation is inherent to any series of replications. Even large-scale projects that took explicit steps to limit such selection could not avoid it completely.[3] Third, all replications used five partly overlapping German cohorts and the same preprocessing pipeline. Thus, the replications are not independent from each other, with substantial overlap in participants across replication attempts. This limits generalization to other populations and methods. Fourth, all criteria tested local effects in or around the original region. Comparisons of whole-brain statistical maps are increasingly used to assess the consistency of findings across samples and capture effects that are spatially distributed.[10] Such comparisons require the original unthresholded maps, which were available for only three findings, so they could not be applied here.

## Conclusion

Systematic direct replication of neuroimaging findings is feasible with existing data using MRI-tailored replication protocols. In summary, our study indicates that replication rates for depression-related gray matter effects are low when directly mirroring original methods, even in large replication samples. In contrast, some findings with large effect sizes can be replicated successfully even in small samples (e.g., the effect of ECT on gray matter). Furthermore, while this study was not sufficiently powered to reliably identify study-level predictors of replication success, it provides preliminary first evidence regarding such potential predictors in the domain of psychiatric neuroimaging. These should be investigated in larger systematic replication studies.

## Methods

### Preregistration and deviations

The study design, eligibility criteria, success criteria and hypotheses were preregistered on the Open Science Framework (OSF; https://osf.io/n86q9/). Each replication was additionally preregistered before analysis. Deviations from the preregistration are listed in Table S9. Deviations from the individual preregistrations are documented in the corresponding deviation protocols on the OSF. Most preregistration deviations concerned smaller final analysis samples than originally expected because of missing imaging data or covariates, power analyses that were added or corrected, and one corrected peak coordinate (Table S8). This report includes all replications completed by November 2026.

### Selection of original findings

Candidate studies were identified through a search of PubMed, Web of Science and PsycInfo combining terms for depression, gray matter, voxel-based morphometry and MRI, restricted to English and German publications. Records were merged, randomly ordered and screened consecutively against predefined eligibility criteria. Eligible studies were peer-reviewed primary research that related a depression-related variable, such as diagnosis, symptom severity, course of illness, or risk and protective factors, to gray matter structure. Studies had to use 3T T1-weighted MRI, voxel-based morphometry with approximately isotropic voxels of 1.5 mm or smaller, and standard univariate statistics. In addition, it had to be possible to reconstruct the original sample and predictor within the available cohort data with at least 90% of the original sample size. After removal of 1,168 duplicates and 58 corrupted entries, 5,017 records were screened by title and abstract and 790 full texts were assessed for eligibility. This identified 107 eligible studies (PRISMA flow diagram in Fig. S5), of which 60 were randomly selected and offered to the replication teams. Teams chose freely among these 60 and verified their eligibility again before planning the replication.

### Key finding

For each study, one key finding was defined from one model. In most replications, it was a single statistical contrast. For 10 findings, it involved several groups or tests, for example one group differing from two others, an interaction or a mediation (Supplementary Note 4). It could comprise several clusters, for example when these were located within one anatomical region. The choice considered cluster size, effect size and the emphasis given to the finding in the original publication.

### Replication procedure

Following a standardized operating procedure, each replication was conducted by a doctoral researcher, or by a thesis student supervised by a doctoral researcher. Feasibility was assessed qualitatively, based on the time needed per replication and the problems encountered. Replications aimed to be as direct as possible. The replication sample was a convenience sample of the maximum available size, selected to resemble the original sample on characteristics relevant to the research question, such as diagnostic group, comorbidity, and age and sex distribution. Samples could be pooled across cohorts. The original predictor instrument and operationalization were used where available, and otherwise the most similar available instrument. Statistical model, contrast and covariates followed the original analysis as closely as possible.

Before preregistration, replication teams only inspected data availability, dropouts and descriptive sample characteristics. Preregistrations used a structural MRI template adapted from Beyer et al.[20] and specified the hypothesis, key finding, sample, variables, regions of interest, statistical model and success criteria. The draft preregistration was sent to the original authors (first-, senior-, and/or corresponding author), who were asked to rate the similarity of the planned replication, to forecast its success and to share the thresholded statistical maps from their original findings. If no author responded within three weeks, the team proceeded with conducting the replication without their input. After preregistration and before analysis, teams rated the similarity to the original study and forecast replication success. In addition to the preregistered tests of the key finding, teams conducted exploratory whole-brain analyses, which are reported in the individual results on the OSF.

### Cohort phenotyping and MRI data

Replications used data from five cohorts: the Marburg-Münster Affective Disorders Cohort Study (MACS),[21,22] the Münster Neuroimaging Cohort (MNC),[23,24] the BiDirect study,[25], the Transdiagnostic Investigation of Emotional Processing in Depression and Anxiety (TIP) cohort, and the Prevention and Intervention Neuroimaging Cohort (PINC). The inclusion of datasets across replications is summarized in Table S1. Participants of the original studies were not part of the replication samples.

Together, the cohorts include patients with a primary lifetime diagnosis of unipolar depression, bipolar, psychotic and anxiety disorders, as well as healthy controls with and without risk factors. Diagnoses were assessed with structured clinical interviews (SCID-I for DSM-IV-TR or MINI). Across cohorts, phenotyping comprises about 100 instruments covering psychopathology and clinical course, personality, environmental risk and protective factors (for example, childhood maltreatment, life events and social support), sleep and lifestyle, neuropsychological tests and, in part, biomarkers (genetic, epigenetic, inflammatory and endocrine). Besides T1-weighted images, the cohorts include diffusion and functional MRI, and several include longitudinal follow-ups.

T1-weighted images were acquired on 3T scanners (MACS: Siemens Tim Trio in Marburg and Siemens Prisma in Münster; MNC: Philips Gyroscan Intera; BiDirect: Philips Intera with Achieva update; Table S6). All images were preprocessed with the CAT12 toolbox[26] with default parameters. Images were bias-corrected, segmented and normalized to MNI space using geodesic shooting, and modulated gray matter segments were smoothed with an 8 mm full-width at half-maximum Gaussian kernel. Image quality was checked by visual inspection and the CAT12 homogeneity check. For feasibility, all replications used these preprocessed data rather than reproducing each original pipeline. Differences between scanners and sites were accounted for by dummy-coded scanner covariates added to the original covariates (covariates per replication in Table S2). Second-level analyses used an absolute threshold mask of 0.1, as in the original studies or as recommended for CAT12 where the original setting was not reported. In one replication (Yin et al., 2021), a threshold of 0.2 was used to mirror the original methods. All cohort studies were conducted in accordance with the Declaration of Helsinki and approved by the local ethics committees of the University of Münster (MACS: AZ 2014-422-b-S; MNC: AZ 2007-307-f-S; BiDirect: AZ 2009-391-f-S; TIP: 2017-579-f-S; PINC: 2016-173-f-S and 2020-205-f-S) and the Medical Faculty of the University of Marburg (MACS: 07/14), and all participants gave written informed consent.

### Success criteria

Replication success was evaluated for the key finding with spatial criteria from our replication framework[17]. For the anatomical criterion, the replication team defined a bilateral region of interest from atlas labels matching the original clusters (in most replications from the Automated Anatomical Labeling atlas, AAL or AAL3), which could combine several labels when the key finding comprised several clusters. The sphere criteria used spheres of 10 mm and 15 mm radius centered on the original peak voxel, and the peak-voxel criterion tested the original peak coordinate. Anatomical and sphere criteria were evaluated at FWE-corrected p < .05 (voxel-level small-volume correction within the region) and at uncorrected p < .001. The peak-voxel criterion was evaluated at uncorrected p < .05. Effects counted only if they were in the direction of the original finding. For findings involving several groups or tests, success was evaluated as defined in the respective preregistration, for example as two directed pairwise contrasts that both had to be significant, or as a significant interaction with the original pattern in follow-up tests (Supplementary Note 4). The FWE-corrected anatomical criterion was defined as the primary criterion after preregistration (Table S9). Finally, after the analysis, replication teams rated in a single rating whether the finding had replicated, as a binary judgment and as a probability from 0% to 100%. These ratings served as an additional informal criterion. They were made after the analysis and were therefore not blind to the formal results.

### Predictors of replicability

Predictors were defined in the preregistration. For the original studies, they comprised sample size, open science practices and the original authors’ forecasts. Open science practices were rated as a sum score from 0 to 6 across preregistration of hypotheses, preregistration of the analysis plan, open data, open code, within-study replication and availability of unthresholded statistical maps. The preregistered item on non-selective reporting was dropped because it could not be rated reliably from the publications (Table S9). Replication teams forecast replication success after preregistration and before analysis, as a binary judgment and as a probability from 0% to 100%, both under ideal conditions and given the replication analysis plan. Original authors were asked for a binary forecast and a probability of success, both under ideal conditions and given the replication analysis plan, in an online questionnaire sent with the draft preregistration. Original authors and replication teams also rated the similarity between the original and the replication study on nine aspects (characteristics of the participant population; predictor instrument and operationalization; MRI acquisition and preprocessing, analysis software and definition of regions of interest; type of statistical model, covariates and correction for multiple testing), from 1 (not at all) to 5 (exact), adapted from the Replication Recipe[29], and the mean score was used. For the replications, predictors comprised sample size and statistical power. Effect sizes of the original and replication findings were computed as partial r from the peak-voxel t statistics and degrees of freedom, with degrees of freedom reconstructed from the reported sample size and model where they were not reported. Power was computed in G*Power [33] as the power of each replication sample to detect the original effect size at one-sided α = .05 at the peak voxel, complemented by a sensitivity analysis giving the smallest effect detectable with 80% power. Exploratory predictors were the original effect size, the 5-year impact factor of the publishing journal in the year of publication (Clarivate Journal Citation Reports) and the field-weighted citation impact of the original publication (Scopus). Post hoc, we added the volume of the anatomical region of interest as an exploratory correlate of the two anatomical criteria.

### Statistical analysis

Replication success rates are reported with 95% Wilson confidence intervals.[27] The preregistered hypothesis that fewer than 40% of findings would replicate was tested with one-sided exact binomial tests. Agreement between criteria was quantified with Cohen’s κ as an indicator of convergent validity. Associations of predictors with binary success were analyzed descriptively and quantified as rank-biserial correlations, with permutation p values (20,000 permutations) because asymptotic Mann–Whitney p values are inaccurate with many ties. As an aggregate outcome across criteria, the number of criteria met (0–7) was related to each predictor with Spearman’s ρ and permutation p values. Forecast accuracy was summarized with the Brier score. Associations with the team-rated probability of success (Supplementary Information) were tested with one-sided Spearman correlations, with 95% confidence intervals based on Fisher’s z-transformation and the Bonett–Wright standard error.[28] Non-parametric tests were used because sample sizes were skewed, as specified in the preregistration. Directed hypotheses were tested one-sided and exploratory predictors two-sided, as preregistered. For each outcome (the primary criterion, each secondary criterion and the number of criteria met), p values were corrected across the 10 predictors with the Benjamini–Hochberg false discovery rate procedure (p-FDR). Given the small number of replications and the exploratory character of these analyses, we report both uncorrected p and p-FDR. Analyses were conducted in Python 3 with SciPy.

## Data Availability

Preregistrations and results of all individual replications are available on the Open Science Framework (OSF; https://osf.io/n86q9/; see Supplementary Table 1). Study-level data, analysis code and SPM scripts for each individual replication are also available via the OSF repository. Individual-level cohort data cannot be shared publicly due to data protection regulations and participant consent restrictions but are available from the respective cohort principal investigators upon reasonable request.

https://osf.io/n86q9/overview

## Data and code availability

Preregistrations and results of all individual replications are available on the OSF (Table S1). Study-level data, analysis code and the SPM scripts of each individual replication also available at the OSF repository. Individual-level cohort data cannot be shared publicly because of data protection regulations and participant consent, but are available from the cohort principal investigators upon reasonable request.

## Acknowledgements

The ReFiNe-MDD study was supported by the Innovative Medizinische Forschung (IMF) programme of the Medical Faculty, University of Münster (GO122301). The MACS and MNC studies were funded by the German Research Foundation (DFG, grant FOR2107 DA1151/5-1 and DA1151/5-2 to UD; SFB-TRR58, Projects C09 and Z02 to UD), the Interdisciplinary Center for Clinical Research (IZKF) of the Medical Faculty of Münster (grant Dan3/012/17 to UD), Innovative Medical Research (IMF) Münster (RE221707 to JR), and the Deanery of the Medical Faculty of the University of Münster. SM was funded by the DFG (Project-IDs 521379614, CRC/TRR 393; 574519660, CRC/TRR 460; ME62262-1), the Else Kröner-Fresenius-Stiftung (2023_EKEA.153), the Innovative Medical Research programme (IMF; ME122205, ME122405) and the Interdisciplinary Center for Clinical Research (IZKF, Mein3/024/27) of the Medical Faculty, University of Münster. TH was supported by the German Research Foundation (DFG grants HA7070/2-2, HA7070/3, HA7070/4). The BiDirect study is funded by the German Federal Ministry of Education and Research (grant nos. 01ER0816, 01ER1506, and 01ER1205). JR was supported in part by the LOEWE program of the Hessian Ministry of Science and Arts (Grant Number: LOEWE1/16/519/03/09.001(0009)/98) and by the DFG (565437584 and 571864092). This work was funded in part by the consortia grants to Tilo Kircher from the German Research Foundation (DFG) FOR 2107, SFB/TRR 393 (“Trajectories of Affective Disorders”, project grant no 521379614, plus DFG KI 588/23-1), Germany’s Excellence Strategy (EXC 3066/1 “The Adaptive Mind”, Project No. 533717223), the DYNAMIC center, funded by the LOEWE program of the Hessian Ministry of Science and Arts (grant number: LOEWE1/16/519/03/09.001(0009)/98) and the Wellcome Trust funded DIALOG consortium (Understanding Disorganisation: A Language-Focused Global Initiative in Psychosis; Grant Number 314138/Z/24/Z).

## Author contributions

Conceptualization: J.G., L.A. Methodology: J.G., L.A. Project administration: J.G., L.A. Investigation (individual replications: planning, preregistration, analysis and documentation): D.B., L.B., C.B., M.B., L.Br., C.F., J.G.e., A.G., R.H., I.H.M., E.K., A.Ka., M.K., E.Ko., A.K., B.L., A.M., M.O., A.R., M.S., T.S., V.S., P.v.S., T.V., J.W.G., D.W., N.Z.F., supervised by J.G. and L.A. Data curation (cohort data, preprocessing and quality control): J.B., K.D., K.F., D.G., M.G., T.H., V.H., A.H., H.J., H.M., S.M., S.P., E.R., S.R., J.R., F.S., L.T., S.W., N.R.W. Resources (cohort data): E.J.L., R.R., K.B., T.K., U.D. Formal analysis and visualization: J.G., L.A. Writing – original draft: J.G. Writing – review and editing: all authors. Supervision: U.D., N.O. Funding acquisition: J.G., U.D., T.K., R.R., K.B. E.J.L.

## References

1. Szucs, D. & Ioannidis, J. P. A. Sample size evolution in neuroimaging research: an evaluation of highly-cited studies (1990–2012) and of latest practices (2017–2018) in high-impact journals. Neuro Image 221, 117164 (2020).

2. Open Science Collaboration. Estimating the reproducibility of psychological science. Science 349, aac4716 (2015).

3. Tyner, A. H. et al. Investigating the replicability of the social and behavioural sciences. Nature 652, 143–150 (2026).

4. The Brazilian Reproducibility Initiative et al. Estimating the replicability of Brazilian biomedical science. Preprint at bioRxiv 10.1101/2025.04.02.645026 (2026).

5. Poldrack, R. A. et al. Scanning the horizon: towards transparent and reproducible neuroimaging research. Nat. Rev. Neurosci. 18, 115–126 (2017).

6. Botvinik-Nezer, R. et al. Variability in the analysis of a single neuroimaging dataset by many teams. Nature 582, 84–88 (2020).

7. Button, K. S. et al. Power failure: why small sample size undermines the reliability of neuroscience. Nat. Rev. Neurosci. 14, 365–376 (2013).

8. Ioannidis, J. P. A. Why most published research findings are false. PLoS Med. 2, e124 (2005).

9. Marek, S. et al. Reproducible brain-wide association studies require thousands of individuals. Nature 603, 654–660 (2022).

10. Cao, T. et al. The cross-site reproducibility of MR I morphometric phenotypes in psychiatric disorders. Nat. Neurosci. 29, 2273–2282 (2026).

11. Winter, N. R. et al. Quantifying deviations of brain structure and function in major depressive disorder across neuroimaging modalities. JAMA Psychiatry 79, 879–888 (2022).

12. Dannlowski, U. et al. Replicability and generalizability of gray matter reductions in major depression: a voxel-based investigation of 4021 individuals. Preprint at SSRN 10.2139/ssrn.4854882 (2024).

13. Goltermann, J. et al. Gray matter correlates of childhood maltreatment lack replicability in a multi-cohort brain-wide association study. Nat. Commun. 16 (2025). 10.1038/s41467-025-62374-w

14. Harris, M. A. et al. Structural neuroimaging measures and lifetime depression across levels of phenotyping in UK Biobank. Transl. Psychiatry 12 (2022). 10.1038/s41398-022-01926-w

15. Gray, J. P., Müller, V. I., Eickhoff, S. B. & Fox, P. T. Multimodal abnormalities of brain structure and function in major depressive disorder: a meta-analysis of neuroimaging studies. Am. J. Psychiatry 177, 422–434 (2020).

16. Boekel, W. et al. A purely confirmatory replication study of structural brain-behavior correlations. Cortex 66, 115–133 (2015).

17. Altegoer, L. et al. Toward a replicable neuroimaging science: a framework for conducting MR I replication research. Preprint at PsyArXiv (2026).

18. Zhou, X. et al. Choice of voxel-based morphometry processing pipeline drives variability in the location of neuroanatomical brain markers. Commun. Biol. 5, 913 (2022).

19. Altman, D. G. & Bland, J. M. Absence of evidence is not evidence of absence. BMJ 311, 485 (1995).

20. Beyer, F. et al. A fMR I pre-registration template. PsychArchives (2021).

21. Kircher, T. et al. Neurobiology of the major psychoses: a translational perspective on brain structure and function — the FOR2107 consortium. Eur. Arch. Psychiatry Clin. Neurosci. 269, 949–962 (2019).

22. Vogelbacher, C. et al. The Marburg-Münster Affective Disorders Cohort Study (MACS): a quality assurance protocol for MR neuroimaging data. Neuro Image 172, 450–460 (2018).

23. Dannlowski, U. et al. Disadvantage of social sensitivity: interaction of oxytocin receptor genotype and child maltreatment on brain structure. Biol. Psychiatry 80, 398–405 (2016).

24. Opel, N. et al. Mediation of the influence of childhood maltreatment on depression relapse by cortical structure: a 2-year longitudinal observational study. Lancet Psychiatry 6, 318–326 (2019).

25. Teismann, H. et al. Establishing the bidirectional relationship between depression and subclinical arteriosclerosis — rationale, design, and characteristics of the BiDirect Study. BMC Psychiatry 14, 174 (2014).

26. Gaser, C. et al. CAT: a computational anatomy toolbox for the analysis of structural MR I data. GigaScience 13, giae049 (2024).

27. Brown, L. D., Cai, T. T. & DasGupta, A. Interval estimation for a binomial proportion. Stat. Sci. 16, 101–133 (2001).

28. Bonett, D. G. & Wright, T. A. Sample size requirements for estimating Pearson, Kendall and Spearman correlations. Psychometrika 65, 23–28 (2000).

29. Brandt, M. J. et al. The Replication Recipe: what makes for a convincing replication? J. Exp. Soc. Psychol. 50, 217–224 (2014).

30. Oltedal, L. et al. Volume of the human hippocampus and clinical response following electroconvulsive therapy. Biol. Psychiatry 84, 574–581 (2018).

31. van de Mortel, L. A. et al. Multimodal multi-center analysis of electroconvulsive therapy effects in depression: brainwide gray matter increase without functional changes. Brain Stimul. 15, 1065–1072 (2022).

32. Opel, N. et al. Brain structural abnormalities in obesity: relation to age, genetic risk, and common psychiatric disorders. Evidence through univariate and multivariate mega-analysis including 6420 participants from the EN IGMA MDD working group. Mol. Psychiatry 26, 4839–4852 (2021).

33. Faul, F., Erdfelder, E., Buchner, A. & Lang, A.-G. Statistical power analyses using G*Power 3.1: tests for correlation and regression analyses. Behav. Res. Methods 41, 1149–1160 (2009).

