## Supplementary information for "The replicability of depression-related gray matter findings: a series of preregistered direct replications"

**Supplementary Notes**

- Supplementary Note 1: Expected success rates under the observed power
- Supplementary Note 2: Individual replication figures
- Supplementary Note 3: Team ratings of replication success (not blind, descriptive only)
- Supplementary Note 4: Notes on individual replications

**Supplementary Tables**

- Table S1: Overview of the 29 replications: samples, outcomes per criterion, team ratings (cohorts, sample sizes, criteria met); Table S2: Replication design (predictor, model, covariates)
- Table S3: Success rates and one-sided binomial tests per criterion
- Table S4: Team ratings and their agreement with the formal criteria ($\kappa$)
- Table S5: Predictors: associations with the primary criterion, each secondary criterion and the number of criteria met
- Table S6: Cohorts and scanners
- Table S7: Effect sizes (original and replication), power and sensitivity per replication
- Table S8: Deviations from the preregistration per replication
- Table S9: Deviations from the study-level preregistration
- Table S10: Key finding and replication success required for findings with multiple tests (as preregistered)

**Supplementary Figures**

- Figure S1: Further predictors by primary criterion
- Figure S2: Power of a single test at the original peak
- Figure S3: Associations of further predictors with each success criterion
- Figure S4: Open science practices per item
- Figure S5: PRISMA flow diagram of the literature search and study selection
- Figures S6–S34: Individual replications, one figure per replication (main result of each replication)

### Supplementary Notes

#### Supplementary Note 1: Expected success rates under the observed power

Assuming the original effect sizes, all 26 replications with available effect sizes had a power close to 1 at one-sided $\alpha = .05$ (minimum .996). For half the original effect sizes, median power was .99 (range .67–1.00), and 22 of 26 replications had a power of at least .80. If the original effects were true, nearly all replications would therefore have been expected to succeed.

#### Supplementary Note 2: Individual replication figures

Each replication is shown in one figure (Figures S6–S34). Each figure shows the main result of the replication. Further and post-hoc contrasts are reported in the Supplementary Tables. Each figure has four parts: (a) glass-brain projections of the spatial criteria and the replication effects, (b) the unthresholded replication effect map on axial and coronal slices through the spatial criteria, (c) the largest replication effect within each spatial criterion against its thresholds, and (d) a short summary of the replication design. Figures were generated from the teams' unthresholded statistical maps and region-of-interest masks with one script, so that all replications are shown in the same way. FWE thresholds were taken from the SPM small-volume correction of each team.

#### Supplementary Note 3: Team ratings of replication success

Replication teams rated replication success after analysis as a binary judgment and as a percentage. These ratings were not blind to the formal criteria and were largely based on them, so they are reported descriptively only (Table S4).

#### Supplementary Note 4: Notes on individual replications

**Findings involving several groups or tests.** For 10 findings, the key finding involved more than one test: one group differing from two others, an interaction with a specific pattern, an effect in one subgroup, or a mediation. The preregistrations defined differently which criteria a successful replication had to meet. Replication success was evaluated as defined in each preregistration (Table S10). The individual replication figures show the tests on which the rating was based.

*Note.* As for all findings, effects counted only in the direction of the original finding. Where several tests were required, a criterion was met only if all of them met it. BD, bipolar disorder; FHR, familial high risk; GMV, gray matter volume; HC, healthy controls; MDD, major depressive disorder; MPD, major psychiatric disorders; SAD, social anxiety disorder.

**Sartorius et al. (2016).** The preregistered model included age, sex and total intracranial volume (TIV) as covariates, as in the original study. Because the CAT12 manual recommends including only covariates that vary between time points in longitudinal models, the replication team used a model with age as the only covariate. Following this recommendation, this model is reported as the primary result. In the preregistered model with age, sex and TIV, the same clusters were found, and the effect within the anatomical region of interest was significant after FWE correction (peak 26, −3, −20; $t = 5.01$, $p\text{-FWE} = .010$). The primary criterion would therefore have been met in the preregistered model.

### Supplementary Tables

#### Table S1. Overview of the 29 replications: samples, replication outcomes per criterion and team ratings

| Fig. | Original study | Cohorts | N original | N replication | % of original N | Anatomical ROI, FWE (primary) | Anatomical ROI, uncorrected | Peak voxel | 10-mm sphere, FWE | 10-mm sphere, uncorrected | 15-mm sphere, FWE | 15-mm sphere, uncorrected | Team rating: replicated | Team rating: % | OSF component |
| --- | --- | --- | --- | --- | --- | --- | --- | --- | --- | --- | --- | --- | --- | --- | --- |
| S6 | Blank et al. 2022 | MACS, MNC, BiDirect | 103 | 156 | 151 | yes | yes | no | yes | yes | yes | yes | yes | 95 | osf.io/j2m8x |
| S7 | Cai et al. 2015 | MACS, MNC, BiDirect | 69 | 683 | 990 | no | no | no | no | no | no | no | no | 0 | osf.io/d6c7s |
| S8 | Fujino et al. 2015 | MACS (PINC subgroup) | 10 | 74 | 740 | no | yes | no | no | no | no | no | no | 20 | osf.io/524c9 |
| S9 | Gerritsen et al. 2012 | MACS, MNC, BiDirect | 293 | 1,050 | 358 | no | no | no | no | no | no | no | no | 0 | osf.io/ugjwn |
| S10 | Goerlich-Dobre et al. 2014 | MACS, MNC | 39 | 46 | 118 | no | no | no | no | no | no | no | no | 0 | osf.io/dbnzm |
| S11 | Goerlich-Dobre et al. 2015 | MACS, MNC | 125 | 595 | 476 | no | no | yes | no | no | no | no | no | 0 | osf.io/qz7fh |
| S12 | Hayakawa et al. 2013 | MACS, MNC | 42 | 412 | 981 | no | no | no | yes | no | no | no | no | 5 | osf.io/m6ekz |
| S13 | Ide et al. 2015 | MACS, MNC, BiDirect | 80 | 152 | 190 | no | no | no | no | no | no | no | no | 0 | osf.io/nb3ha |
| S14 | Jia et al. 2022 | MACS | 287 | 300 | 105 | no | yes | no | no | no | no | no | no | 10 | osf.io/9n45r |

| Fig. | Original study | Cohorts | N original | N replication | % of original N | Anatomical ROI, FWE (primary) | Anatomical ROI, uncorrected | Peak voxel | 10-mm sphere, FWE | 10-mm sphere, uncorrected | 15-mm sphere, FWE | 15-mm sphere, uncorrected | Team rating: replicated | Team rating: % | OSF component |
|---|---|---|---|---|---|---|---|---|---|---|---|---|---|---|---|
| S15 | Kong et al. 2013 | MACS, MNC, BiDirect | 62 | 2,490 | 4,016 | no | no | no | no | no | no | no | no | 0 | osf.io/3jhxb |
| S16 | Kühn et al. 2012 | MNC | 36 | 235 | 653 | no | yes | yes | yes | yes | no | yes | yes | 85 | osf.io/zyad7 |
| S17 | Lee et al. 2022 | MACS | 105 | 282 | 269 | no | no | no | no | no | no | no | no | 0 | osf.io/kyzbg |
| S18 | Lu et al. 2019 | MACS, MNC, BiDirect | 78 | 1,211 | 1,553 | yes | yes | no | no | no | no | no | yes | 50 | osf.io/tv276 |
| S19 | Ma & Zhang 2022 | MNC, BiDirect | 114 | 481 | 422 | no | yes | no | no | no | no | no | no | 0 | osf.io/c4n7h |
| S20 | Mutschler et al. 2019 | MACS, MNC, BiDirect | 52 | 2,608 | 5,015 | no | yes | no | no | no | no | no | no | 0 | osf.io/vcm8t |
| S21 | Opel et al. 2015 | MACS, BiDirect | 279 | 1,402 | 503 | yes | yes | no | no | no | no | no | yes | 60 | osf.io/v8ust |
| S22 | Redlich et al. 2015 | MACS | 306 | 1,042 | 341 | no | no | no | no | no | no | no | no | 5 | osf.io/g5xaq |
| S23 | Romanczuk-Seiferth et al. 2014 | MACS | 126 | 399 | 317 | no | no | no | no | no | no | no | no | 0 | osf.io/ft8yc |
| S24 | Sartorius et al. 2016 | PINC, MNC | 18 | 34 | 189 | no | yes | yes | no | yes | no | yes | yes | 70 | osf.io/bkn4s |
| S25 | Straub et al. 2019 | MACS, MNC | 103 | 803 | 780 | no | no | no | no | no | no | no | no | 0 | osf.io/gwerh |
| S26 | Vai et al. 2020 | MACS | 222 | 528 | 238 | no | no | no | no | no | no | no | no | 5 | osf.io/86xu7 |
| S27 | Webb et al. 2014 | MACS, MNC | 54 | 1,768 | 3,274 | no | no | no | no | no | no | no | no | 0 | osf.io/j6hdk |

| Fig. | Original study | Cohorts | N original | N replication | % of original N | Anatomical ROI, FWE (primary) | Anatomical ROI, uncorrected | Peak voxel | 10-mm sphere, FWE | 10-mm sphere, uncorrected | 15-mm sphere, FWE | 15-mm sphere, uncorrected | Team rating: replicated | Team rating: % | OSF component |
|---|---|---|---|---|---|---|---|---|---|---|---|---|---|---|---|
| S28 | Wu et al. 2021 | MACS, MNC | 52 | 527 | 1,013 | no | no | no | no | no | no | no | no | 0 | osf.io/f94ha |
| S29 | Yang et al. 2015 | MACS | 253 | 301 | 119 | no | no | no | no | no | no | no | no | 0 | osf.io/as7wj |
| S30 | Yin et al. 2021 | BiDirect, MNC | 370 | 442 | 119 | no | no | no | no | no | no | no | no | 20 | osf.io/kqfx5 |
| S31 | Zhao et al. 2017 | MACS, TIP | 102 | 1,247 | 1,223 | no | yes | no | no | no | no | no | no | 10 | osf.io/vxfre |
| S32 | R. Zhou et al. 2021 | MACS, MNC | 109 | 216 | 198 | no | no | no | no | no | no | no | no | 0 | osf.io/24zsr |
| S33 | E. Zhou et al. 2024 | MACS, MNC, BiDirect | 224 | 1,623 | 725 | yes | yes | no | yes | yes | yes | yes | yes | 32 | osf.io/q3bgn |
| S34 | Zou et al. 2022 | MACS, MNC | 251 | 336 | 134 | no | no | no | no | no | no | no | no | 0 | osf.io/583nu |

*Note.* Replication outcome per criterion (yes, criterion met; no, not met), as rated in the double-check table (update of 17 Dec 2026) and checked against the ROI results of all models. FWE, family-wise error corrected $p < .05$ within the region (small-volume correction); uncorrected, $p < .001$; peak voxel, $p < .05$ at the original peak coordinate. The original-cluster criterion could be tested for three replications only (S26, S31, S32) and was not met in any of them. Team rating: binary and percentage rating of replication success by the replication team, not blind to the formal criteria. % of original N, replication sample size as a percentage of the original sample size. Key findings are given in the titles of Figures S6–S34; design details in Table S2; effect sizes and power in Table S7. Anat, anatomical region of interest; FWE, family-wise error corrected (small-volume correction); unc, uncorrected ($p < .001$; peak voxel $p < .05$); MACS, Marburg-Münster Affective Disorders Cohort Study; MNC, Münster Neuroimaging Cohort.

Table S2. Replication design

| Fig. | Original study | Predictor (instrument) | Model and tested contrast | Covariates |
| --- | --- | --- | --- | --- |
| S6 | Blank et al. 2022 | Age at onset of depression, early (≤ 19 years) vs. adult onset (SCID-I/MINI) | ANCOVA in MDD; early > adult onset | Age, sex, TIV, scanner site |
| S7 | Cai et al. 2015 | Diagnosis: MDD, bipolar disorder, HC (SCID) | ANOVA, main effect of diagnosis; post hoc HC > BD and MDD > BD | Age, sex, TIV, scanner site |
| S8 | Fujino et al. 2015 | Response to CBT: relative change in BDI-I from pre to post treatment (original: BDI-II) | Multiple regression; positive association | Age, sex, TIV |
| S9 | Gerritsen et al. 2012 | BDNF Val66Met genotype × childhood adversity (CTQ; original: another self-report questionnaire), in HC | Full factorial ANCOVA; Met carriers with CA < Val homozygotes with CA | Age, sex, PROMIS T-score, scanner site, TIV |
| S10 | Goerlich-Dobre et al. 2014 | Alexithymia group, high vs. low (TAS-20) | Group comparison; high > low alexithymia | Age, sex, TIV |
| S11 | Goerlich-Dobre et al. 2015 | Cognitive alexithymia (TAS-20; original: BVAQ); perceived stress (PSS) as additional predictor | Multiple regression; negative association | Age, sex, TIV |
| S12 | Hayakawa et al. 2013 | Depressive symptoms (BDI-I; original: CES-D) | Multiple regression, separately for women and men; negative association | Age, TIV, MWT-B, scanner |
| S13 | Ide et al. 2015 | BDNF Val66Met genotype × diagnosis (SCID-IV) | ANCOVA, genotype × diagnosis interaction (F); post hoc t-tests | Age, sex, years of education, TIV, scanner site |
| S14 | Jia et al. 2022 | Group: major psychiatric disorders, familial high risk, HC | ANCOVA, main effect of group (F); post hoc MPD < FHR and MPD < HC | Age, sex, years of education, TIV; scanner dummies (added after preregistration) |

| Fig. | Original study | Predictor (instrument) | Model and tested contrast | Covariates |
| --- | --- | --- | --- | --- |
| S15 | Kong et al. 2013 | Diagnosis (medication-naive MDD vs. HC) × sex | Full factorial ANCOVA, diagnosis × sex interaction (F); post hoc t-tests (male HC > male MDD) | Age, TIV, scanner site |
| S16 | Kühn et al. 2012 | Rumination (RSQ rumination subscale; original: Ruminative Responses Scale), in HC | Multiple regression; negative association | Age, sex, BDI, TIV |
| S17 | Lee et al. 2022 | Trauma exposure vs. none (THQ; original: North Korean refugees vs. South Korean residents) | Two-sample t-test; trauma-exposed > HC | Age, sex, TIV; scanner dummies (added after preregistration) |
| S18 | Lu et al. 2019 | Childhood trauma exposure (CTQ cut-offs) × diagnosis | 2 × 2 factorial GLM; main effect of trauma, negative | Age, sex, scanner, TIV |
| S19 | Ma & Zhang 2022 | Sleep quality (PSQI), in MDD | ROI regression (partial correlation); negative association | Age, sex, years of education, TIV |
| S20 | Mutschler et al. 2019 | Diagnosis: unmedicated MDD vs. HC (SCID-I) | GLM; MDD < HC | Age, sex, years of education, TIV, scanner dummies |
| S21 | Opel et al. 2015 | Body-mass index | Multiple regression; negative association | Age, sex, scanner site, cohort, TIV |
| S22 | Redlich et al. 2015 | Separation anxiety (RSQ), in HC | Multiple regression; positive association | Age, sex, years of education, BDI, HAMA, STAI-T |
| S23 | Romanczuk-Seiferth et al. 2014 | Healthy first-degree relatives of patients with MDD vs. HC | ANCOVA; relatives > HC | Age, sex, scanner site, MWT-B, TIV (added after preregistration) |
| S24 | Sartorius et al. 2016 | Time, before vs. after electroconvulsive therapy | Within-subject comparison; increase after ECT | Age (sex and TIV omitted after preregistration; Supplementary Note 4) |
| S25 | Straub et al. 2019 | Diagnosis: MDD vs. HC, aged 18–27 years | Two-sample t-test; MDD < HC | Age, sex, scanner site, TIV |

| Fig. | Original study | Predictor (instrument) | Model and tested contrast | Covariates |
| --- | --- | --- | --- | --- |
| S26 | Vai et al. 2020 | Diagnosis: MDD, bipolar disorder, HC (SCID-I) | ANCOVA; directed t-contrasts BD < MDD and BD < HC | Age, sex, TIV, medication load, number of episodes; scanner dummies (added after preregistration) |
| S27 | Webb et al. 2014 | Depressive symptoms (BDI), in HC | Multiple regression; negative association | Age, sex; scanner (3 dummy variables for MACS Marburg before and after the body-coil change, MACS Münster and MNC, as in S26; inferred from the model df) |
| S28 | Wu et al. 2021 | Perceived stress (PSS) × age group (adolescents vs. middle-aged adults) | GLM; age × PSS interaction | Sex, IQ, TIV |
| S29 | Yang et al. 2015 | Family socioeconomic status (mean parental years of education; original: composite of parental education and family income) | Multiple regression; negative association | Age, sex, TIV; scanner dummies (added after preregistration) |
| S30 | Yin et al. 2021 | Sleep quality (PSQI) and depressive symptoms; insular GMV as mediator | Regression of GMV on PSQI (one path of the mediation model); negative association | Age, sex, TIV, cohort |
| S31 | Zhao et al. 2017 | Diagnosis: MDD, social anxiety disorder, HC | ANCOVA; directed t-contrasts MDD < HC and SAD < HC | Age, sex, TIV, scanner site |
| S32 | R. Zhou et al. 2021 | Social functioning, high vs. low, in MDD (WHODAS; original: Sheehan Disability Scale) | Two-sample t-test; high > low social functioning | Not reported |

| Fig. | Original study | Predictor (instrument) | Model and tested contrast | Covariates |
| --- | --- | --- | --- | --- |
| S33 | E. Zhou et al. 2024 | Anxious vs. non-anxious MDD (HAMD-17 anxiety/somatization factor ≥ 7, as in the original) | Two-sample t-test; anxious > non-anxious MDD | Not specified in the preregistration (deviation; model df imply 5 covariates) |
| S34 | Zou et al. 2022 | Physical activity (IPAQ, MET-min/week), aged 18–35 | Multiple regression; positive association | Age, sex, TIV, scanner site |

*Note.* BD, bipolar disorder; BDI, Beck Depression Inventory; CA, childhood adversity; CBT, cognitive behavioral therapy; CES-D, Center for Epidemiologic Studies Depression Scale; CTQ, Childhood Trauma Questionnaire; ECT, electroconvulsive therapy; FHR, familial high risk; HAMA, Hamilton Anxiety Rating Scale; HC, healthy controls; MDD, major depressive disorder; MPD, major psychiatric disorders; MWT-B, Mehrfachwahl-Wortschatz-Intelligenztest; PROMIS, Patient-Reported Outcomes Measurement Information System; PSQI, Pittsburgh Sleep Quality Index; PSS, Perceived Stress Scale; RSQ, Response Styles Questionnaire (S16) or Relationship Scales Questionnaire (S22); SCID, Structured Clinical Interview for DSM; STAI-T, State-Trait Anxiety Inventory, trait; TAS-20, Toronto Alexithymia Scale; THQ, Trauma History Questionnaire; TIV, total intracranial volume.

#### Table S3. Success rates and one-sided binomial tests per criterion

| Criterion | Met | % | 95%-CI | One-sided p (< 40%) |
| --- | --- | --- | --- | --- |
| Anatomical ROI, FWE (primary) | 4/29 | 14% | [5–31%] | .002 |
| Anatomical ROI, uncorrected | 11/29 | 38% | [23–56%] | .490 |
| Peak voxel, uncorrected $p < .05$ | 3/29 | 10% | [4–26%] | < .001 |
| 10-mm sphere, FWE | 4/29 | 14% | [5–31%] | .002 |
| 10-mm sphere, uncorrected | 4/29 | 14% | [5–31%] | .002 |
| 15-mm sphere, FWE | 2/29 | 7% | [2–22%] | < .001 |
| 15-mm sphere, uncorrected | 4/29 | 14% | [5–31%] | .002 |
| Team rating (not a formal criterion) | 6/29 | 21% | [10–38%] | – |
| At least one formal criterion | 13/29 | 45% | [28–62%] | – |

*Note.* Percentages with 95% Wilson confidence intervals. One-sided exact binomial test of the preregistered hypothesis that fewer than 40% of findings replicate. $n = 29$ replications.

#### Table S4. Team ratings and their agreement with the formal criteria

| Criterion | Criterion met (n) | Team: replicated and criterion met | Team: replicated, criterion not met | Team: not replicated, criterion met | Cohen's $\kappa$ |
| --- | --- | --- | --- | --- | --- |
| Anatomical ROI, FWE (primary) | 4 | 4 | 2 | 0 | .76 |
| Anatomical ROI, uncorrected | 11 | 6 | 0 | 5 | .60 |
| Peak voxel | 3 | 2 | 4 | 1 | .36 |
| 10-mm sphere, FWE | 4 | 3 | 3 | 1 | .52 |
| 10-mm sphere, uncorrected | 4 | 4 | 2 | 0 | .76 |
| 15-mm sphere, FWE | 2 | 2 | 4 | 0 | .44 |
| 15-mm sphere, uncorrected | 4 | 4 | 2 | 0 | .76 |
| At least one formal criterion | 13 | 6 | 0 | 7 | .49 |

*Note.* Agreement between the binary team rating of replication success and each formal criterion across the 29 replications. Teams rated 6 of 29 replications as successful (21%; 95%-CI [10–38%]): the 4 replications meeting the primary criterion, Kühn et al. (2012) and Sartorius et al. (2016). Percentage ratings had a median of 0% (range 0–95%) and correlated with the number of formal criteria met (Spearman $\rho = .76$, $p < .001$). Teams were not blind to the formal criteria. Team ratings per replication are given in Table S1.

### Table S5. Predictors of replication success

| Predictor | n | Primary criterion: rank-biserial r | p | p-FDR | Number of criteria met: Spearman ρ | p | p-FDR |
| --- | --- | --- | --- | --- | --- | --- | --- |
| Original sample size | 29 | .25 | .448 | .73 | −.23 | .238 | .62 |
| Replication sample size | 29 | .38 | .253 | .73 | −.01 | .966 | 1.00 |
| Replication / original sample size | 29 | .16 | .647 | .84 | .16 | .414 | .77 |
| Original effect size (partial r) | 26 | −.34 | .316 | .73 | .18 | .365 | .77 |
| Power for the original effect | 26 | – | – | – | – | – | – |
| Power for half the original effect | 26 | .26 | .421 | .73 | .09 | .652 | .90 |
| Open science practices (0–6) | 29 | .17 | .338 | .73 | .01 | 1.00 | 1.00 |
| Journal 5-year impact factor | 28 | .48 | .140 | .67 | .29 | .127 | .47 |
| Field-weighted citation impact | 28 | .52 | .110 | .67 | .39 | .044 | .29 |
| Original authors' similarity rating | 11 | 1.00 | .154 | .67 | .10 | .762 | .90 |
| Original authors' forecast (binary) | 11 | .10 | 1.00 | 1.00 | .28 | .729 | .90 |
| Team similarity rating | 20 | .00 | 1.00 | 1.00 | −.13 | .591 | .90 |
| Team forecast, ideal conditions (%) | 20 | −.22 | .535 | .77 | .34 | .145 | .47 |
| Team forecast, given analysis plan (%) | 20 | .12 | .740 | .87 | .50 | .025 | .29 |

*Note.* Associations of study-level characteristics with the primary criterion (anatomical ROI, FWE; 4 of 29 met) and with the number of formal criteria met (0–7). Rank-biserial r from Mann–Whitney U tests (two-sided p; positive values indicate higher values in successful replications); Spearman ρ with permutation p (20,000 permutations). p-FDR, Benjamini–Hochberg correction across the 13 tested predictors within each column. Power for the original effect did not vary (all $\geq .996$) and was not tested (–). n, replications with available data. One-sided tests of the team forecasts are reported in the main text. Associations with each criterion are shown in Fig. 5 of the main text and Fig. S3.

### Table S6. Cohorts and scanners

| Cohort | Site | MRI scanner (3 T) | Head coil | N total | MDD | Bipolar disorder | Healthy controls | Used in replications (n) |
| --- | --- | --- | --- | --- | --- | --- | --- | --- |
| MACS | Marburg | Siemens Tim Trio | 12-channel | 2,924 (both sites) | 1,190 | 272 | 1,253 | 24 |
| MACS | Münster | Siemens Prisma | 20-channel | see above | | | | |
| MNC | Münster | Philips Gyroscan Intera (Achieva update) | n.a. | 1,302 | 349 | 79 | 874 | 21 |
| BiDirect | Münster | – | – | 1,981 | 960 | 40 | 981 | 11 |
| PINC | Münster | – | – | 256 (128 not overlapping with MACS) | – | | | 2 |
| TIP | – | – | – | 173 (130 not overlapping with MACS) | 49 | | 53 | 1 |

*Note.* Sample sizes of the available cohort data according to the sample description of the pilot (MACS also includes 222 patients with psychosis and 32 with anxiety disorders; TIP includes 71 patients with anxiety disorders). Scanner details from the structural MRI preregistration template. All images were preprocessed with CAT12 using the same pipeline. Used in replications, number of the 29 replications that included data from the cohort. MACS, Marburg-Münster Affective Disorders Cohort Study; MNC, Münster Neuroimaging Cohort; MDD, major depressive disorder; –, not available.

### Table S7. Effect sizes, power and sensitivity per replication

| Fig. | Original study | Original partial r (peak) | Replication partial r, anatomical ROI (largest) | Replication partial r at original peak | Replication partial r, 10-mm sphere (largest) | Replication partial r, 15-mm sphere (largest) | Replication partial r, whole brain (largest) | Power (original effect) | Power (half the original effect) | Partial r detectable with 80% power |
|---|---|---|---|---|---|---|---|---|---|---|
| S6 | Blank et al. 2022 | .34 | .39 | .12 | .29 | .29 | .47 | 1.00 | .67 | .20 |
| S7 | Cai et al. 2015 | .51 | .10 | −.09 | .03 | .08 | .13 | 1.00 | 1.00 | .10 |
| S8 | Fujino et al. 2015 | .94 | .41 | .02 | .14 | .31 | .44 | 1.00 | 1.00 | .29 |
| S9 | Gerritsen et al. 2012 | .19 | .06 | .06 | .05 | .08 | .10 | 1.00 | .93 | .08 |
| S10 | Goerlich-Dobre et al. 2014 | .63 | .34 | n.a. | .10 | .21 | .49 | 1.00 | .69 | .36 |
| S11 | Goerlich-Dobre et al. 2015 | .52 | .10 | .09 | .11 | .11 | .16 | 1.00 | 1.00 | .10 |
| S12 | Hayakawa et al. 2013 | .70 | .08 | .08 | .18 | .18 | .28 | 1.00 | 1.00 | .12 |
| S13 | Ide et al. 2015 | .50 | .24 | .01 | .13 | .20 | .33 | 1.00 | .93 | .20 |
| S14 | Jia et al. 2022 | .34 | .15 | −.10 | .01 | .07 | .24 | 1.00 | .90 | .14 |
| S15 | Kong et al. 2013 | .55 | .06 | .02 | .04 | .05 | .10 | 1.00 | 1.00 | .05 |
| S16 | Kühn et al. 2012 | .60 | .22 | .20 | .22 | .22 | .23 | 1.00 | 1.00 | .16 |
| S17 | Lee et al. 2022 | .34 | .07 | −.11 | .05 | .06 | .14 | 1.00 | .89 | .15 |
| S18 | Lu et al. 2019 | .47 | .14 | −.07 | .02 | .04 | .21 | 1.00 | 1.00 | .07 |
| S19 | Ma & Zhang 2022 | .21 | .14 | .02 | .08 | .09 | .20 | 1.00 | .73 | .11 |
| S20 | Mutschler et al. 2019 | n.a. | .06 | .02 | .04 | .05 | .08 | n.a. | n.a. | .05 |
| S21 | Opel et al. 2015 | .47 | .12 | −.01 | .05 | .05 | .20 | 1.00 | 1.00 | .07 |
| S22 | Redlich et al. 2015 | .21 | .03 | .00 | .02 | .02 | .10 | 1.00 | .96 | .08 |

| Fig. | Original study | Original partial r (peak) | Replication partial r, anatomical ROI (largest) | Replication partial r at original peak | Replication partial r, 10-mm sphere (largest) | Replication partial r, 15-mm sphere (largest) | Replication partial r, whole brain (largest) | Power (original effect) | Power (half the original effect) | Partial r detectable with 80% power |
|---|---|---|---|---|---|---|---|---|---|---|
| S23 | Romanczuk-Seiferth et al. 2014 | .49 | .06 | .05 | .10 | .10 | .21 | 1.00 | 1.00 | .12 |
| S24 | Sartorius et al. 2016 | .95 | .43 | .43 | .43 | .43 | .43 | 1.00 | .89 | .42 |
| S25 | Straub et al. 2019 | .25 | .11 | .03 | .06 | .09 | .19 | 1.00 | .97 | .09 |
| S26 | Vai et al. 2020 | n.a. | .14 | .06 | .14 | .14 | .17 | n.a. | n.a. | .11 |
| S27 | Webb et al. 2014 | .52 | .07 | −.01 | .04 | .06 | .09 | 1.00 | 1.00 | .06 |
| S28 | Wu et al. 2021 | .41 | .13 | .03 | .09 | .11 | .16 | 1.00 | 1.00 | .11 |
| S29 | Yang et al. 2015 | .28 | .16 | .07 | .13 | .15 | .21 | 1.00 | .78 | .14 |
| S30 | Yin et al. 2021 | n.a. | .16 | .03 | .10 | .17 | .22 | n.a. | n.a. | .12 |
| S31 | Zhao et al. 2017 | .92 | .12 | .05 | .06 | .07 | .12 | 1.00 | 1.00 | .07 |
| S32 | R. Zhou et al. 2021 | .50 | .16 | −.08 | .05 | .11 | .27 | 1.00 | .98 | .17 |
| S33 | E. Zhou et al. 2024 | .27 | .16 | .00 | .13 | .15 | .17 | 1.00 | 1.00 | .06 |
| S34 | Zou et al. 2022 | .33 | .17 | .02 | .05 | .05 | .19 | 1.00 | .92 | .14 |

*Note.* Partial r, aligned so that positive values indicate an effect in the original direction (F-contrasts: partial $\eta$). Original partial r from the reported peak statistic; n.a., not available. Replication anatomical ROI, largest effect within the anatomical region of interest for the tested contrast; replication at original peak, effect at the original peak coordinate (n.a. for S10, original peak outside the analysis mask). Replication 10-mm and 15-mm sphere, largest effect within the sphere around the original peak; the largest effect within a region is the same for the FWE-corrected and uncorrected criteria. Replication whole brain, largest effect anywhere in the brain for the tested contrast in the exploratory whole-brain analysis (uncorrected $p < .001$; for S13 Ide and S15 Kong unsigned, from the interaction F-test). Power, one-sided test at $\alpha = .05$ at the peak voxel for the original effect size and for half of it, given the replication sample size; detectable effect, partial r detectable with 80% power. For S26 (Vai) the anatomical value refers to the contrast BD < MDD; for S31 (Zhao) to the contrast MDD < HC. For S21 (Opel), the key finding was the association of BMI with gray matter volume across patients and controls (original $N = 279$), but the original paper reported statistics only for the two groups separately, so the original effect size is taken from the MDD sample ($n = 140$; $t(137) = 6.26$).

### Table S8. Deviations from the preregistration per replication

| Fig. | Original study | Deviations from the individual preregistration |
| --- | --- | --- |
| S6 | Blank et al. 2022 | Final sample 2,302 instead of 2,373 (MDD 156 instead of 158; missing T1 or TIV); power recomputed; exploratory early- vs. adult-onset comparison and whole-brain analysis added |
| S9 | Gerritsen et al. 2012 | Hypothesis corrected to Met carriers with CA < Val homozygotes with CA (preregistered: < all other groups); sample 1,639 instead of 1,642 |
| S10 | Goerlich-Dobre et al. 2014 | Smaller samples (46 instead of 70; 117 instead of 255) because MRI data were not accessible; title revised |
| S11 | Goerlich-Dobre et al. 2015 | Sample 595 instead of 648 (corrupted entries) |
| S14 | Jia et al. 2022 | Power recomputed with the effect size of the main effect ($f^2 = .104$) instead of a pairwise comparison; scanner dummies added as covariates (one additional model) |
| S16 | Kühn et al. 2012 | Hypotheses renumbered; power recomputed for $n = 235$; exploratory models added with Bonferroni-adjusted thresholds (success still rated with the preregistered thresholds) |
| S17 | Lee et al. 2022 | Power analysis added after preregistration (original partial $r = .34$ from $Z = 3.61$); scanner dummies added as covariates (one additional model) |
| S18 | Lu et al. 2019 | CTQ cut-offs corrected and sample recompiled; DLPFC ROI defined in two ways (middle frontal gyrus only and 14 frontal AAL labels) |
| S19 | Ma & Zhang 2022 | Sample 481 instead of 482 (missing education) |
| S21 | Opel et al. 2015 | Peak corrected to −3, 66, −9 (the preregistration listed the peak of another effect) |
| S22 | Redlich et al. 2015 | Sample 1,042 instead of 1,146 (missing T1 images) |
| S23 | Romanczuk-Seiferth et al. 2014 | Sample 399 instead of 430 (missing MRI paths); TIV added as covariate |
| S24 | Sartorius et al. 2016 | 15-mm sphere added (preregistered spheres: 10 and 20 mm); sex and TIV omitted as covariates, following the CAT12 recommendation for longitudinal models (preregistered model in Supplementary Note 4) |

| Fig. | Original study | Deviations from the individual preregistration |
| --- | --- | --- |
| S26 | Vai et al. 2020 | Scanner dummies added as covariates (two additional models); conclusions drawn from directed t-contrasts ($BD < MDD$, $BD < HC$) computed in SPM instead of separately computed post hoc t-tests |
| S28 | Wu et al. 2021 | Sample 527 instead of 528 (missing IQ); original effect size and power recomputed after a conversion error; corrected sphere figure; whole-brain threshold specified |
| S29 | Yang et al. 2015 | Power analysis added after preregistration ($f^2 = .085$ from $t = -4.60$); scanner dummies added as covariates (one additional model) |
| S30 | Yin et al. 2021 | Final sample 442 instead of 383; absolute threshold masking of 0.2 as in the original instead of the preregistered 0.1 |
| S33 | E. Zhou et al. 2024 | Covariates were not specified in the preregistration (no deviation protocol) |

### Table S9. Deviations from the overarching ReFiNe preregistration

| Preregistered | Implemented | Reason |
| --- | --- | --- |
| Replication of 60 findings | Analysis of the 29 replications completed by November 2026 | ReFiNe-MDD was repurposed as the pilot of the larger ReFiNe study with international contributions, so results are reported at this stage |
| Eligibility screening and ratings of original studies by two independent raters; agreement tested with Cohen's κ | All records rated by two raters. Disagreements reconciled, partly retrospectively. Open science practices rated by only one rater | One rater left the project |
| All success criteria analyzed equally | FWE-corrected anatomical criterion defined as primary | Alignment with the primary criterion of the ReFiNe study. Defined after preregistration |
| Region of interest from the original thresholded map | Atlas-based anatomical criterion added to the replication protocol before analyses. Original-map criterion not evaluated | Original maps were available for only 3 of 29 replications |
| All spatial criteria tested at FWE $p < .05$ and uncorrected $p < .001$ (including the peak voxel criterion) | Peak voxel tested at uncorrected $p < .05$ | Approach changed during the study and documented in the deviation protocol on the OSF. A single prespecified coordinate requires no correction for multiple tests, and $p < .001$ was considered overly conservative for this test |
| Predictors: sample size, power, effect size, open science practices, forecasts, similarity ratings, impact factor, h-index, citation impact. Stepwise regression and factor analysis | Predictors analyzed descriptively, except the h-index, which was not analyzed. No stepwise regression or factor analysis | Multivariable analyses not meaningful with 29 replications and few successful replications. The h-index for the year of publication was not reliably available, and current values are confounded with time since publication and career stage |
| Open science score of 7 items, including non-selective reporting | Score of 6 items; non-selective reporting not rated | Non-selective reporting could not be assessed reliably from the publications |
| Test of the hypothesis of a success rate below 40% (test not specified) | One-sided exact binomial test | Specification of an unspecified test |

Table S10. Definition of replication success for findings involving several groups or tests

| Finding | Key finding | Replication success required (as preregistered) |
| --- | --- | --- |
| Cai et al. 2015 | Smaller GMV in BD than in HC and MDD | Both directed contrasts, HC > BD and MDD > BD |
| Jia et al. 2022 | Smaller GMV in MPD than in FHR and HC | Main effect of group (F-test), with post hoc tests in the original direction |
| Vai et al. 2020 | Smaller GMV in BD than in MDD and HC | Both directed contrasts, BD < MDD and BD < HC (tested as t-contrasts instead of post hoc tests; Table S8) |
| Zhao et al. 2017 | Smaller GMV in MDD and SAD than in HC | Both directed contrasts, MDD < HC and SAD < HC |
| Gerritsen et al. 2012 | Smaller GMV in Met carriers with childhood adversity | Met carriers with adversity < Val/Val with adversity |
| Ide et al. 2015 | Genotype × diagnosis interaction | Interaction (F-test), with post hoc tests in the original direction |
| Kong et al. 2013 | Smaller caudate GMV in men with MDD | Diagnosis × sex interaction (F-test), with male MDD < male HC |
| Wu et al. 2021 | Perceived stress × age group interaction | Directed interaction: positive association in adolescents, negative in middle-aged adults |
| Hayakawa et al. 2013 | Smaller GMV with depressive symptoms in women | Negative association in women (separate model) |
| Yin et al. 2021 | Insular GMV mediates the association of sleep quality and depressive symptoms | Mediation effect; only one path could be tested voxel-wise, so rated as not replicated (path results in Figure S30) |

Table S11. Similarity ratings by domain and their association with replication success

| Domain / item | Team rating, mean (range) | Original-author rating, mean (range) | Primary criterion: rank-biserial r | p | Number of criteria met: Spearman ρ | p |
|---|---|---|---|---|---|---|
| **Participant population** | 3.70 (2.0–5.0) | 3.55 (2.0–5.0) | .05 | .530 | .15 | .260 |
| Sample | 3.70 (2.0–5.0) | 3.55 (2.0–5.0) | .05 | .532 | .15 | .268 |
| **Predictor** | 4.40 (3.0–5.0) | 3.50 (1.0–5.0) | .48 | .096 | .26 | .132 |
| Instrument | 4.30 (2.0–5.0) | 3.45 (1.0–5.0) | .56 | .071 | .17 | .231 |
| Operationalization | 4.50 (3.0–5.0) | 3.55 (1.0–5.0) | .22 | .375 | .32 | .089 |
| **MRI data and analysis** | 3.97 (3.0–5.0) | 3.76 (2.7–5.0) | −.06 | .599 | −.25 | .862 |
| Acquisition and preprocessing | 4.00 (3.0–5.0) | 3.55 (2.0–5.0) | .23 | .349 | −.19 | .792 |
| Analysis software | 4.10 (2.0–5.0) | 3.91 (3.0–5.0) | −.19 | .821 | −.44 | .974 |
| Region-of-interest definition | 3.80 (3.0–5.0) | 3.82 (2.0–5.0) | −.25 | .857 | .02 | .477 |
| **Statistical model** | 4.30 (2.7–5.0) | 3.64 (2.7–5.0) | −.30 | .831 | −.32 | .913 |
| Model type | 4.80 (4.0–5.0) | 4.09 (3.0–5.0) | −.06 | .835 | .01 | .539 |
| Covariates | 4.15 (2.0–5.0) | 3.55 (2.0–5.0) | −.25 | .879 | −.27 | .873 |
| Multiple-testing correction | 3.95 (1.0–5.0) | 3.27 (2.0–5.0) | −.22 | .779 | −.28 | .881 |
| **All nine items (mean score)** | 4.14 (3.3–4.7) | 3.64 (2.7–4.9) | .00 | .509 | −.13 | .710 |

*Note.* Similarity between the original and the replication study rated on nine items from 1 (not at all) to 5 (exact); domain scores (bold) are the means of their items. Team ratings $n = 20$ replications, original-author ratings $n = 11$ findings. Associations with replication success are shown for team ratings only (four successful replications among the 20); rank-biserial $r$ for the primary criterion and Spearman $\rho$ for the number of formal criteria met (0–7), with one-sided permutation $p$ (20,000 permutations; positive values indicate higher similarity in more successful replications), uncorrected. The grouping into domains and the item-level tests were not preregistered and are exploratory. Permutation $p$ for all nine items may differ slightly from Table S5 because of random permutation.

### Supplementary Figures

#### Figure S1. Further predictors by primary criterion

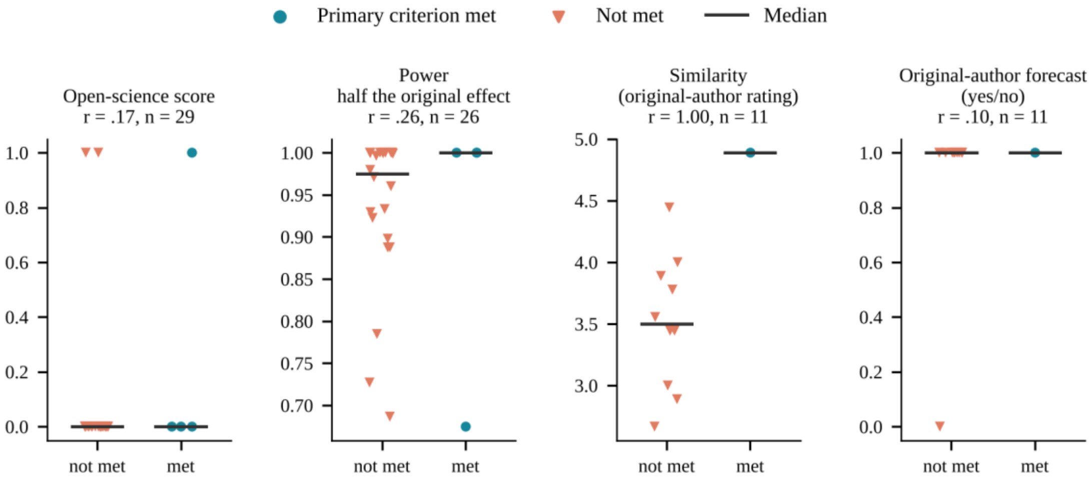


*Note.* Values of the four further predictors not shown in Fig. 3 of the main text, for replications that met (teal circles) or did not meet (rust triangles) the primary criterion, with medians. Panel titles give the rank-biserial $r$ and the number of replications with available data. These predictors are shown here because they hardly varied (open-science score, power for half the original effect) or were available for few findings (original-author ratings). Power for the original effect is not shown because it did not vary (all $\geq .996$). All p-FDR $\geq .67$ (Table S5).

### Figure S2. Power of a single test at the original peak

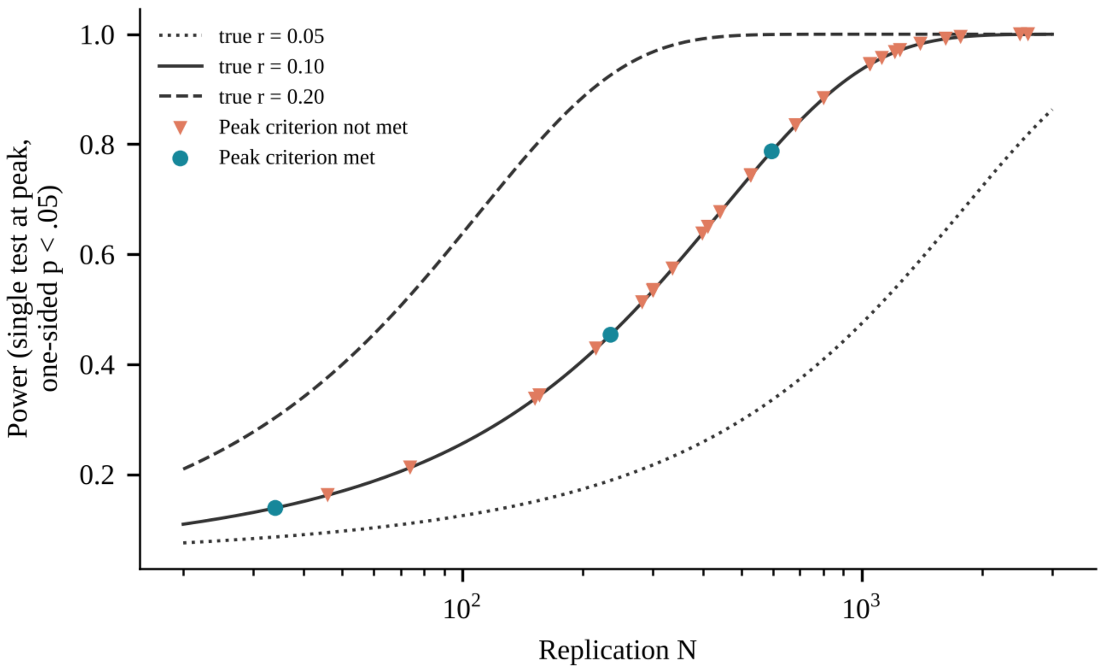


*Note.* Power of a one-sided test at $p < .05$ at the original peak coordinate as a function of replication sample size, for true effects of $r = .05$, .10 and .20. Each replication is placed on the $r = .10$ curve at its sample size. Teal circles, peak-voxel criterion met (3 of 29); rust triangles, not met. At the median replication sample size (481), power is about 29%, 71% and 100% for $r = .05$, .10 and .20.

### Figure S3. Associations of further predictors with each success criterion

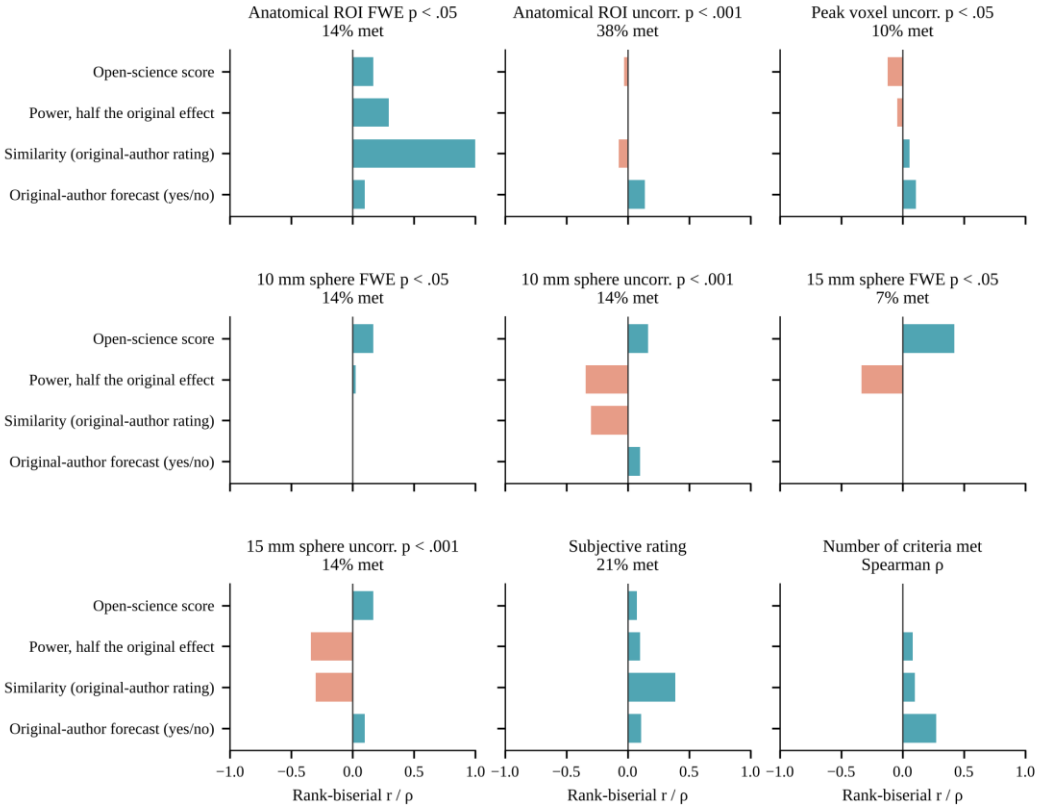



*Note.* Same format as Fig. 5 of the main text, for the four further predictors not shown there (power for the original effect was not tested, as it did not vary). Rank-biserial $r$ between each predictor and each binary criterion (positive values indicate higher values in replications that met the criterion) and Spearman $\rho$ with the number of formal criteria met. No association reached uncorrected $p < .05$. Missing bars, not estimable (no variance among successful replications). Original-author ratings were available for 11 findings.

### Figure S4. Open science practices per item

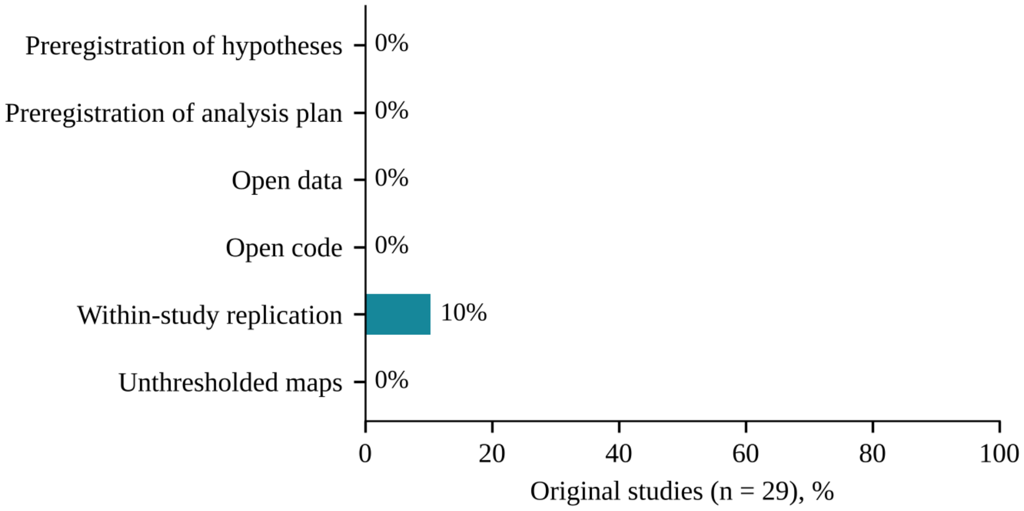


*Note.* Percentage of the original studies (n = 29) meeting each item of the preregistered open science rating. Partly met items count as half. The preregistered item on non-selective reporting is not shown. It was dropped from the sum score because it could not be rated reliably from the publications (rated as met in 95% of studies; Table S9).

### Figure S5. PRISMA flow diagram of the literature search and study selection

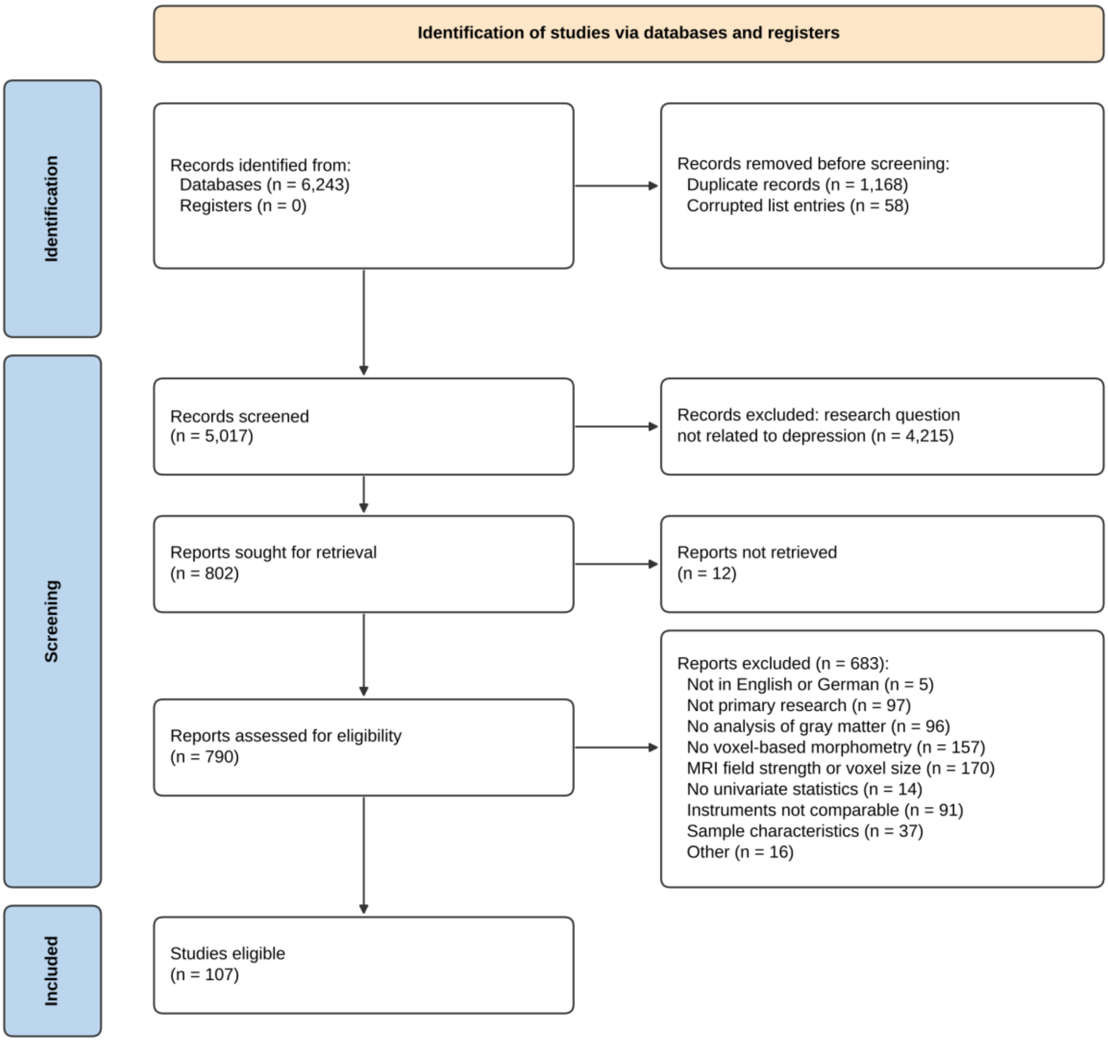


*Note.* Database searches yielded 6,243 records (no register records). After removal of 1,168 duplicates and 58 corrupted entries, 5,017 records were screened by title and abstract, and 4,215 were excluded because the research question was not related to depression. Of 802 reports sought for retrieval, 12 could not be retrieved. Of the 790 full texts assessed for eligibility, 683 were excluded (language, 5; not primary research, 97; no gray matter measure, 96; no voxel-based morphometry, 157; MRI field strength or voxel size, 170; no univariate statistics, 14; instruments not comparable with the cohort data, 91; sample could not be reconstructed, 37; other, 16). 107 studies met the eligibility criteria, of which 60 were randomly selected and offered to the replication teams.

### Individual replications

Figure S6. Replication of Blank et al. (2022): greater hippocampal, medial prefrontal and insular gray matter volume in adolescent- vs. adult-onset MDD

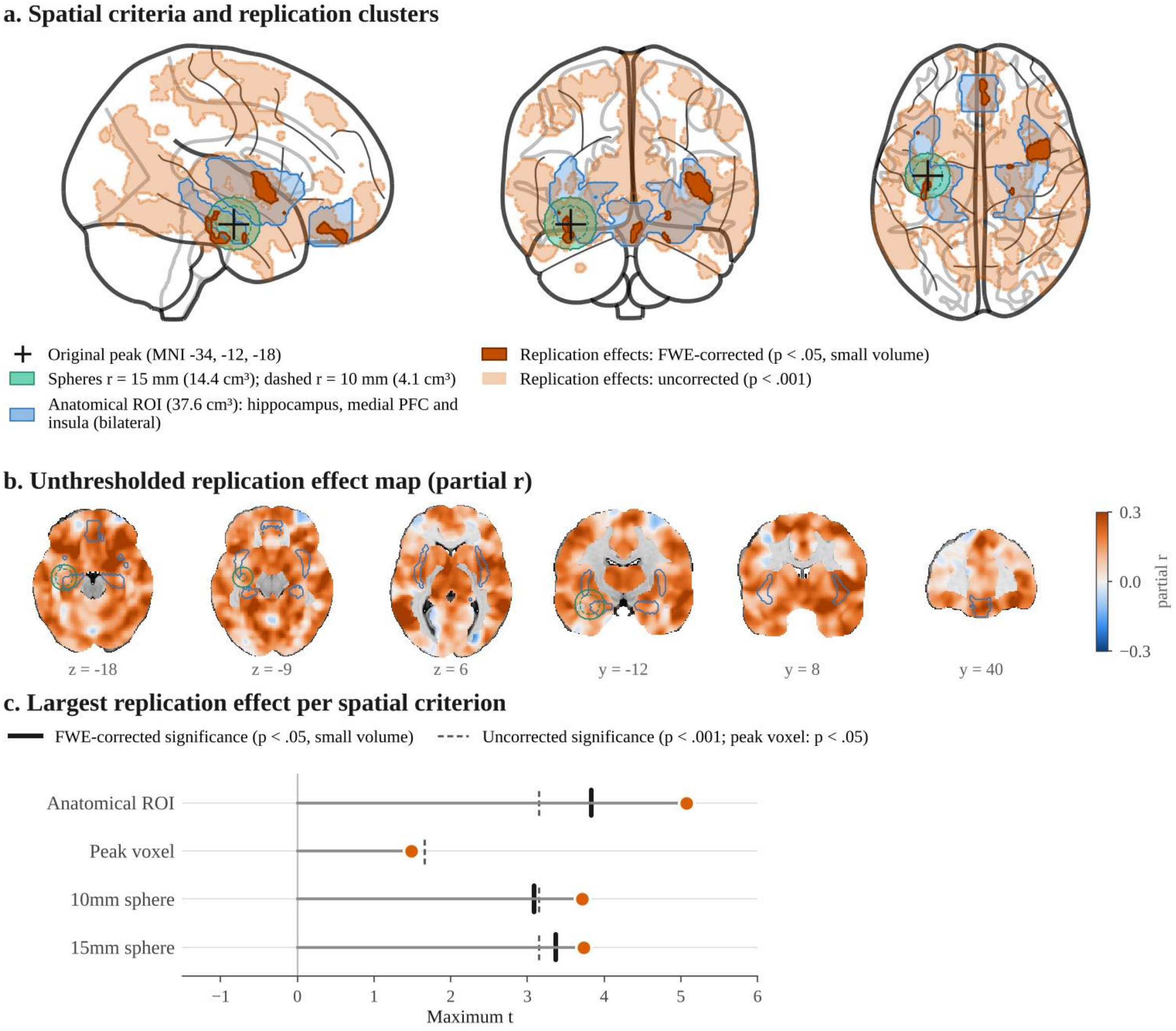



**d. Replication design**

*Predictor construct*
Age at onset of MDD (adolescent vs. adult)

*Operationalization*
Age at first depressive episode ≤ 19 (early onset) vs. > 19 years (adult onset); MDD by SCID-IV (MINI in BiDirect); remission HAMD-17 ≤ 7

*Replication sample*
N = 156 (MACS, MNC, BiDirect); EO n = 50, AO n = 106; remitted MDD

*Original sample*
N = 103; remitted MDD (early vs. adult onset)

*Model*
Cross-sectional ANCOVA in MDD, one-sided EO > AO; covariates age, sex, TIV, scanner site

*Note.* (a) Glass-brain projections of the spatial criteria: original peak (cross), spheres around the original peak (teal), anatomical ROI (blue) and replication effects in the original direction: dark orange, FWE-corrected $p < .05$ (small-volume correction within the respective spatial criterion); semi-transparent orange, uncorrected $p < .001$. (b) Unthresholded replication effect map (partial r). (c) Largest replication effect (maximum t) within each spatial criterion; orange = original direction, blue = opposite direction. (d) Replication design. Abbreviations: FWE, family-wise error; ROI, region of interest; TIV, total intracranial volume; MACS, Marburg-Münster Affective Disorders Cohort Study; MNC, Münster Neuroimaging Cohort; MDD, major depressive disorder; EO, early (adolescent) onset; AO, adult onset; SCID-IV, Structured Clinical Interview for DSM-IV; MINI, Mini-International Neuropsychiatric

Interview; HAMD-17, Hamilton Depression Rating Scale, 17 items; PFC, prefrontal cortex; ANCOVA, analysis of covariance.

### Figure S7. Replication of Cai et al. (2015): smaller right middle cingulate gray matter volume in bipolar I disorder vs. unipolar depression and healthy controls

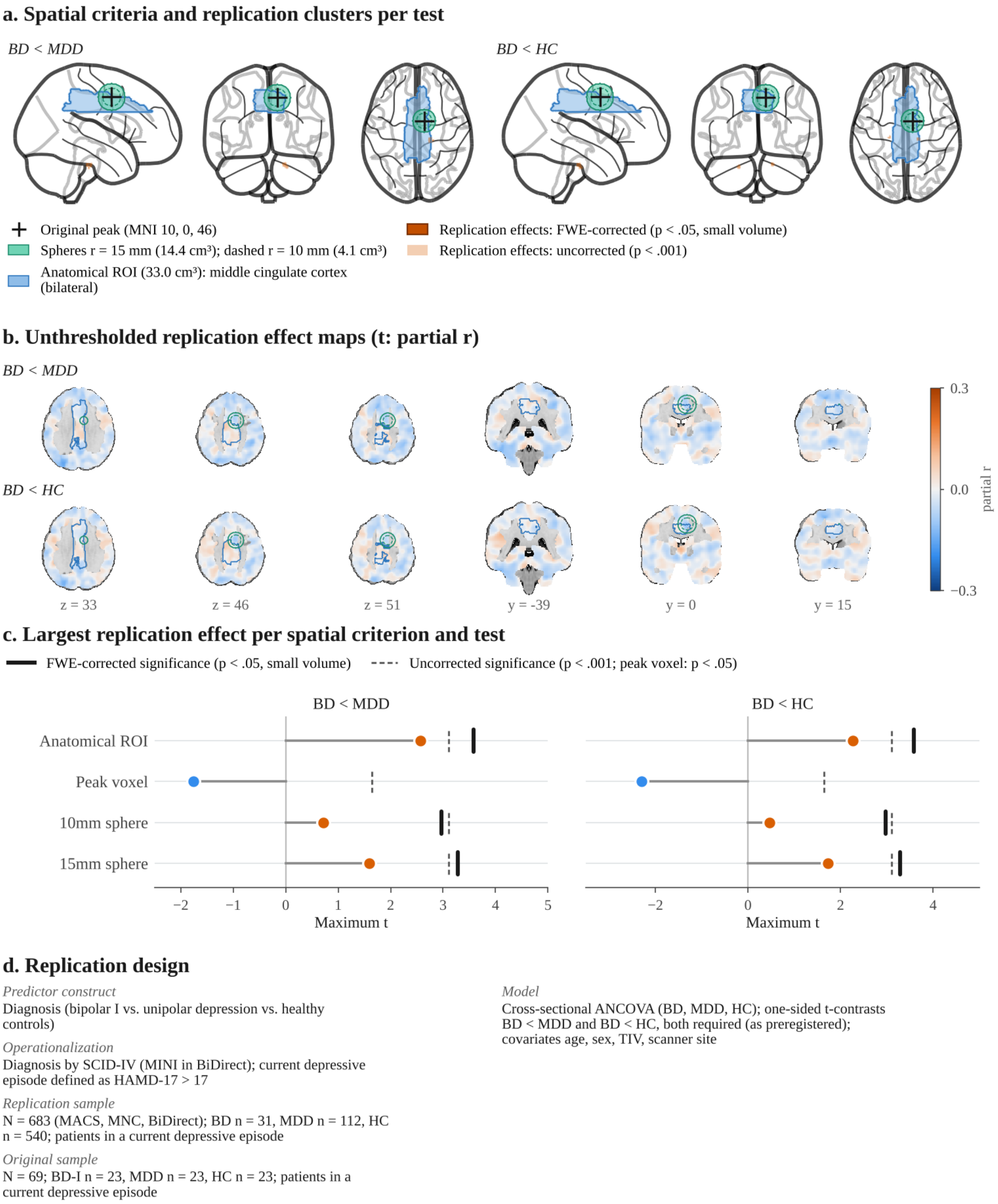



*Note.* (a) Glass-brain projections of the spatial criteria: original peak (cross), spheres around the original peak (teal), anatomical ROI (blue) and replication effects in the original direction: dark orange, FWE-corrected $p < .05$ (small-volume correction within the respective spatial criterion); semi-transparent orange, uncorrected $p < .001$. (b) Unthresholded replication effect map (partial r). (c) Largest replication effect (maximum t) within each spatial criterion; orange = original direction, blue = opposite direction. (d) Replication design. Abbreviations: FWE, family-wise error; ROI, region of interest; TIV, total intracranial volume; MACS, Marburg-Münster Affective Disorders Cohort Study; MNC, Münster Neuroimaging Cohort; BD, bipolar disorder; MDD, major depressive disorder; BD-I, bipolar I disorder; HC, healthy controls; SCID-IV, Structured Clinical Interview for DSM-IV; MINI, Mini-International

Neuropsychiatric Interview; HAMD-17, Hamilton Depression Rating Scale, 17 items; ANCOVA, analysis of covariance.

Figure S8. Replication of Fujino et al. (2015): larger pre-treatment anterior cingulate gray matter volume predicts better response to cognitive behavioral therapy in MDD

**a. Spatial criteria and replication clusters**

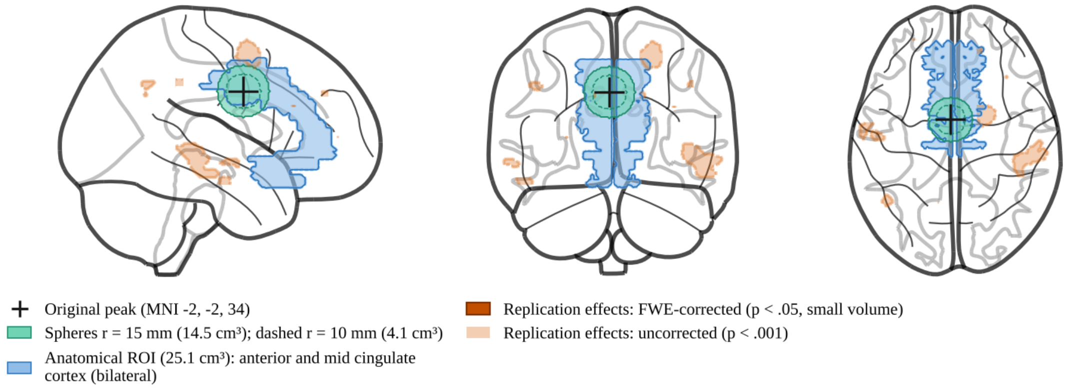



**b. Unthresholded replication effect map (partial r)**

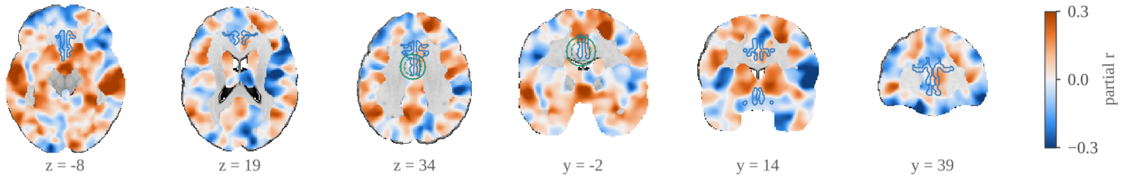



**c. Largest replication effect per spatial criterion**

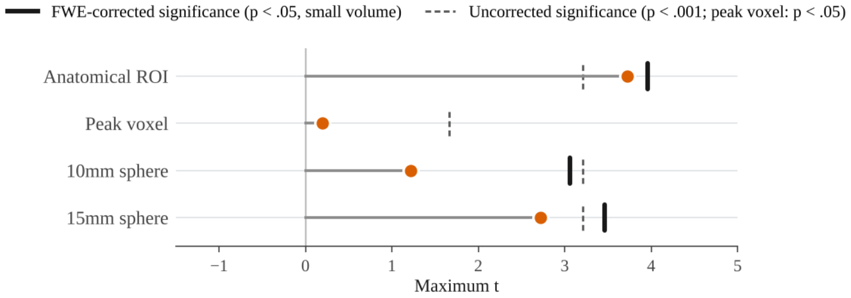



**d. Replication design**

*Predictor construct*
Response to cognitive behavioral therapy

*Operationalization*
Relative BDI-I reduction from pre- to post-CBT ((pre − post)/pre); original: BDI-II

*Replication sample*
N = 74 (PING); patients with MDD receiving CBT

*Original sample*
N = 10; patients with MDD receiving CBT

*Model*
Pre-treatment gray matter volume; multiple regression, one-sided positive association with CBT response; covariates age, sex, TIV

*Note.* (a) Glass-brain projections of the spatial criteria: original peak (cross), spheres around the original peak (teal), anatomical ROI (blue) and replication effects in the original direction: dark orange, FWE-corrected $p < .05$ (small-volume correction within the respective spatial criterion); semi-transparent orange, uncorrected $p < .001$. (b) Unthresholded replication effect map (partial r). (c) Largest replication effect (maximum t) within each spatial criterion; orange = original direction, blue = opposite direction. (d) Replication design. Abbreviations: FWE, family-wise error; ROI, region of interest; TIV, total intracranial volume; MACS, Marburg-Münster Affective Disorders Cohort Study; MDD, major depressive disorder; BDI-I, Beck Depression Inventory; CBT, cognitive behavioral therapy.

### Figure S9. Replication of Gerritsen et al. (2012): smaller subgenual anterior cingulate gray matter volume in BDNF Met carriers with childhood adversity

#### a. Spatial criteria and replication clusters

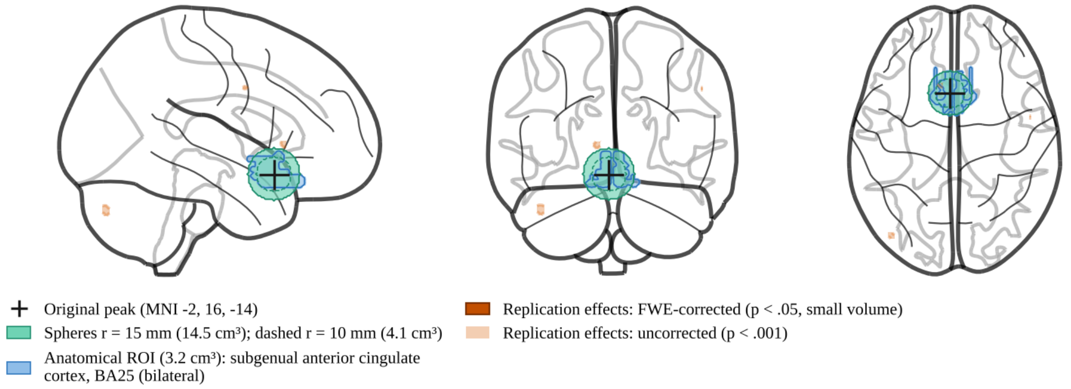



#### b. Unthresholded replication effect map (partial r)

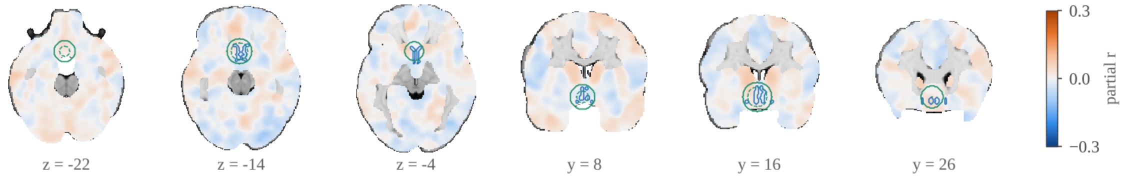



#### c. Largest replication effect per spatial criterion

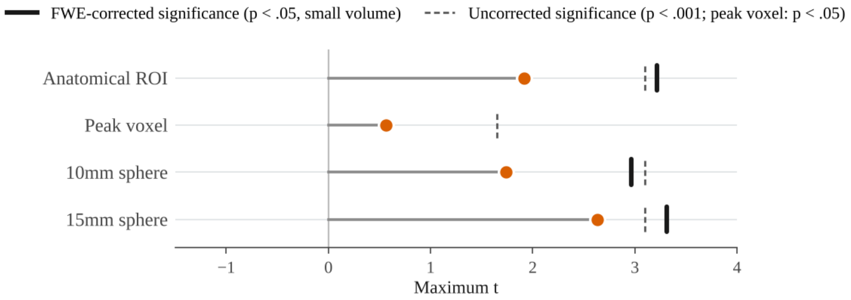



#### d. Replication design

*Predictor construct*
BDNF Val66Met genotype × childhood adversity

*Operationalization*
Met carriers (pooled) vs. Val/Val × childhood adversity (CTQ; original: another self-report questionnaire)

*Replication sample*
N = 1,050 (MACS, MNC, BiDirect); Val/Val n = 680, Met carriers n = 371; healthy adults

*Original sample*
N = 293; healthy adults

*Model*
Full factorial ANCOVA, one-sided Met carriers with CA < Val/Val with CA (preregistered: < all other groups); covariates age, sex, PROMIS T-score, scanner site, TIV

*Note.* (a) Glass-brain projections of the spatial criteria: original peak (cross), spheres around the original peak (teal), anatomical ROI (blue) and replication effects in the original direction: dark orange, FWE-corrected $p < .05$ (small-volume correction within the respective spatial criterion); semi-transparent orange, uncorrected $p < .001$. (b) Unthresholded replication effect map (partial r). (c) Largest replication effect (maximum t) within each spatial criterion; orange = original direction, blue = opposite direction. (d) Replication design. Abbreviations: FWE, family-wise error; ROI, region of interest; TIV, total intracranial volume; MACS, Marburg-Münster Affective Disorders Cohort Study; MNC, Münster Neuroimaging Cohort; BDNF, brain-derived neurotrophic factor; CA, childhood adversity; PROMIS, Patient-Reported Outcomes Measurement Information System; ANCOVA, analysis of covariance.

### Figure S10. Replication of Goerlich-Dobre et al. (2014): greater insula gray matter volume in individuals with high vs. low alexithymia

#### a. Spatial criteria and replication clusters

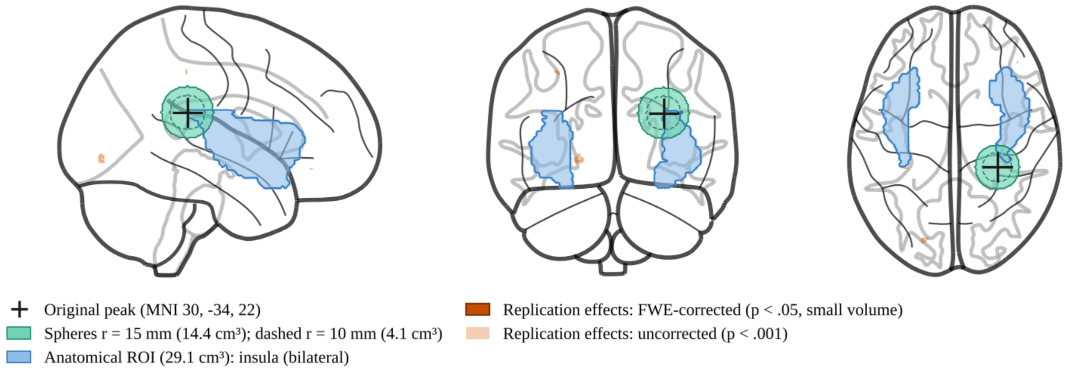


#### b. Unthresholded replication effect map (partial r)

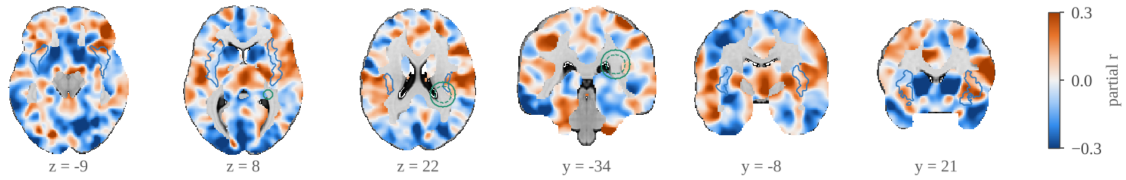


#### c. Largest replication effect per spatial criterion

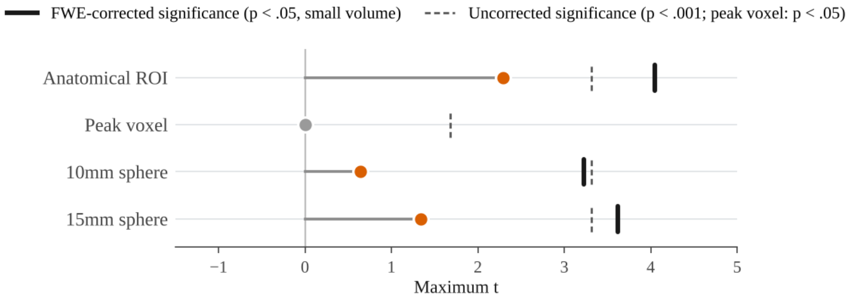


#### d. Replication design

*Predictor construct*
Alexithymia (high vs. low)

*Operationalization*
TAS-20 total ≥ 61 (high) vs. ≤ 35 (low), cut-offs as in the original

*Replication sample*
N = 46 (MACS, MNC); healthy adults

*Original sample*
N = 39; high n = 20, low n = 20 recruited (one excluded); healthy adults

*Model*
Cross-sectional two-group ANCOVA, one-sided high > low alexithymia; covariates age, sex, TIV

*Note.* (a) Glass-brain projections of the spatial criteria: original peak (cross), spheres around the original peak (teal), anatomical ROI (blue) and replication effects in the original direction: dark orange, FWE-corrected $p < .05$ (small-volume correction within the respective spatial criterion); semi-transparent orange, uncorrected $p < .001$. (b) Unthresholded replication effect map (partial r). (c) Largest replication effect (maximum t) within each spatial criterion; orange = original direction, blue = opposite direction. (d) Replication design. Abbreviations: FWE, family-wise error; ROI, region of interest; TIV, total intracranial volume; MACS, Marburg-Münster Affective Disorders Cohort Study; MNC, Münster Neuroimaging Cohort; TAS-20, Toronto Alexithymia Scale; ANCOVA, analysis of covariance.

Figure S11. Replication of Goerlich-Dobre et al. (2015): smaller left amygdala gray matter volume with higher cognitive alexithymia

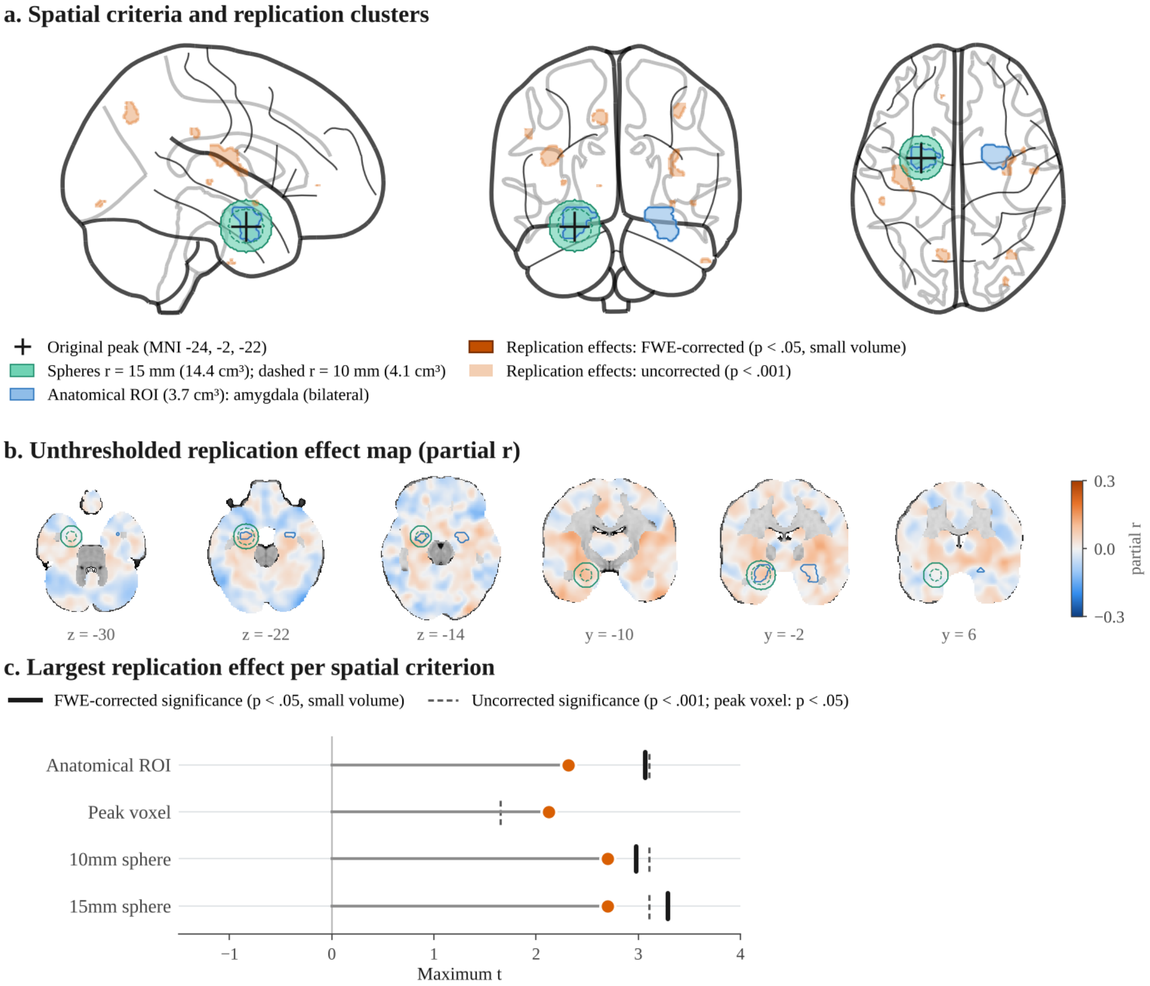



**d. Replication design**

*Predictor construct*
Alexithymia (continuous)

*Operationalization*
TAS-20 score, continuous (original: BVAQ)

*Replication sample*
N = 595 (MACS, MNC); healthy adults

*Original sample*
N = 125; healthy adults

*Model*
Cross-sectional multiple regression, one-sided negative association; covariates age, sex, TIV, scanner site

*Note.* (a) Glass-brain projections of the spatial criteria: original peak (cross), spheres around the original peak (teal), anatomical ROI (blue) and replication effects in the original direction: dark orange, FWE-corrected $p < .05$ (small-volume correction within the respective spatial criterion); semi-transparent orange, uncorrected $p < .001$. (b) Unthresholded replication effect map (partial r). (c) Largest replication effect (maximum t) within each spatial criterion; orange = original direction, blue = opposite direction. (d) Replication design. Abbreviations: FWE, family-wise error; ROI, region of interest; TIV, total intracranial volume; MACS, Marburg-Münster Affective Disorders Cohort Study; MNC, Münster Neuroimaging Cohort; TAS, Toronto Alexithymia Scale; TAS-20, Toronto Alexithymia Scale.

Figure S12. Replication of Hayakawa et al. (2013): smaller anterior cingulate and right rectal gyrus gray matter volume with subclinical depressive symptoms in women

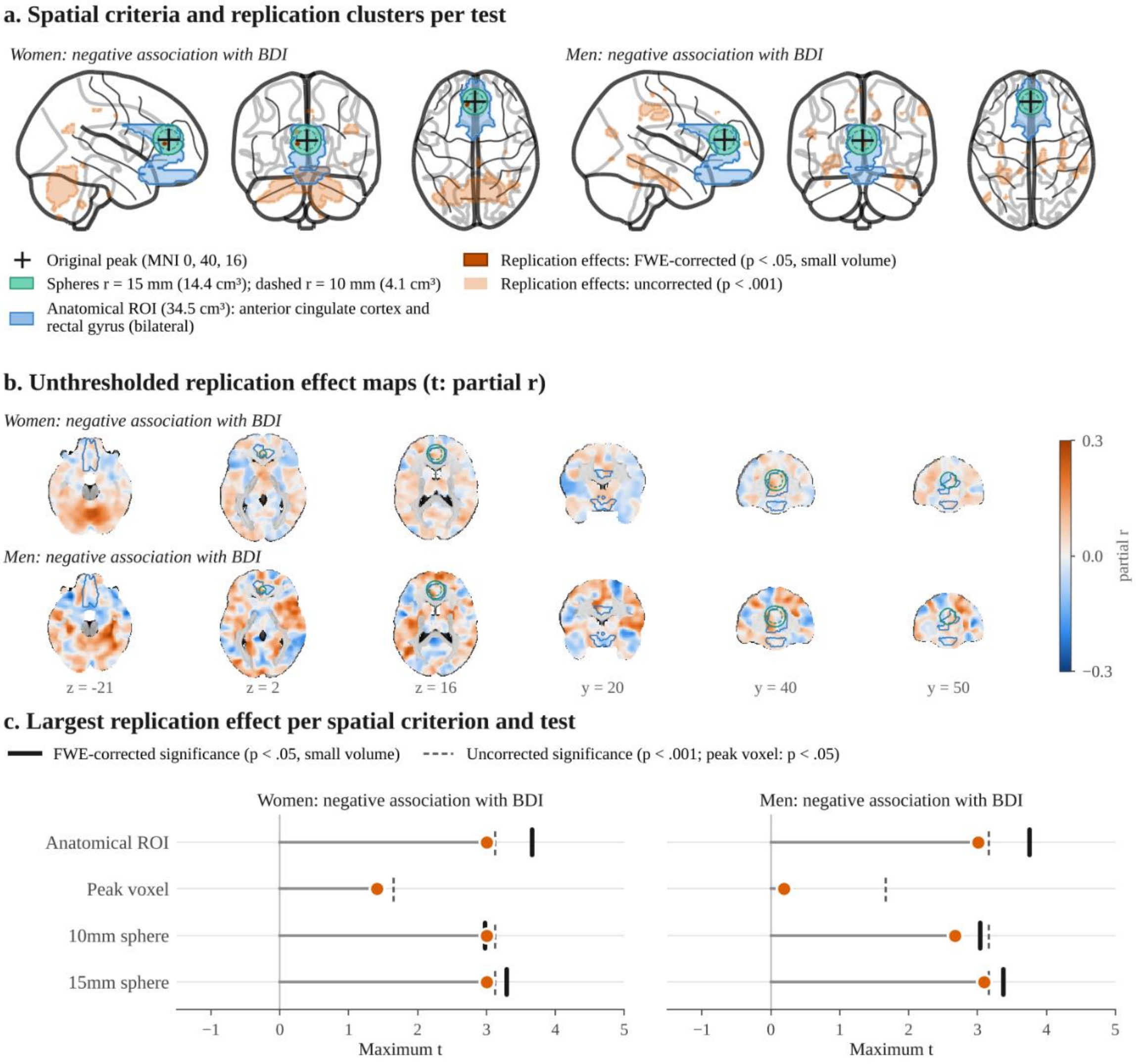



#### d. Replication design

*Predictor construct*
Subclinical depressive symptoms

*Operationalization*
BDI-I total score, continuous (original: CES-D)

*Replication sample*
N = 412 (MACS, MNC; 206 with BDI-I ≥ 8 and 206 matched controls); women n = 290, men n = 122, modelled separately

*Original sample*
N = 42 (21 with CES-D > 16, 21 matched controls; each 12 women, 9 men)

*Model*
Multiple regression, separately for women and men, one-sided negative association; replication required the effect in women (original finding); covariates age, TIV, MWT-B, scanner site

*Note.* (a) Glass-brain projections of the spatial criteria: original peak (cross), spheres around the original peak (teal), anatomical ROI (blue) and replication effects in the original direction: dark orange, FWE-corrected $p < .05$ (small-volume correction within the respective spatial criterion); semi-transparent orange, uncorrected $p < .001$. (b) Unthresholded replication effect map (partial r). (c) Largest replication effect (maximum t) within each spatial criterion; orange = original direction, blue = opposite direction. (d) Replication design. Abbreviations: FWE, family-wise error; ROI, region of interest; TIV, total intracranial volume; MACS, Marburg-Münster Affective Disorders Cohort Study; MNC, Münster Neuroimaging Cohort; BDI, Beck Depression Inventory; BDI-I, Beck Depression Inventory; CES-D, Center for Epidemiologic Studies Depression Scale; MWT-B, Mehrfachwahl-Wortschatz-Intelligenztest (verbal IQ).

Figure S13. Replication of Ide et al. (2015): BDNF Val66Met genotype × diagnosis interaction on left middle frontal gray matter volume in treatment-naive MDD

##### a. Spatial criteria and replication clusters

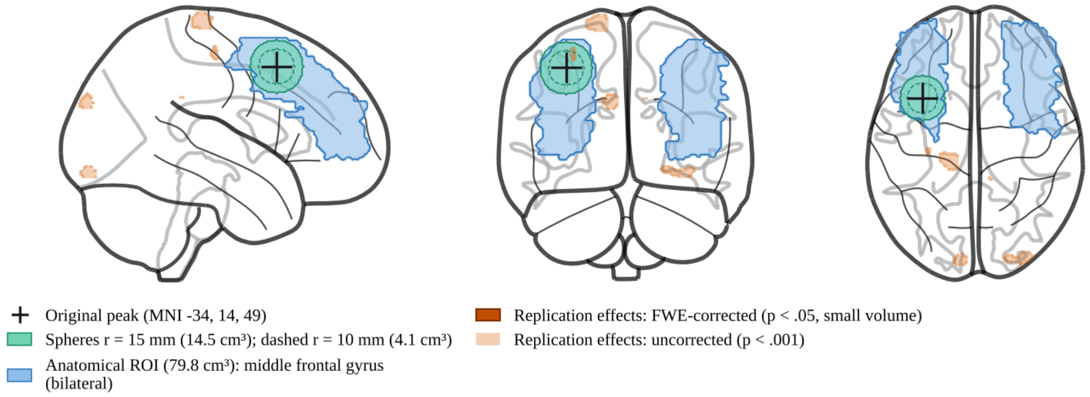


##### b. Unthresholded replication effect map (partial η, F-test)

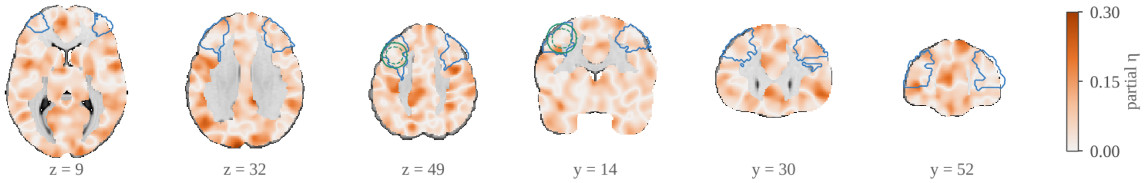


##### c. Largest replication effect per spatial criterion

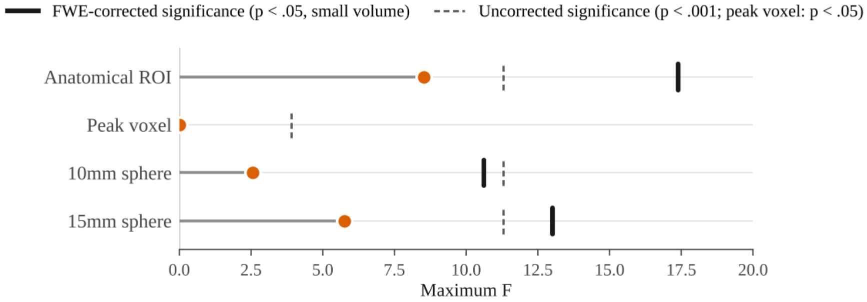


##### d. Replication design

*Predictor construct*
BDNF Val66Met genotype × MDD diagnosis

*Operationalization*
Met carriers vs. Val/Val (genotyping); MDD by SCID-IV (MINI in BiDirect)

*Replication sample*
N = 152 (MACS, MNC, BiDirect); MDD n = 76 (Met carriers 21, Val/Val 55), HC n = 76 (26, 50); first-episode, unmedicated MDD

*Original sample*
N = 80; MDD n = 38 (Met carriers 25, Val/Val 13), HC n = 42 (26, 16); first-episode, drug-naive MDD

*Model*
2 × 2 ANCOVA, genotype × diagnosis interaction (F-test; post hoc direction check); covariates age, sex, years of education, TIV, scanner site

*Note.* (a) Glass-brain projections of the spatial criteria: original peak (cross), spheres around the original peak (teal), anatomical ROI (blue) and replication effects (F-contrast, undirected): dark orange, FWE-corrected $p < .05$ (small-volume correction within the respective spatial criterion); semi-transparent orange, uncorrected $p < .001$. (b) Unthresholded replication effect map , undirected. (c) Largest replication effect (maximum F) within each spatial criterion. (d) Replication design. Abbreviations: FWE, family-wise error; ROI, region of interest; TIV, total intracranial volume; MACS, Marburg-Münster Affective Disorders Cohort Study; MNC, Münster Neuroimaging Cohort; BDNF, brain-derived neurotrophic factor; MDD, major depressive disorder; HC, healthy controls; SCID-IV, Structured Clinical Interview for DSM-IV; MINI, Mini-International Neuropsychiatric Interview; ANCOVA, analysis of covariance.

Figure S14. Replication of Jia et al. (2022): shared gray matter volume differences in the right fusiform and inferior occipital gyri across first-episode psychiatric disorders

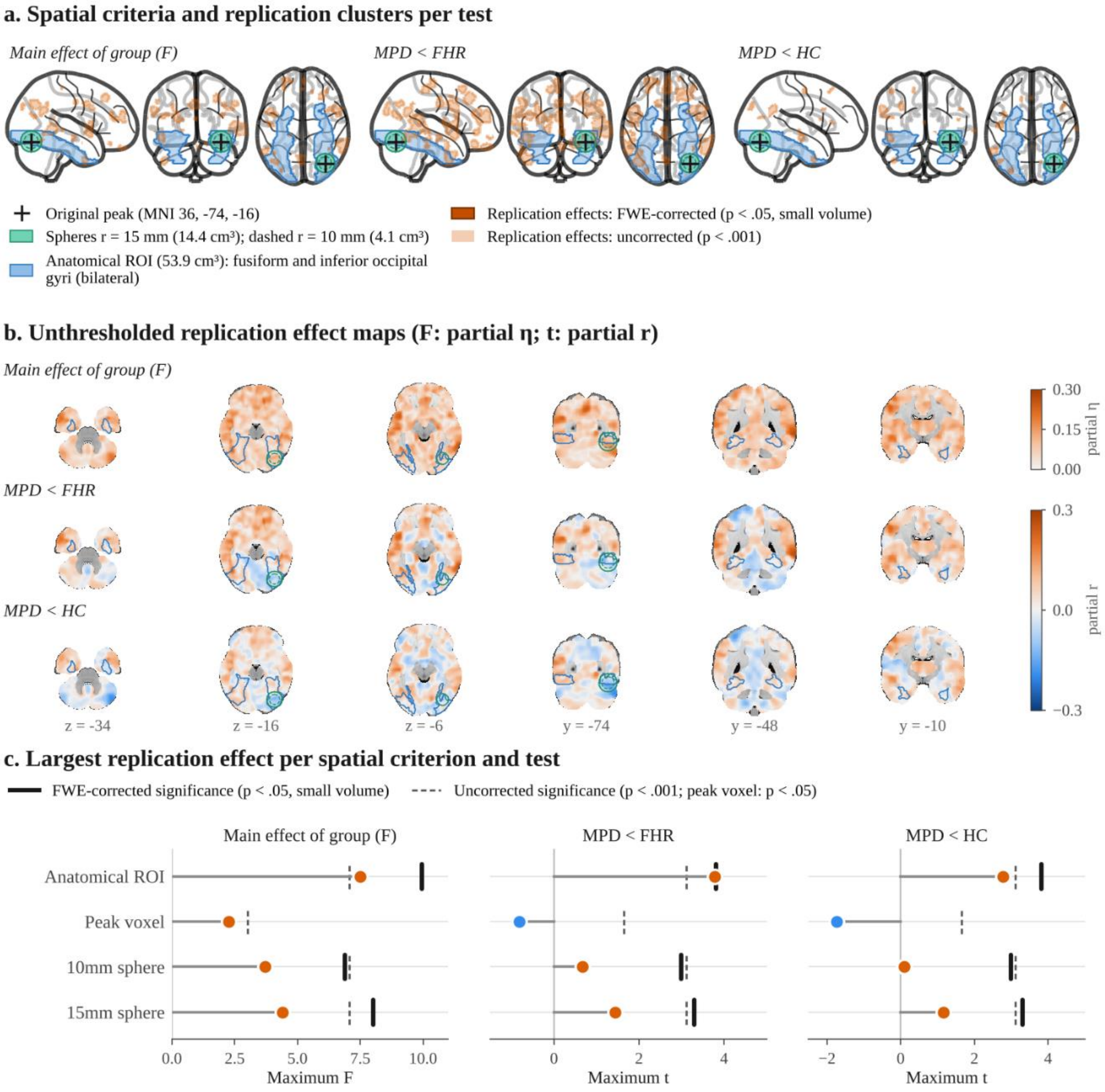



#### d. Replication design

*Predictor construct*
Diagnostic group

*Operationalization*
First-episode MPD (MDD, BD, SZ) vs. unaffected first-degree relatives (FHR) vs. HC; diagnoses by SCID-IV

*Replication sample*
N = 300 (MACS); MPD n = 100 (MDD 73, SZ 22, BD 5), FHR n = 100, HC n = 100

*Original sample*
N = 287; MPD n = 100 (MDD 35, BD 32, SZ 33), FHR n = 87, HC n = 100

*Model*
ANCOVA (MPD, FHR, HC): main effect of group (F-test), with post hoc t-contrasts MPD < FHR and MPD < HC (as preregistered); covariates age, sex, years of education, TIV, scanner dummies (added after preregistration)

*Note.* (a) Glass-brain projections of the spatial criteria: original peak (cross), spheres around the original peak (teal), anatomical ROI (blue) and replication effects (F-contrast, undirected): dark orange, FWE-corrected $p < .05$ (small-volume correction within the respective spatial criterion); semi-transparent orange, uncorrected $p < .001$. (b) Unthresholded replication effect map, undirected. (c) Largest replication effect (maximum F) within each spatial criterion. (d) Replication design. Abbreviations: FWE, family-wise error; ROI, region of interest; TIV, total intracranial volume; MACS, Marburg-Münster Affective Disorders Cohort Study; FHR, familial high risk; MPD, major psychiatric disorders; MDD, major depressive disorder; BD, bipolar disorder; HC, healthy controls; SZ, schizophrenia; SCID-IV, Structured Clinical Interview for DSM-IV; ANCOVA, analysis of covariance.

Figure S15. Replication of Kong et al. (2013): sex-specific caudate gray matter volume differences in MDD vs. healthy controls (diagnosis × sex interaction)

#### a. Spatial criteria and replication clusters per test

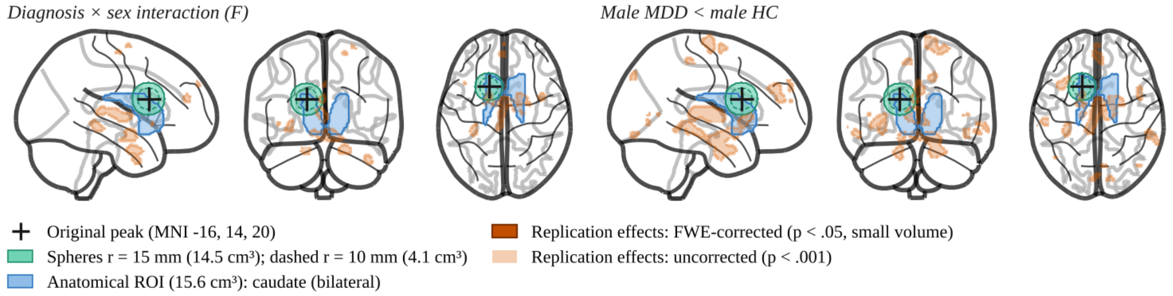


#### b. Unthresholded replication effect maps (F: partial η; t: partial r)

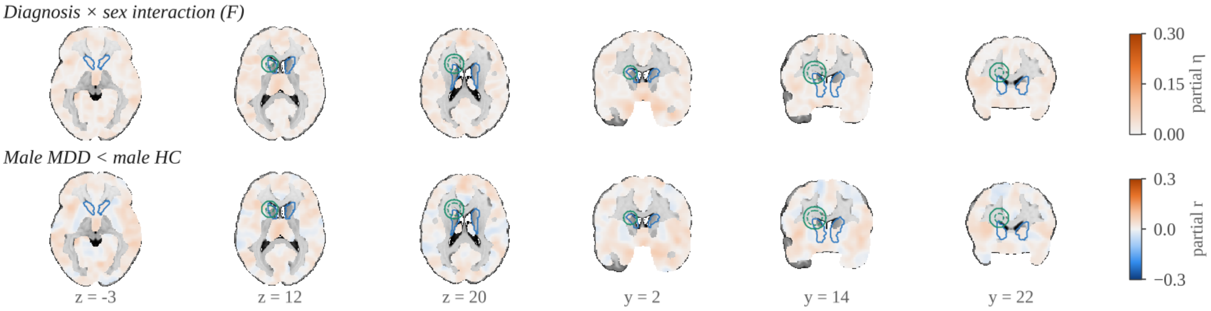


#### c. Largest replication effect per spatial criterion and test

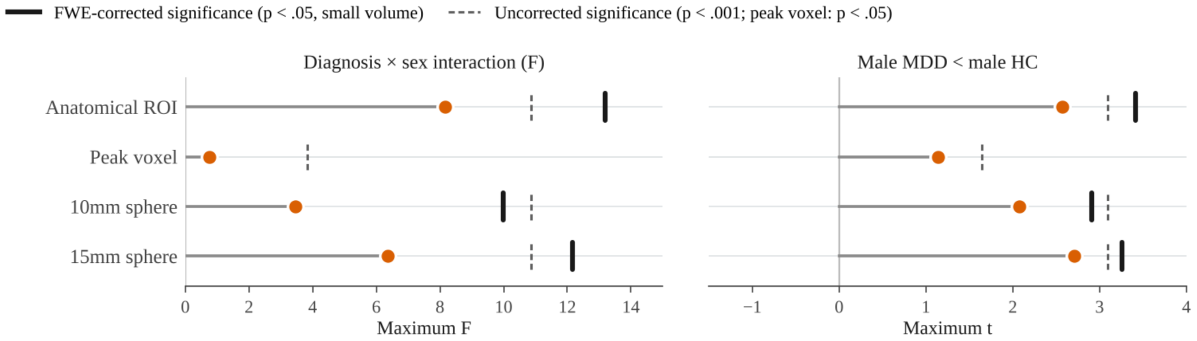


#### d. Replication design

*Predictor construct*
MDD diagnosis × sex

*Operationalization*
Diagnosis by SCID-IV (MINI in BiDirect); MDD additionally HAMD-17 ≥ 24 or BDI ≥ 29; self-reported sex

*Replication sample*
N = 2,490 (MACS, MNC, BiDirect); MDD n = 152 (91 women, 61 men), HC n = 2,338 (1,333 women, 1,005 men); medication-naive MDD

*Original sample*
N = 62; MDD n = 29 (16 women, 13 men), HC n = 33 (17 women, 16 men); medication-naive MDD

*Model*
Full factorial ANCOVA: diagnosis × sex interaction (F-test) with male MDD < male HC (t-contrast), as preregistered; covariates age, TIV, scanner site

*Note.* (a) Glass-brain projections of the spatial criteria: original peak (cross), spheres around the original peak (teal), anatomical ROI (blue) and replication effects (F-contrast, undirected): dark orange, FWE-corrected $p < .05$ (small-volume correction within the respective spatial criterion); semi-transparent orange, uncorrected $p < .001$. (b) Unthresholded replication effect map , undirected. (c) Largest replication effect (maximum F) within each spatial criterion. (d) Replication design. Abbreviations: FWE, family-wise error; ROI, region of interest; TIV, total intracranial volume; MACS, Marburg-Münster Affective Disorders Cohort Study; MNC, Münster Neuroimaging Cohort; MDD, major depressive disorder; HC, healthy controls; SCID-IV, Structured Clinical Interview for DSM-IV;

MINI, Mini-International Neuropsychiatric Interview; HAMD-17, Hamilton Depression Rating Scale, 17 items; BDI, Beck Depression Inventory; ANCOVA, analysis of covariance.

Figure S16. Replication of Kühn et al. (2012): smaller inferior frontal and cingulate gray matter volume with higher rumination in healthy adults

**a. Spatial criteria and replication clusters**

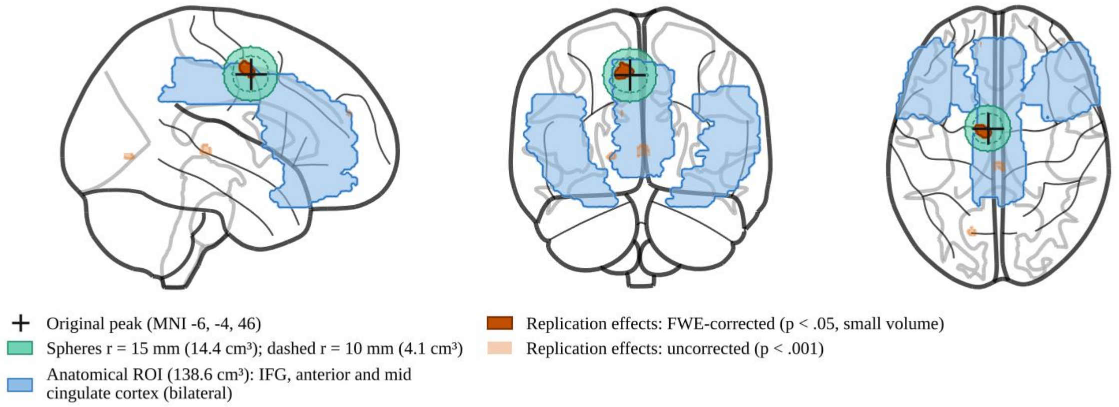



**b. Unthresholded replication effect map (partial r)**

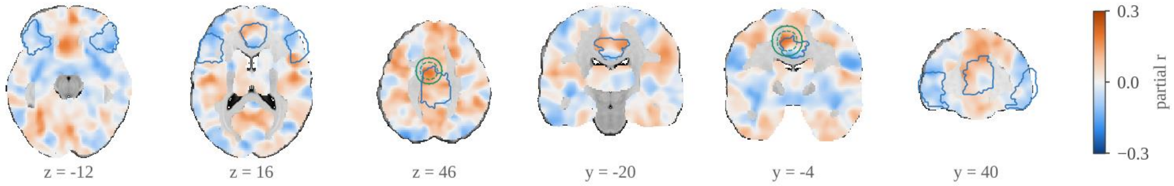



**c. Largest replication effect per spatial criterion**

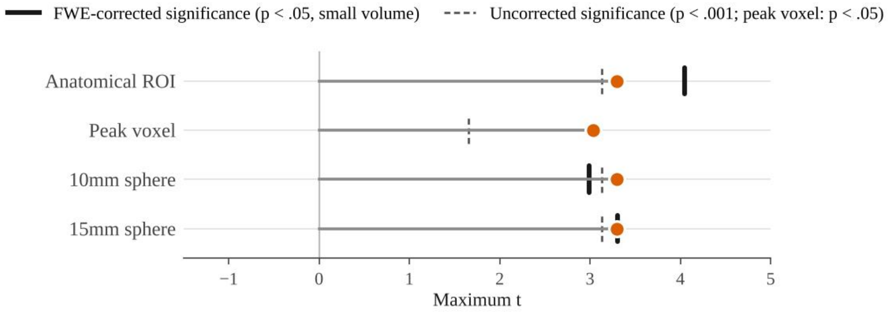



**d. Replication design**

*Predictor construct*
Rumination

*Operationalization*
RSQ rumination subscale, continuous (original: Ruminative Responses Scale)

*Replication sample*
N = 235 (MNC); healthy adults aged 18–35

*Original sample*
N = 36; healthy adults aged 18–32

*Model*
Cross-sectional multiple regression, one-sided negative association; covariates age, sex, BDI, TIV

*Note.* (a) Glass-brain projections of the spatial criteria: original peak (cross), spheres around the original peak (teal), anatomical ROI (blue) and replication effects in the original direction: dark orange, FWE-corrected $p < .05$ (small-volume correction within the respective spatial criterion); semi-transparent orange, uncorrected $p < .001$. (b) Unthresholded replication effect map (partial r). (c) Largest replication effect (maximum t) within each spatial criterion; orange = original direction, blue = opposite direction. (d) Replication design. Abbreviations: FWE, family-wise error; ROI, region of interest; TIV, total intracranial volume; MNC, Münster Neuroimaging Cohort; RSQ, Response Styles Questionnaire; BDI, Beck Depression Inventory; IFG, inferior frontal gyrus.

Figure S17. Replication of Lee et al. (2022): greater medial and posterior thalamic gray matter volume in trauma-exposed individuals vs. unexposed controls

#### a. Spatial criteria and replication clusters

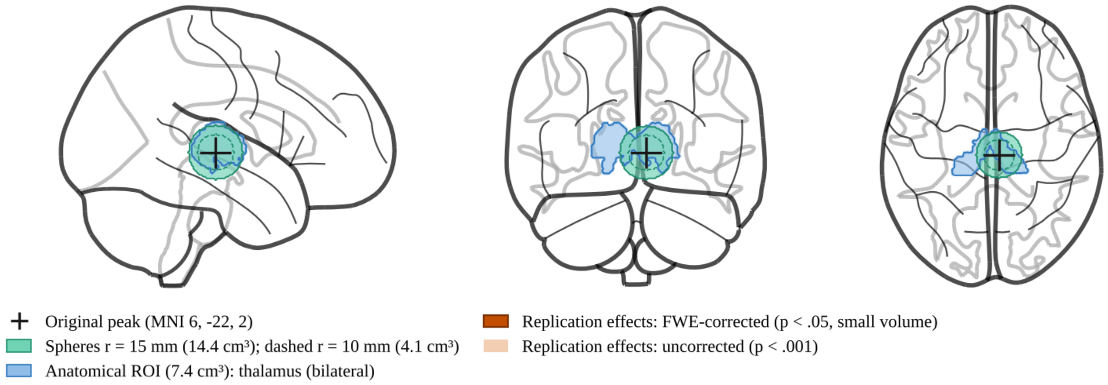



#### b. Unthresholded replication effect map (partial r)

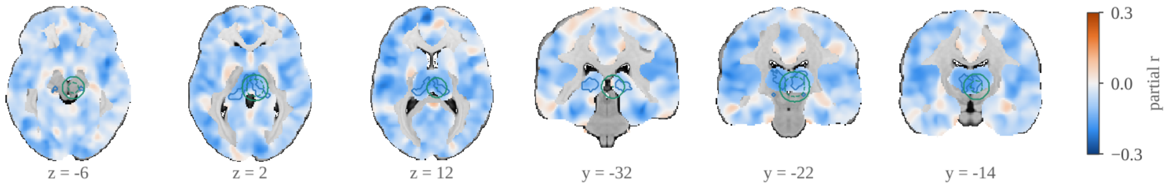



#### c. Largest replication effect per spatial criterion

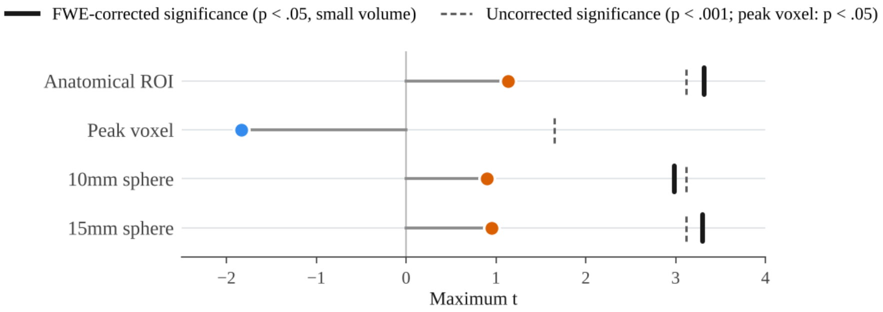



#### d. Replication design

*Predictor construct*
Trauma exposure

*Operationalization*
≥ 1 potentially traumatic event on the THQ vs. none

*Replication sample*
N = 282 (MACS); exposed n = 141, unexposed n = 141; general cohort sample

*Original sample*
N = 105; North Korean refugees n = 50 vs. South Korean residents n = 55; refugee sample

*Model*
Cross-sectional two-group comparison, one-sided
exposed > unexposed; covariates age, sex, TIV, scanner dummies
(added after preregistration)

*Note.* (a) Glass-brain projections of the spatial criteria: original peak (cross), spheres around the original peak (teal), anatomical ROI (blue) and replication effects in the original direction: dark orange, FWE-corrected $p < .05$ (small-volume correction within the respective spatial criterion); semi-transparent orange, uncorrected $p < .001$. (b) Unthresholded replication effect map (partial r). (c) Largest replication effect (maximum t) within each spatial criterion; orange = original direction, blue = opposite direction. (d) Replication design. Abbreviations: FWE, family-wise error; ROI, region of interest; TIV, total intracranial volume; MACS, Marburg-Münster Affective Disorders Cohort Study; TE, trauma-exposed; THQ, Trauma History Questionnaire; ANCOVA, analysis of covariance.

### Figure S18. Replication of Lu et al. (2019): reduced left dorsolateral prefrontal gray matter volume in adults with childhood trauma exposure, independent of MDD diagnosis

#### a. Spatial criteria and replication clusters

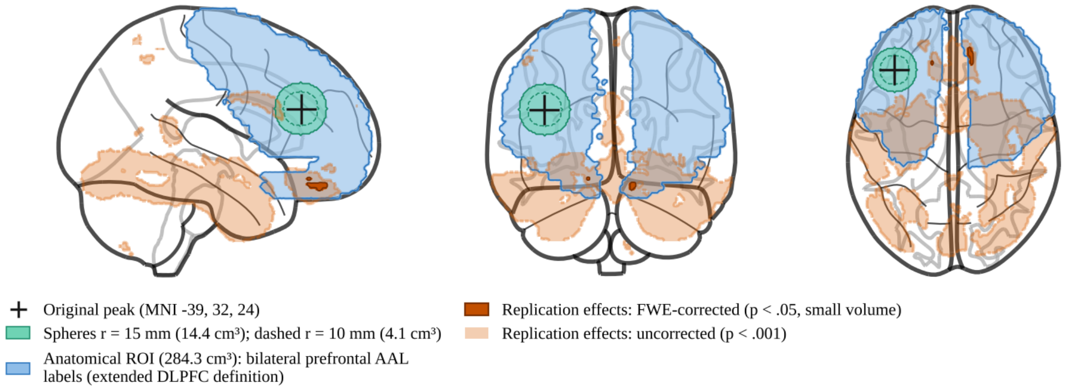


#### b. Unthresholded replication effect map (partial r)

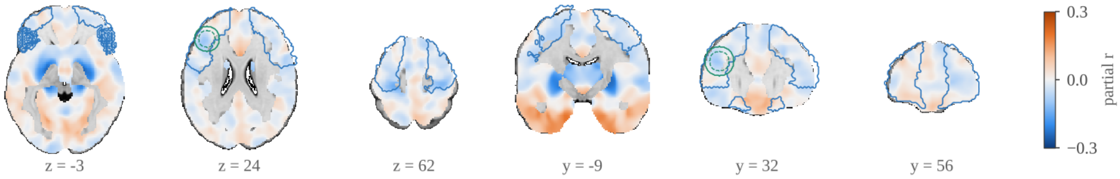


#### c. Largest replication effect per spatial criterion

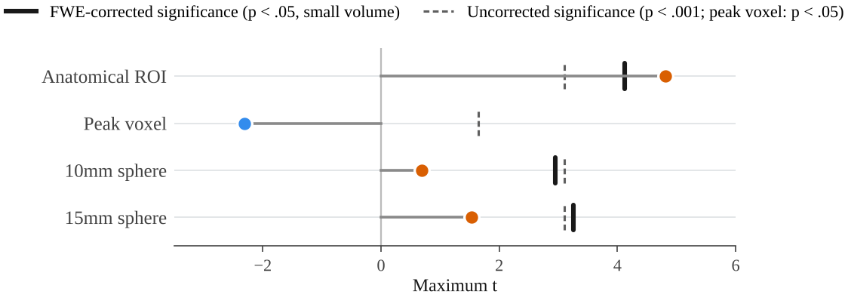


#### d. Replication design

*Predictor construct*
Childhood trauma exposure (yes vs. no)

*Operationalization*
CTQ (German version), exposure = at least one subscale at or above the moderate-to-severe cut-off (as in the original)

*Replication sample*
N = 1,211 (MACS, MNC, BiDirect); MDD with CTE n = 146, without n = 136, HC with CTE n = 144, without n = 785; aged 18–66

*Original sample*
N = 78; MDD with CTE n = 16, without n = 14, HC with CTE n = 24, without n = 24; aged 18–39

*Model*
2 × 2 ANCOVA (trauma × diagnosis), one-sided main effect exposed < not exposed; covariates age, sex, scanner site, TIV

*Note.* (a) Glass-brain projections of the spatial criteria: original peak (cross), spheres around the original peak (teal), anatomical ROI (blue) and replication effects in the original direction: dark orange, FWE-corrected $p < .05$ (small-volume correction within the respective spatial criterion); semi-transparent orange, uncorrected $p < .001$. (b) Unthresholded replication effect map (partial r). (c) Largest replication effect (maximum t) within each spatial criterion; orange = original direction, blue = opposite direction. (d) Replication design. Abbreviations: FWE, family-wise error; ROI, region of interest; TIV, total intracranial volume; CTQ, Childhood Trauma Questionnaire; DLPFC, dorsolateral prefrontal cortex; HC, healthy controls; MACS, Marburg-Münster Affective Disorders Cohort Study; MNC, Münster Neuroimaging Cohort; MDD, major depressive disorder; CTE, childhood trauma exposure; ANCOVA, analysis of covariance.

### Figure S19. Replication of Ma & Zhang (2022): smaller precuneus gray matter volume with poorer subjective sleep quality in MDD

#### a. Spatial criteria and replication clusters

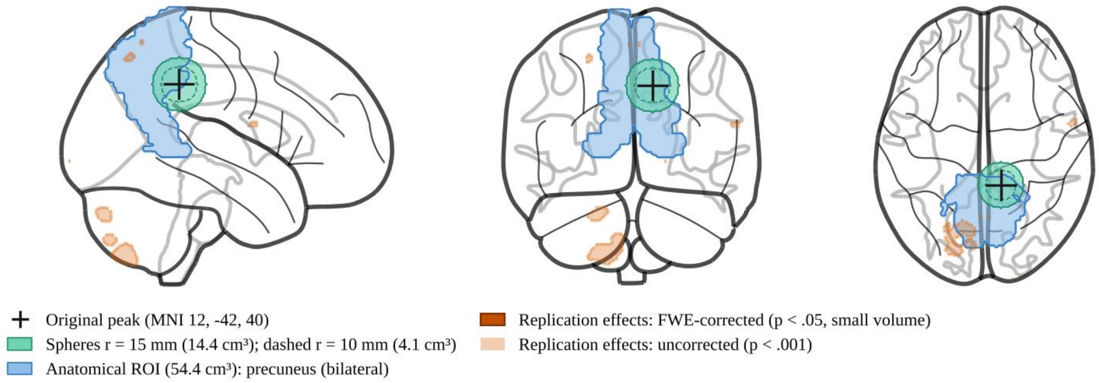


#### b. Unthresholded replication effect map (partial r)

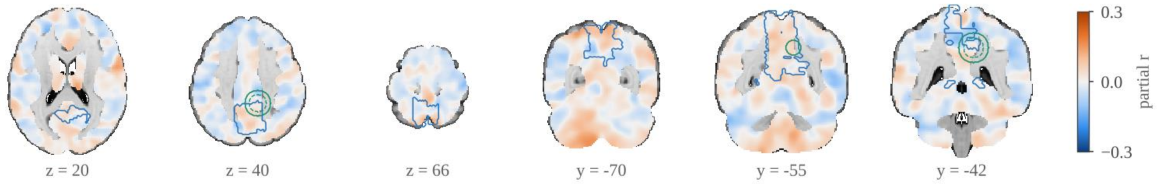


#### c. Largest replication effect per spatial criterion

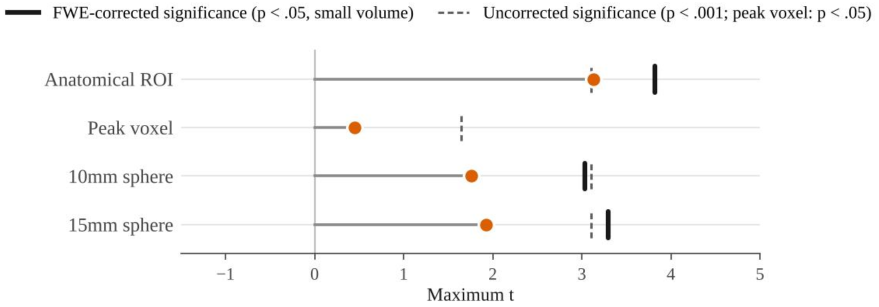


#### d. Replication design

*Predictor construct*
Subjective sleep quality

*Operationalization*
PSQI global score, continuous (higher = poorer sleep)

*Replication sample*
N = 481 (MNC, BiDirect); patients with MDD (model within MDD)

*Original sample*
N = 114; patients with MDD (model within MDD)

*Model*
Multiple regression within MDD, one-sided negative association with sleep quality; covariates age, sex, years of education, TIV; absolute threshold masking

*Note.* (a) Glass-brain projections of the spatial criteria: original peak (cross), spheres around the original peak (teal), anatomical ROI (blue) and replication effects in the original direction: dark orange, FWE-corrected $p < .05$ (small-volume correction within the respective spatial criterion); semi-transparent orange, uncorrected $p < .001$. (b) Unthresholded replication effect map (partial r). (c) Largest replication effect (maximum t) within each spatial criterion; orange = original direction, blue = opposite direction. (d) Replication design. Abbreviations: FWE, family-wise error; ROI, region of interest; TIV, total intracranial volume; MNC, Münster Neuroimaging Cohort; PSQI, Pittsburgh Sleep Quality Index; MDD, major depressive disorder; HC, healthy controls.

### Figure S20. Replication of Mutschler et al. (2019): smaller left mid-insula gray matter volume in unmedicated MDD vs. healthy controls

#### a. Spatial criteria and replication clusters

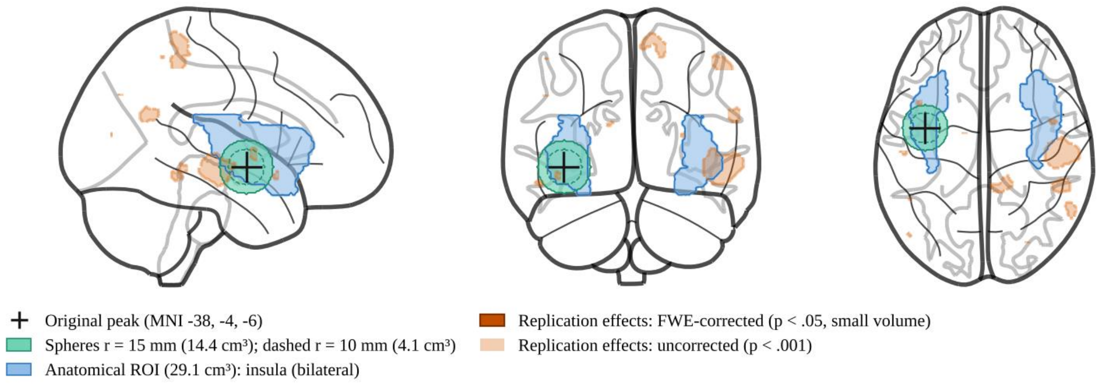


#### b. Unthresholded replication effect map (partial r)

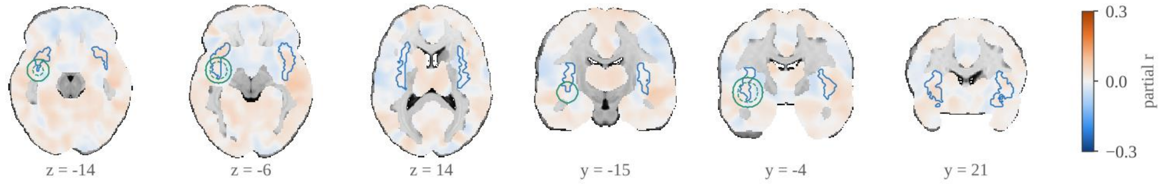


#### c. Largest replication effect per spatial criterion

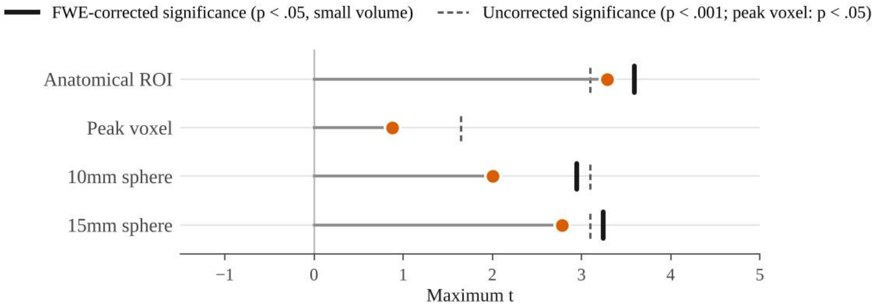


#### d. Replication design

*Predictor construct*
MDD diagnosis

*Operationalization*
Diagnosis by SCID-IV (MINI in BiDirect)

*Replication sample*
N = 2,608 (MACS, MNC, BiDirect); MDD n = 442, HC n = 2,166; unmedicated MDD

*Original sample*
N = 52; MDD n = 26, HC n = 26; unmedicated MDD

*Model*
Cross-sectional two-group ANCOVA, one-sided MDD < HC; covariates age, sex, years of education, TIV, scanner dummies

*Note.* (a) Glass-brain projections of the spatial criteria: original peak (cross), spheres around the original peak (teal), anatomical ROI (blue) and replication effects in the original direction: dark orange, FWE-corrected $p < .05$ (small-volume correction within the respective spatial criterion); semi-transparent orange, uncorrected $p < .001$. (b) Unthresholded replication effect map (partial r). (c) Largest replication effect (maximum t) within each spatial criterion; orange = original direction, blue = opposite direction. (d) Replication design. Abbreviations: FWE, family-wise error; ROI, region of interest; TIV, total intracranial volume; MACS, Marburg-Münster Affective Disorders Cohort Study; MNC, Münster Neuroimaging Cohort; MDD, major depressive disorder; HC, healthy controls; SCID-IV, Structured Clinical Interview for DSM-IV; MINI, Mini-International Neuropsychiatric Interview; ANCOVA, analysis of covariance.

Figure S21. Replication of Opel et al. (2015): smaller medial prefrontal gray matter volume with higher body-mass index

##### a. Spatial criteria and replication clusters

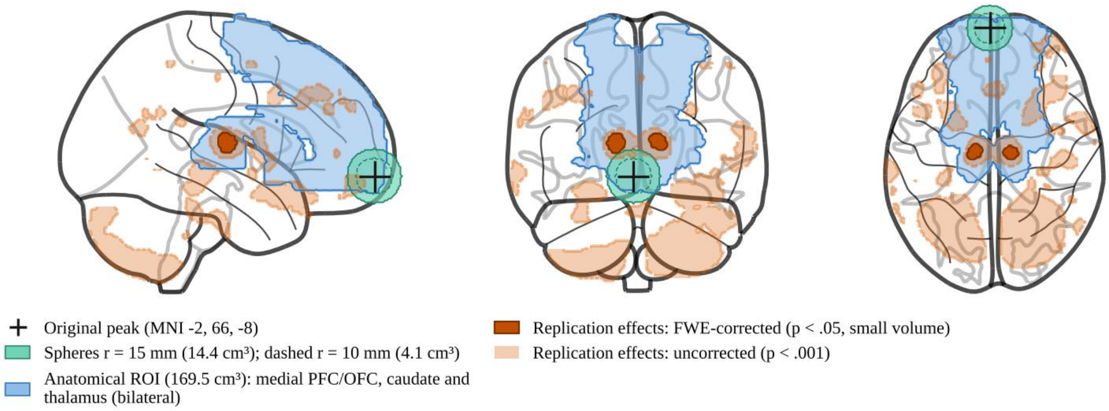


##### b. Unthresholded replication effect map (partial r)

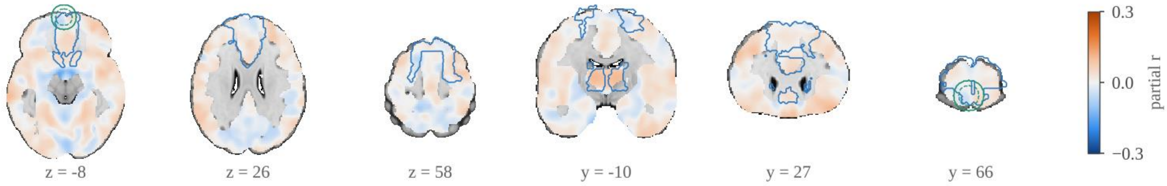


##### c. Largest replication effect per spatial criterion

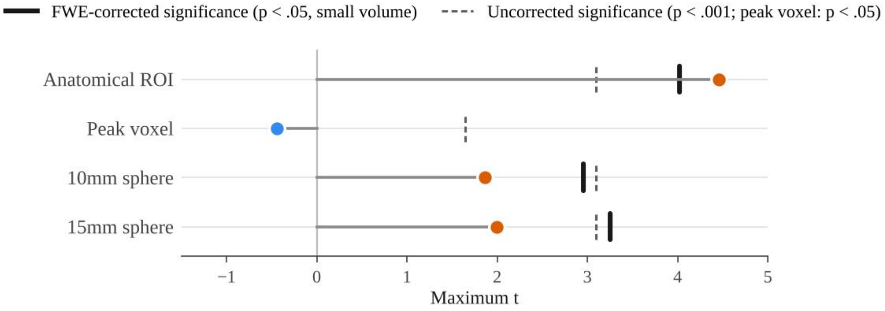


##### d. Replication design

*Predictor construct*
Body-mass index

*Operationalization*
BMI ($kg/m^2$), continuous, mean-centred

*Replication sample*
N = 1,402 (MACS, BiDirect); MDD n = 701, HC n = 701, matched on BMI, age and sex

*Original sample*
N = 279; MDD n = 140, HC n = 139, matched on BMI, age and sex

*Model*
Cross-sectional multiple regression (MDD and HC pooled), one-sided negative association; covariates age, sex, scanner site, cohort, TIV

*Note.* (a) Glass-brain projections of the spatial criteria: original peak (cross), spheres around the original peak (teal), anatomical ROI (blue) and replication effects in the original direction: dark orange, FWE-corrected $p < .05$ (small-volume correction within the respective spatial criterion); semi-transparent orange, uncorrected $p < .001$. (b) Unthresholded replication effect map (partial r). (c) Largest replication effect (maximum t) within each spatial criterion; orange = original direction, blue = opposite direction. (d) Replication design. Abbreviations: FWE, family-wise error; ROI, region of interest; TIV, total intracranial volume; MACS, Marburg-Münster Affective Disorders Cohort Study; BMI, body-mass index; MDD, major depressive disorder; HC, healthy controls; PFC, prefrontal cortex; OFC, orbitofrontal cortex.

### Figure S22. Replication of Redlich et al. (2015): greater right amygdala gray matter volume with higher separation anxiety in healthy adults

#### a. Spatial criteria and replication clusters

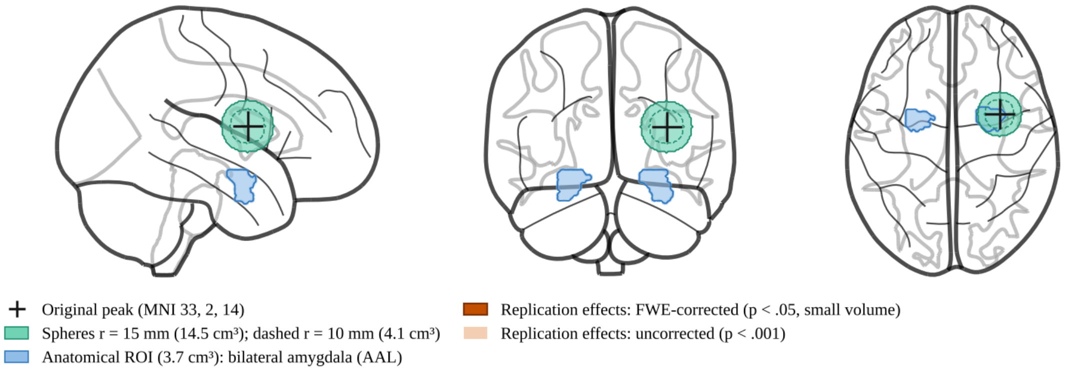



#### b. Unthresholded replication effect map (partial r)

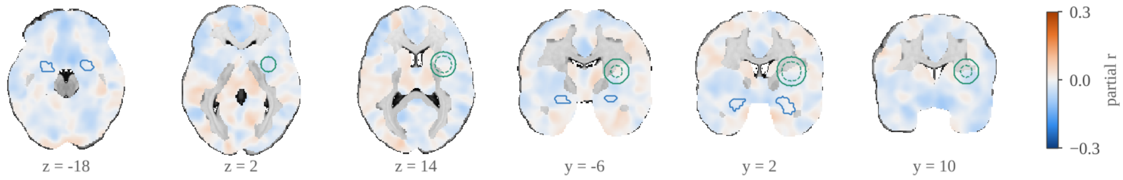



#### c. Largest replication effect per spatial criterion

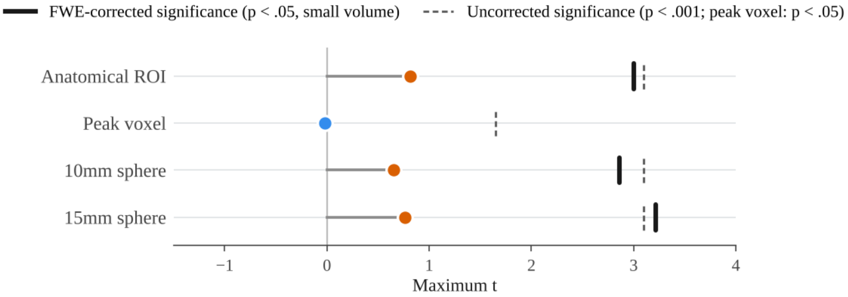



#### d. Replication design

*Predictor construct*
Separation anxiety (attachment)

*Operationalization*
RSQ separation anxiety subscale (10 items), continuous sum score (as in the original)

*Replication sample*
N = 1,042 (MACS); healthy adults without psychotropic medication

*Original sample*
N = 306; healthy adults without psychotropic medication

*Model*
Cross-sectional multiple regression, one-sided positive association; covariates age, sex, years of education, BDI, STAI-T, HAMA, scanner site

*Note.* (a) Glass-brain projections of the spatial criteria: original peak (cross), spheres around the original peak (teal), anatomical ROI (blue) and replication effects in the original direction: dark orange, FWE-corrected $p < .05$ (small-volume correction within the respective spatial criterion); semi-transparent orange, uncorrected $p < .001$. (b) Unthresholded replication effect map (partial r). (c) Largest replication effect (maximum t) within each spatial criterion; orange = original direction, blue = opposite direction. (d) Replication design. Abbreviations: FWE, family-wise error; ROI, region of interest; TIV, total intracranial volume; RSQ, Relationship Scales Questionnaire; BDI, Beck Depression Inventory; STAI-T, State-Trait Anxiety Inventory, trait; HAMA, Hamilton Anxiety Rating Scale; MACS, Marburg-Münster Affective Disorders Cohort Study.

Figure S23. Replication of Romanczuk-Seiferth et al. (2014): larger amygdala gray matter volume in healthy first-degree relatives of patients with MDD

##### a. Spatial criteria and replication clusters

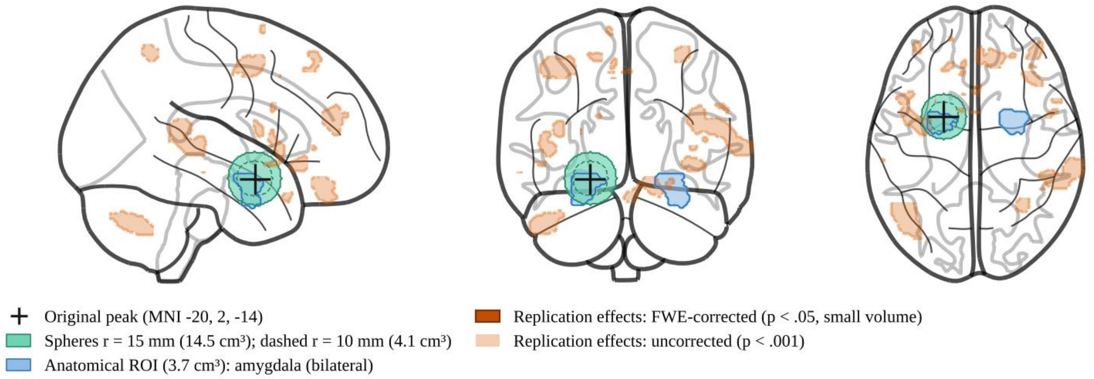


##### b. Unthresholded replication effect map (partial r)

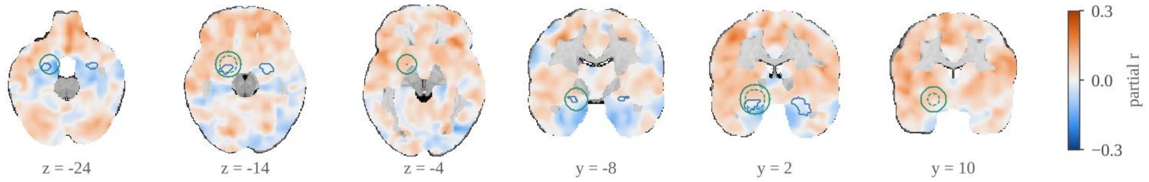


##### c. Largest replication effect per spatial criterion

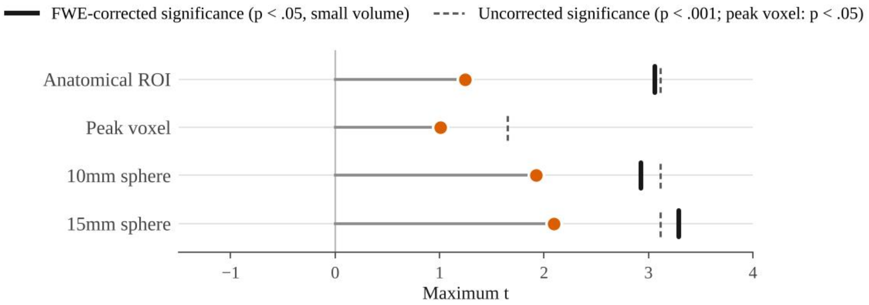


##### d. Replication design

*Predictor construct*
Familial risk for MDD

*Operationalization*
Healthy first-degree relatives of patients with MDD vs. HC without family history; absence of diagnosis by SCID-IV (MINI in BiDirect)

*Replication sample*
N = 399 (MACS); relatives n = 199, HC n = 200, age- and sex-matched

*Original sample*
N = 126; relatives n = 63, HC n = 63, age- and sex-matched

*Model*
Cross-sectional two-group ANCOVA, one-sided relatives > HC; covariates age, sex, MWT-B, scanner site, TIV (TIV added after preregistration)

*Note.* (a) Glass-brain projections of the spatial criteria: original peak (cross), spheres around the original peak (teal), anatomical ROI (blue) and replication effects in the original direction: dark orange, FWE-corrected $p < .05$ (small-volume correction within the respective spatial criterion); semi-transparent orange, uncorrected $p < .001$. (b) Unthresholded replication effect map (partial r). (c) Largest replication effect (maximum t) within each spatial criterion; orange = original direction, blue = opposite direction. (d) Replication design. Abbreviations: FWE, family-wise error; ROI, region of interest; TIV, total intracranial volume; MACS, Marburg-Münster Affective Disorders Cohort Study; MDD, major depressive disorder; HC, healthy controls; SCID-IV, Structured Clinical Interview for DSM-IV; MINI, Mini-International Neuropsychiatric Interview; MWT-B, Mehrfachwahl-Wortschatz-Intelligenztest (verbal IQ); ANCOVA, analysis of covariance.

Figure S24. Replication of Sartorius et al. (2016): increase in temporal (hippocampus/amygdala) gray matter volume after electroconvulsive therapy

#### a. Spatial criteria and replication clusters

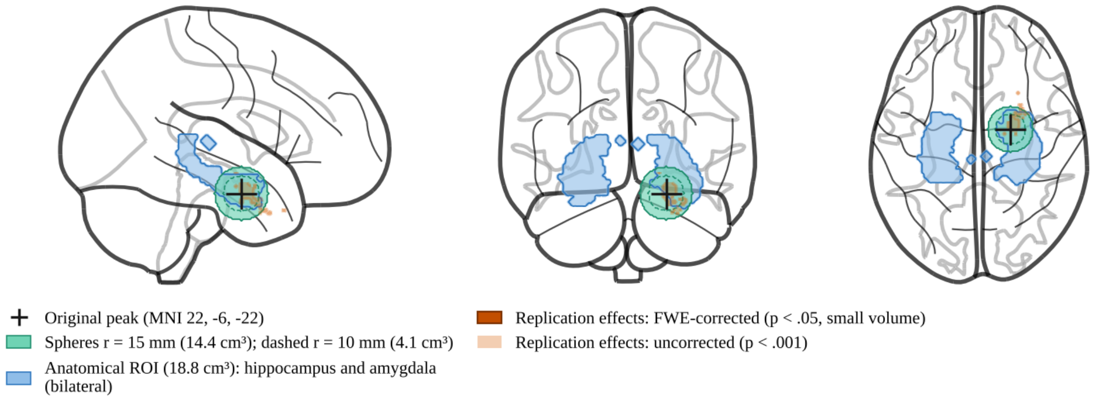


#### b. Unthresholded replication effect map (partial r)

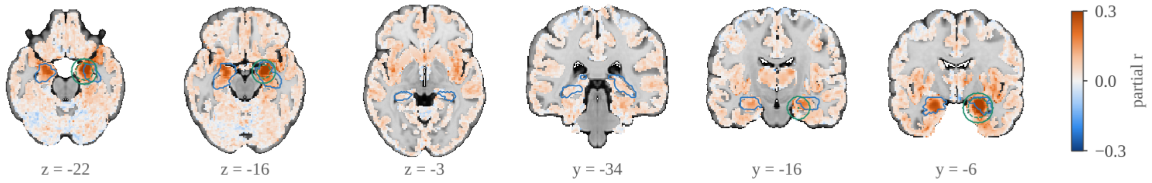


#### c. Largest replication effect per spatial criterion

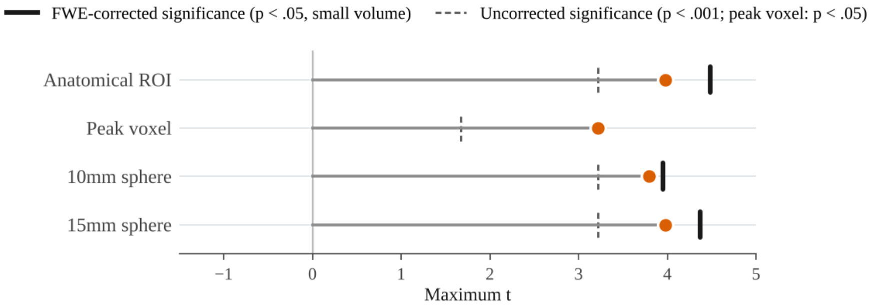


#### d. Replication design

*Predictor construct*
Electroconvulsive therapy

*Operationalization*
MRI before vs. after an ECT series

*Replication sample*
N = 34 (PING, MNC); patients with MDD receiving ECT

*Original sample*
N = 18; patients with a depressive episode receiving ECT

*Model*
Longitudinal within-subject comparison, one-sided post > pre; covariate age (sex and TIV omitted after preregistration, following the CAT12 recommendation for longitudinal models)

*Note.* (a) Glass-brain projections of the spatial criteria: original peak (cross), spheres around the original peak (teal), anatomical ROI (blue) and replication effects in the original direction: dark orange, FWE-corrected $p < .05$ (small-volume correction within the respective spatial criterion); semi-transparent orange, uncorrected $p < .001$. (b) Unthresholded replication effect map (partial r). (c) Largest replication effect (maximum t) within each spatial criterion; orange = original direction, blue = opposite direction. (d) Replication design. Abbreviations: FWE, family-wise error; ROI, region of interest; TIV, total intracranial volume; MNC, Münster Neuroimaging Cohort; ECT, electroconvulsive therapy; MDD, major depressive disorder.

Figure S25. Replication of Straub et al. (2019): smaller hippocampal gray matter volume in young adults with MDD vs. healthy controls

##### a. Spatial criteria and replication clusters

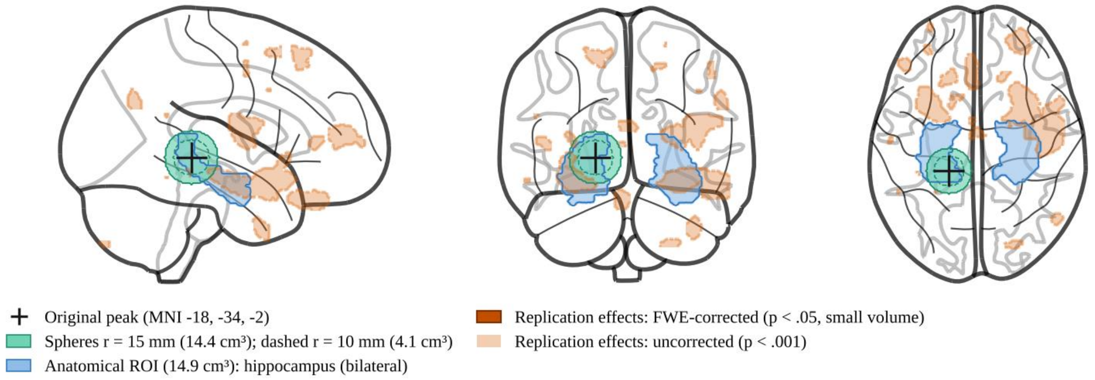


##### b. Unthresholded replication effect map (partial r)

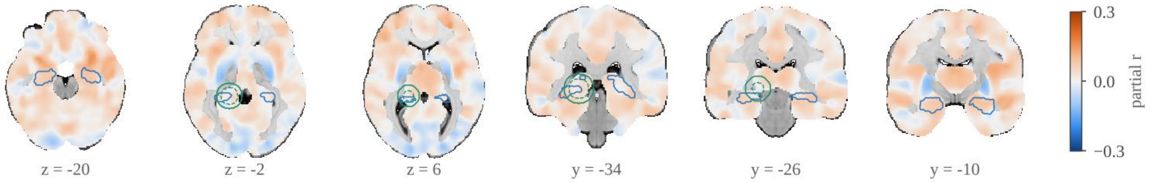


##### c. Largest replication effect per spatial criterion

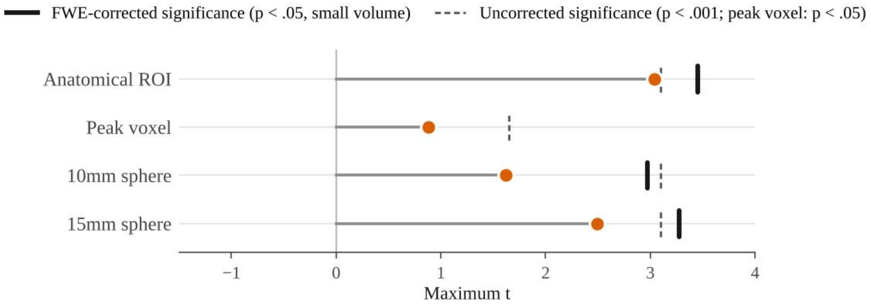


##### d. Replication design

*Predictor construct*
MDD diagnosis

*Operationalization*
Diagnosis by SCID-IV (MINI in BiDirect)

*Replication sample*
N = 803 (MACS, MNC); MDD n = 206, HC n = 597; aged 18–27

*Original sample*
N = 103; MDD n = 60, HC n = 43; aged 12–27 (incl. adolescents)

*Model*
Cross-sectional two-group ANCOVA, one-sided MDD < HC; covariates age, sex, TIV, scanner site

*Note.* (a) Glass-brain projections of the spatial criteria: original peak (cross), spheres around the original peak (teal), anatomical ROI (blue) and replication effects in the original direction: dark orange, FWE-corrected $p < .05$ (small-volume correction within the respective spatial criterion); semi-transparent orange, uncorrected $p < .001$. (b) Unthresholded replication effect map (partial r). (c) Largest replication effect (maximum t) within each spatial criterion; orange = original direction, blue = opposite direction. (d) Replication design. Abbreviations: FWE, family-wise error; ROI, region of interest; TIV, total intracranial volume; MACS, Marburg-Münster Affective Disorders Cohort Study; MNC, Münster Neuroimaging Cohort; MDD, major depressive disorder; HC, healthy controls; SCID-IV, Structured Clinical Interview for DSM-IV; MINI, Mini-International Neuropsychiatric Interview; ANCOVA, analysis of covariance.

Figure S26. Replication of Vai et al. (2020): smaller gray matter volume in bipolar vs. unipolar depression and healthy controls (right hippocampal–temporal cluster)

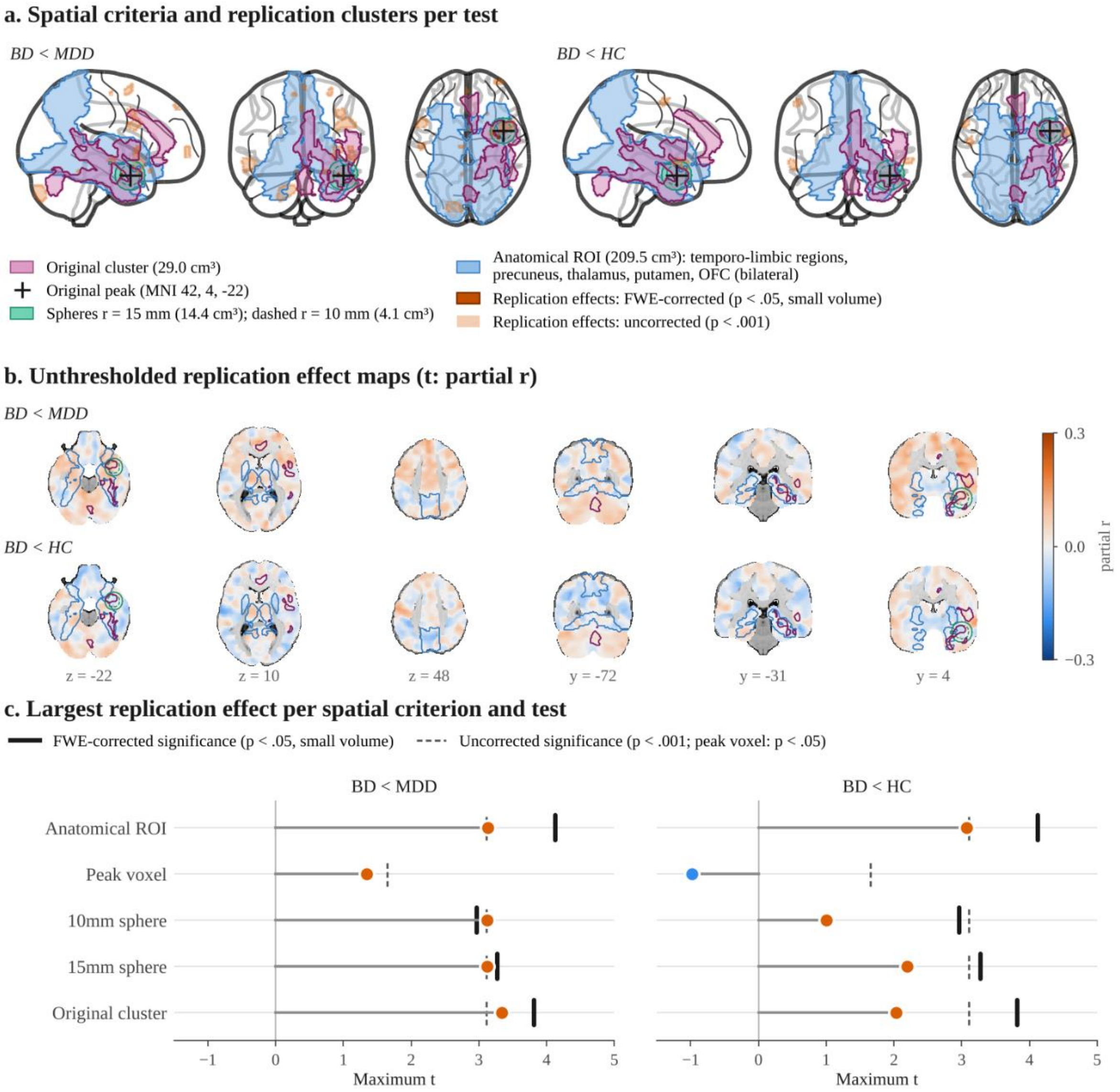



#### d. Replication design

*Predictor construct*
Diagnosis (BD, MDD, healthy controls)

*Operationalization*
Diagnosis by SCID-IV (MINI in BiDirect)

*Replication sample*
N = 528 (MACS, MNC); BD n = 176, MDD n = 176, HC n = 176

*Original sample*
N = 222; BD-I n = 74, MDD n = 74, HC n = 74

*Model*
ANCOVA (BD, MDD, HC); one-sided t-contrasts BD < MDD and BD < HC, both required (tested as t-contrasts instead of post hoc tests); covariates age, sex, TIV, medication load, number of previous episodes, three scanner dummies (added after preregistration)

*Note.* (a) Glass-brain projections of the spatial criteria: original cluster (magenta), original peak (cross), spheres around the original peak (teal), anatomical ROI (blue) and replication effects (F-contrast, undirected): dark orange, FWE-corrected $p < .05$ (small-volume correction within the respective spatial criterion); semi-transparent orange, uncorrected $p < .001$. (b) Unthresholded replication effect map , undirected. (c) Largest replication effect (maximum F) within each spatial criterion. (d) Replication design. Abbreviations: FWE, family-wise error; ROI, region of interest; TIV, total intracranial volume; MACS, Marburg-Münster Affective Disorders Cohort Study; BD, bipolar disorder; OFC, orbitofrontal cortex; MDD, major depressive disorder; BD-I, bipolar I disorder; HC, healthy controls; SCID-IV, Structured Clinical Interview for DSM-IV; MINI, Mini-International Neuropsychiatric Interview; MNC, Münster Neuroimaging Cohort; ANCOVA, analysis of covariance.

Figure S27. Replication of Webb et al. (2014): smaller anterior cingulate gray matter volume with higher mild depressive symptoms in healthy adults

**a. Spatial criteria and replication clusters**

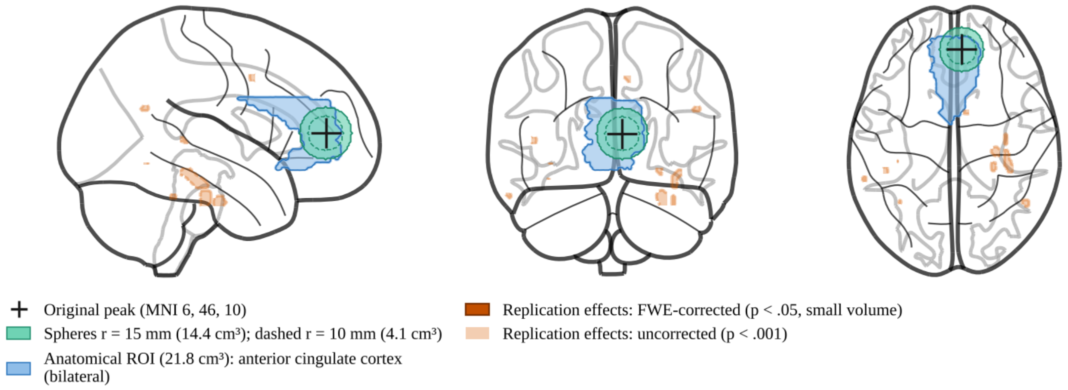


**b. Unthresholded replication effect map (partial r)**

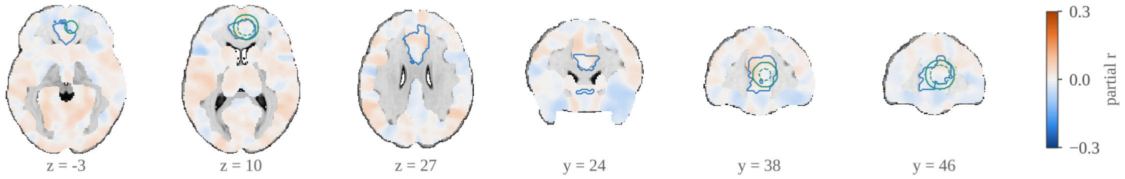


**c. Largest replication effect per spatial criterion**

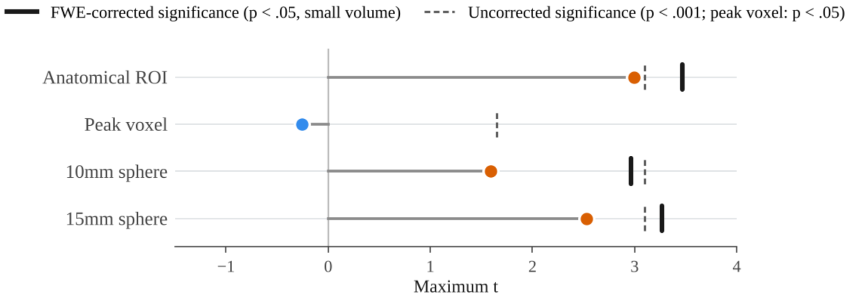


**d. Replication design**

*Predictor construct*
Mild depressive symptoms

*Operationalization*
BDI score (square-root transformed), continuous

*Replication sample*
N = 1,768 (MACS, MNC); healthy adults aged 18–65

*Original sample*
N = 54; healthy adults aged 18–45

*Model*
Cross-sectional multiple regression, one-sided negative association; covariates age, sex, scanner (3 dummies)

*Note.* (a) Glass-brain projections of the spatial criteria: original peak (cross), spheres around the original peak (teal), anatomical ROI (blue) and replication effects in the original direction: dark orange, FWE-corrected $p < .05$ (small-volume correction within the respective spatial criterion); semi-transparent orange, uncorrected $p < .001$. (b) Unthresholded replication effect map (partial r). (c) Largest replication effect (maximum t) within each spatial criterion; orange = original direction, blue = opposite direction. (d) Replication design. Abbreviations: FWE, family-wise error; ROI, region of interest; TIV, total intracranial volume; MACS, Marburg-Münster Affective Disorders Cohort Study; MNC, Münster Neuroimaging Cohort; BDI, Beck Depression Inventory.

### Figure S28. Replication of Wu et al. (2021): age-dependent association of perceived stress with orbitofrontal, insula and amygdala gray matter volume

#### a. Spatial criteria and replication clusters

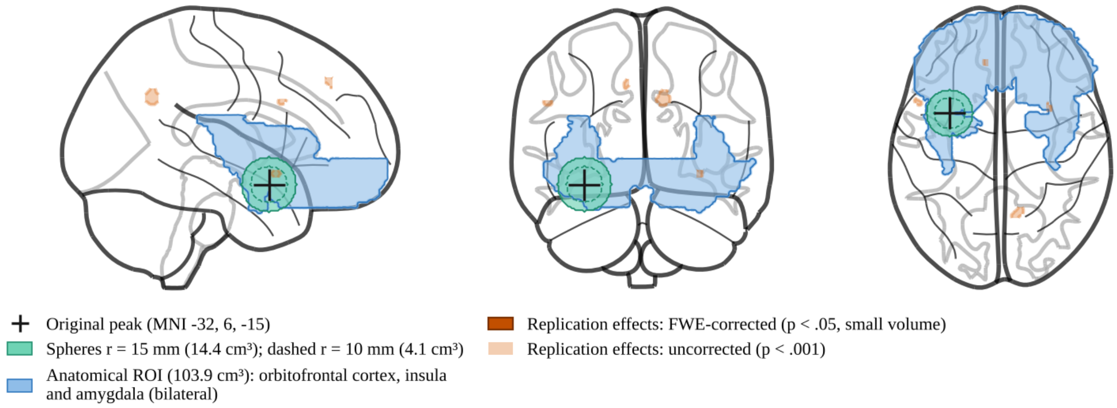


#### b. Unthresholded replication effect map (partial r)

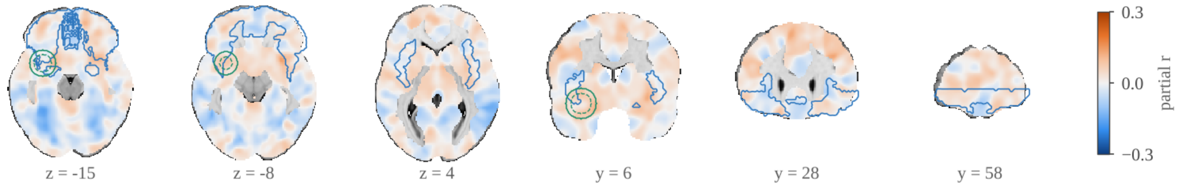


#### c. Largest replication effect per spatial criterion

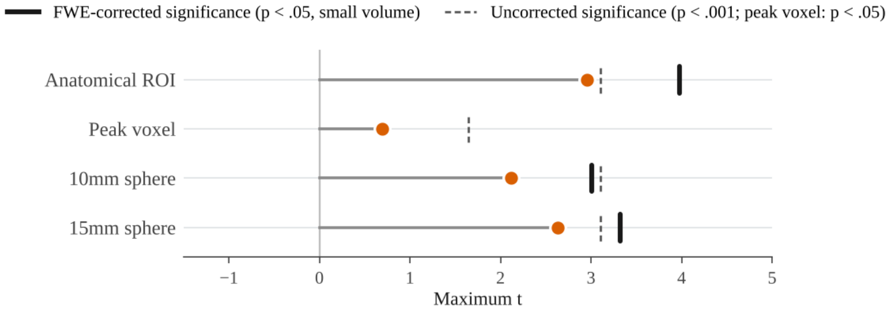


#### d. Replication design

*Predictor construct*
Perceived stress × age group

*Operationalization*
PSS total score × age group (adolescents 18–21 vs. middle-aged adults 30–45 years)

*Replication sample*
N = 527 (MACS, MNC); adolescents n = 134, middle-aged adults n = 393; healthy adults

*Original sample*
N = 52; adolescents n = 26, middle-aged adults n = 26; healthy adults

*Model*
Regression with PSS × age-group interaction, directed (positive in adolescents, negative in middle-aged adults); covariates sex, IQ, TIV

*Note.* (a) Glass-brain projections of the spatial criteria: original peak (cross), spheres around the original peak (teal), anatomical ROI (blue) and replication effects in the original direction: dark orange, FWE-corrected $p < .05$ (small-volume correction within the respective spatial criterion); semi-transparent orange, uncorrected $p < .001$. (b) Unthresholded replication effect map (partial r). (c) Largest replication effect (maximum t) within each spatial criterion; orange = original direction, blue = opposite direction. (d) Replication design. Abbreviations: FWE, family-wise error; ROI, region of interest; TIV, total intracranial volume; MACS, Marburg-Münster Affective Disorders Cohort Study; MNC, Münster Neuroimaging Cohort; PSS, Perceived Stress Scale; IQ, intelligence quotient.

Figure S29. Replication of Yang et al. (2015): smaller medial prefrontal/anterior cingulate gray matter volume with higher family socioeconomic status

#### a. Spatial criteria and replication clusters

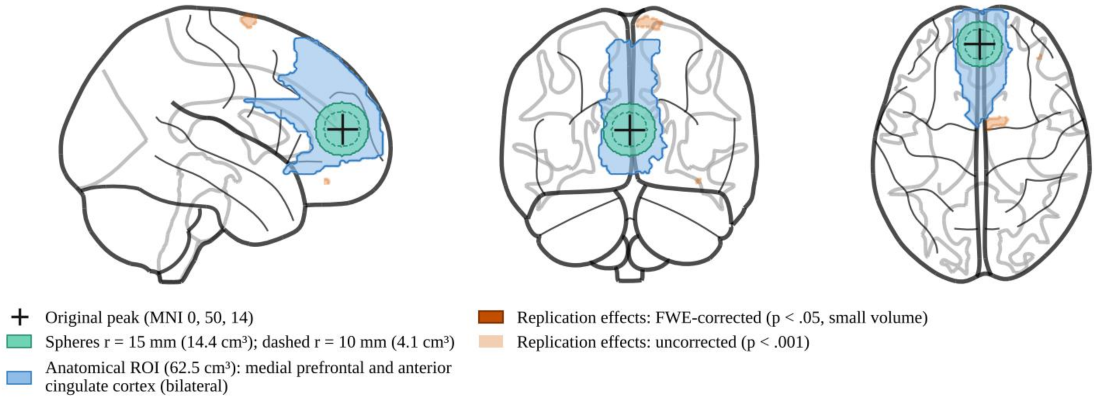



#### b. Unthresholded replication effect map (partial r)

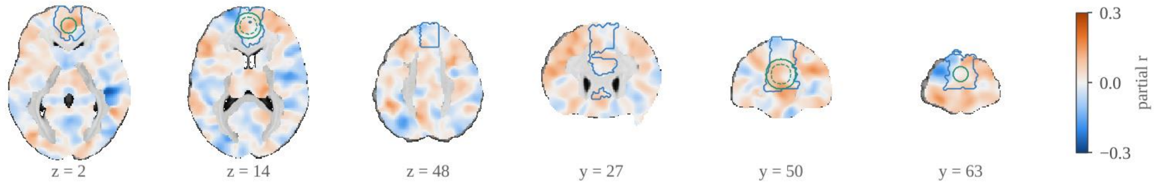



#### c. Largest replication effect per spatial criterion

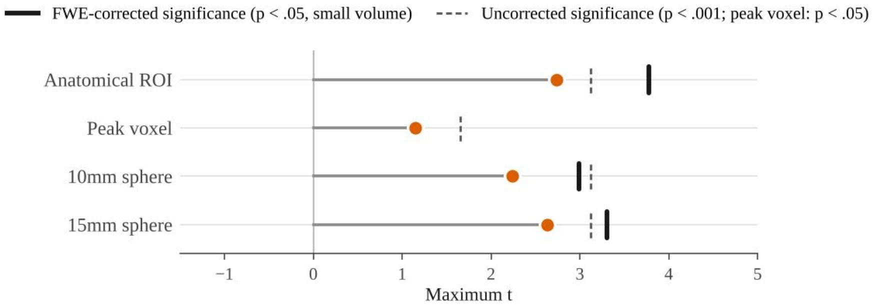



#### d. Replication design

*Predictor construct*
Family socioeconomic status

*Operationalization*
Mean parental years of education (original: composite of parental education and family income)

*Replication sample*
N = 301 (MACS); healthy young adults aged 18–27

*Original sample*
N = 253; healthy young adults aged 18–27

*Model*
Cross-sectional multiple regression, one-sided negative association; covariates age, sex, TIV, scanner dummies (added after preregistration)

*Note.* (a) Glass-brain projections of the spatial criteria: original peak (cross), spheres around the original peak (teal), anatomical ROI (blue) and replication effects in the original direction: dark orange, FWE-corrected $p < .05$ (small-volume correction within the respective spatial criterion); semi-transparent orange, uncorrected $p < .001$. (b) Unthresholded replication effect map (partial r). (c) Largest replication effect (maximum t) within each spatial criterion; orange = original direction, blue = opposite direction. (d) Replication design. Abbreviations: FWE, family-wise error; ROI, region of interest; TIV, total intracranial volume; MACS, Marburg-Münster Affective Disorders Cohort Study; SES, socioeconomic status.

### Figure S30. Replication of Yin et al. (2021): smaller right insula gray matter volume with poorer sleep quality

#### a. Spatial criteria and replication clusters

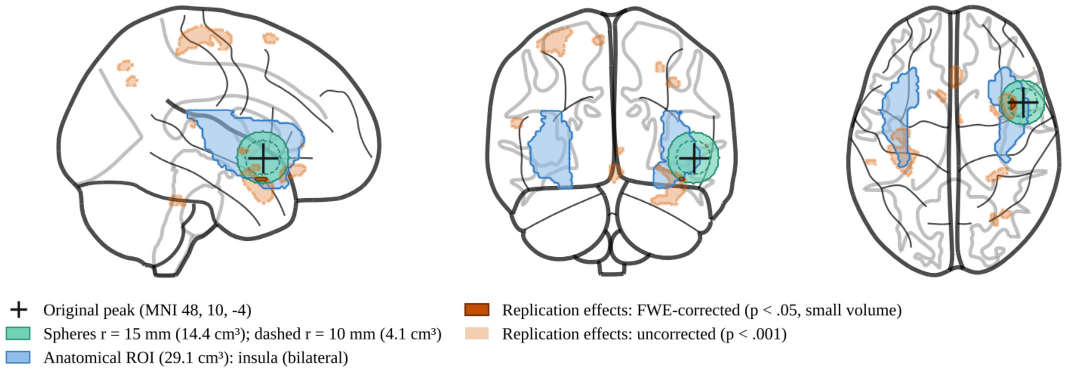



#### b. Unthresholded replication effect map (partial r)

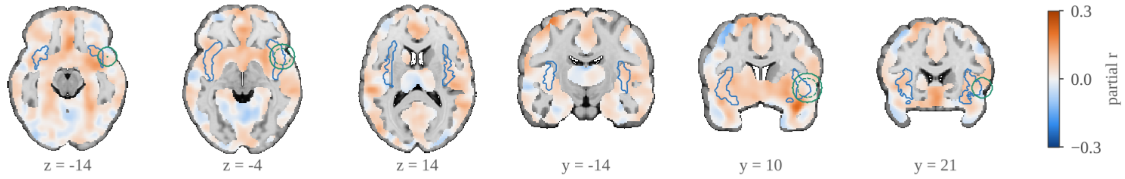



#### c. Largest replication effect per spatial criterion

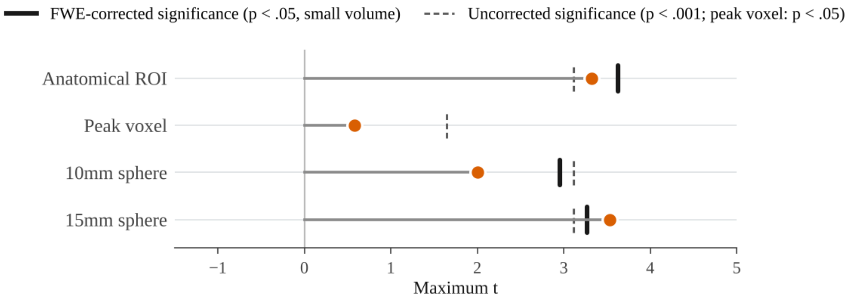



*Rating note: in this contrast, the anatomical ROI (uncorrected) and 15 mm sphere (FWE-corrected and uncorrected) criteria are met. The finding was nevertheless rated as not replicated, because the original finding is a mediation effect (insular GMV mediating sleep quality and depressive symptoms), of which only this one path could be tested voxel-wise (Table S10).*

#### d. Replication design

*Predictor construct*
Sleep quality

*Operationalization*
PSQI global score, continuous (higher = poorer sleep)

*Replication sample*
N = 442 (BiDirect, MNC); healthy adults aged 17–55, not restricted to students

*Original sample*
N = 370; healthy college students aged 17–27

*Model*
Regression of GMV on PSQI (one path of the original mediation model), one-sided negative association; covariates age, sex, TIV, cohort; absolute threshold masking 0.2, as in the original (preregistered: 0.1)

*Note.* Analysis-mask note: absolute threshold masking of 0.2, as in the original (preregistered: 0.1, the standard value), so the analysis mask is smaller than in the other replications (86% of the anatomical ROI and 89% of the 15 mm sphere have data). Rating note: the anatomical ROI (uncorrected) and 15 mm sphere (FWE) criteria are met in this contrast but were rated as not met, because the contrast covers only one path of the original mediation model. (a) Glass-brain projections of the spatial criteria: original peak (cross), spheres around the original peak (teal), anatomical ROI (blue) and replication effects in the original direction: dark orange, FWE-corrected $p < .05$ (small-volume correction within the respective spatial criterion); semi-transparent orange, uncorrected $p < .001$. (b) Unthresholded replication effect map (partial r). (c) Largest replication effect (maximum t) within each spatial criterion; orange = original direction, blue = opposite direction. (d) Replication design. Abbreviations: FWE, family-wise error; ROI, region of interest; TIV, total intracranial volume; MNC, Münster Neuroimaging Cohort; PSQI, Pittsburgh Sleep Quality Index.

### Figure S31. Replication of Zhao et al. (2017): smaller orbitofrontal, putamen and thalamus gray matter volume in MDD and social anxiety disorder vs. controls

#### a. Spatial criteria and replication clusters

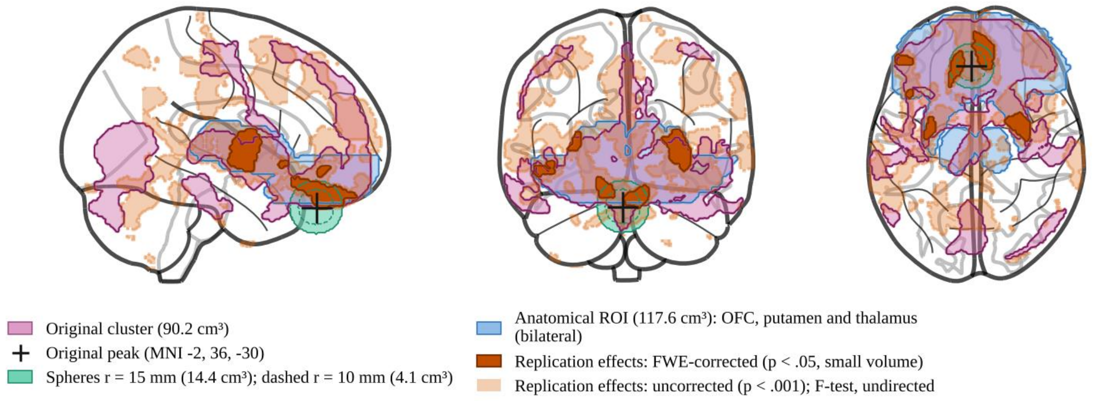


#### b. Unthresholded replication effect map (partial η, F-test)

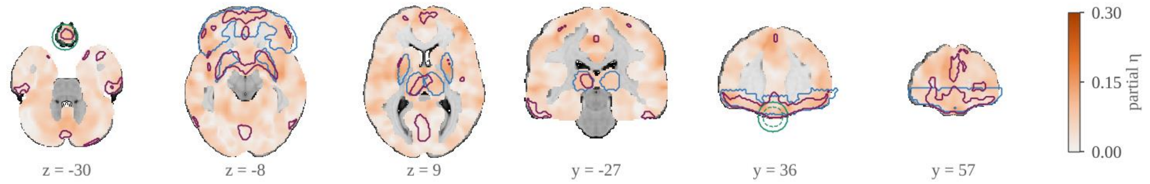


#### c. Largest replication effect per spatial criterion

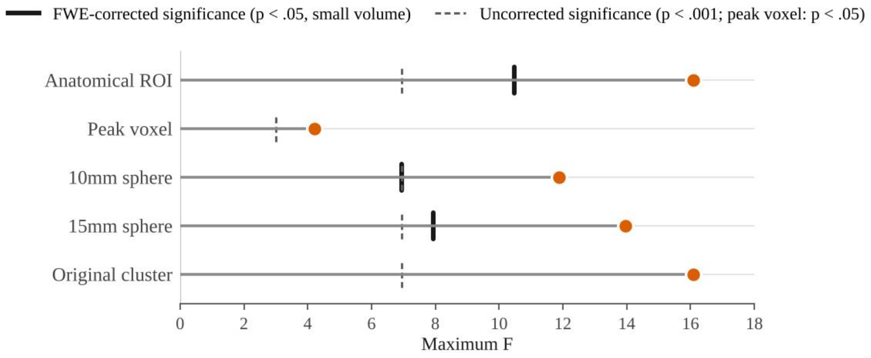


*Direction check: the F-test shown here is undirected. The rating rests on the directed t-contrasts (maps not shown; values from the double-check sheet): MDD < HC and SAD < HC both met the uncorrected anatomical-ROI criterion (partial r = .12 and .10, hypothesized direction), so this criterion was rated as met; MDD < HC, but not SAD < HC, also met the FWE-corrected anatomical criterion, so the FWE criterion was rated as not met. No other criterion was met by both contrasts.*

#### d. Replication design

*Predictor construct*
Diagnosis (MDD, social anxiety disorder, healthy controls)

*Operationalization*
Diagnosis by SCID-IV (MINI in BiDirect)

*Replication sample*
N = 1,247 (MACS, TIP); non-comorbid, medication-naive patients with MDD or SAD, and HC

*Original sample*
N = 102; MDD n = 37, SAD n = 24, HC n = 41; non-comorbid, medication-naive patients

*Model*
ANCOVA (MDD, SAD, HC); success rated on the directed t-contrasts MDD < HC and SAD < HC, both required (as preregistered); panels a–c show the main effect of diagnosis (F-test); covariates age, sex, TIV, scanner site

*Note.* (a) Glass-brain projections of the spatial criteria: original cluster (magenta), original peak (cross), spheres around the original peak (teal), anatomical ROI (blue) and replication effects (F-contrast, undirected): dark orange, FWE-corrected $p < .05$ (small-volume correction within the respective spatial criterion); semi-transparent orange, uncorrected $p < .001$. (b) Unthresholded replication effect map , undirected. (c) Largest replication effect (maximum F) within each spatial criterion. (d) Replication design. Abbreviations: FWE, family-wise error; ROI, region of interest; TIV, total intracranial volume; MACS, Marburg-Münster Affective Disorders Cohort Study; SAD, social anxiety disorder; MDD, major depressive disorder; HC, healthy controls; SCID-IV, Structured Clinical

Interview for DSM-IV; MINI, Mini-International Neuropsychiatric Interview; OFC, orbitofrontal cortex; ANCOVA, analysis of covariance.

Figure S32. Replication of R. Zhou et al. (2021): greater right parahippocampal gray matter volume in high- vs. low-social-functioning MDD

**a. Spatial criteria and replication clusters**

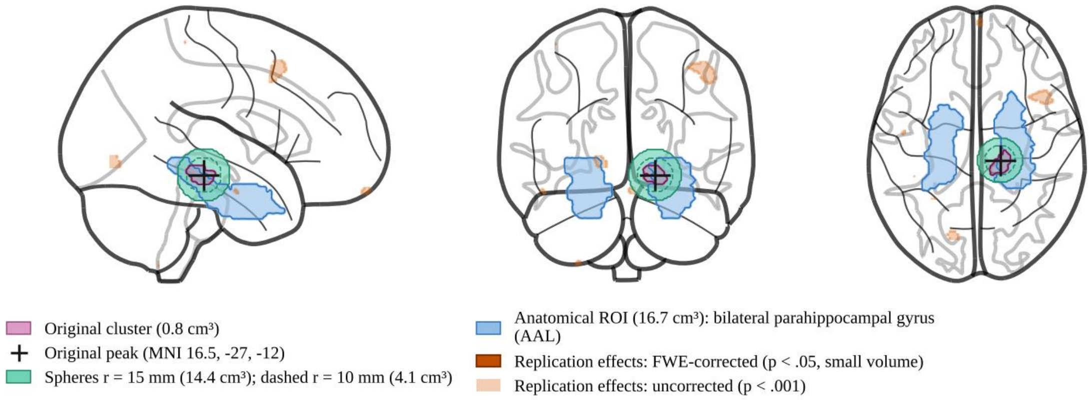


**b. Unthresholded replication effect map (partial r)**

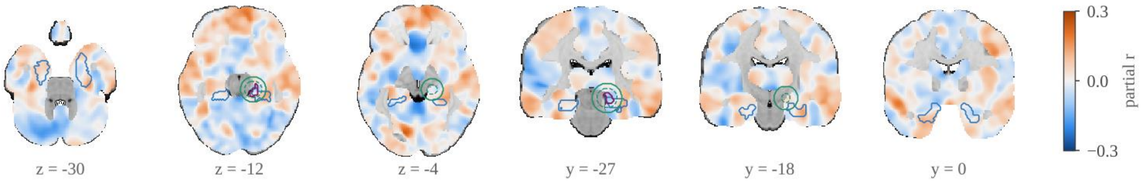


**c. Largest replication effect per spatial criterion**

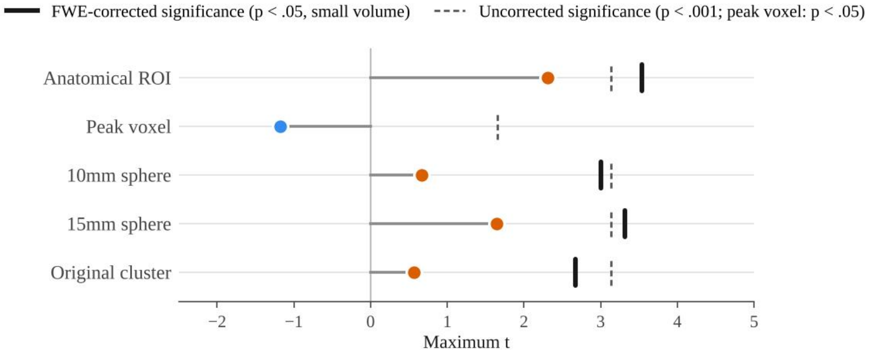


**d. Replication design**

*Predictor construct*
Social functioning (high vs. low)

*Operationalization*
WHODAS 2.0 total score, low SF $\geq 86$ (original: Sheehan Disability Scale, low SF $\geq 18$)

*Replication sample*
$N = 216$ (MACS, MNC); unmedicated patients with MDD

*Original sample*
$N = 109$; high SF $n = 46$, low SF $n = 63$; unmedicated patients with MDD

*Model*
Cross-sectional two-group ANCOVA, one-sided high SF > low SF; covariates age, sex, psychiatric comorbidity, scanner site, TIV

*Note.* (a) Glass-brain projections of the spatial criteria: original cluster (magenta), original peak (cross), spheres around the original peak (teal), anatomical ROI (blue) and replication effects in the original direction: dark orange, FWE-corrected $p < .05$ (small-volume correction within the respective spatial criterion); semi-transparent orange, uncorrected $p < .001$. (b) Unthresholded replication effect map (partial r). (c) Largest replication effect (maximum t) within each spatial criterion; orange = original direction, blue = opposite direction. A criterion is met when the dot lies right of its threshold: solid, FWE-corrected significance (small volume, $p < .05$); dashed, uncorrected significance ($p < .001$; peak voxel: $p < .05$). FWE thresholds from SPM small-volume correction (original cluster: random field theory, FWHM estimated from the t-map). (d) Replication design. Abbreviations: FWE, family-wise error; ROI, region of interest; TIV, total intracranial volume; SF, social functioning; WHODAS, WHO Disability

Assessment Schedule; MACS, Marburg-Münster Affective Disorders Cohort Study; MNC, Münster Neuroimaging Cohort; MDD, major depressive disorder; ANCOVA, analysis of covariance.

Figure S33. Replication of E. Zhou et al. (2024): greater left temporal and frontal gray matter volume in anxious vs. non-anxious MDD

##### a. Spatial criteria and replication clusters

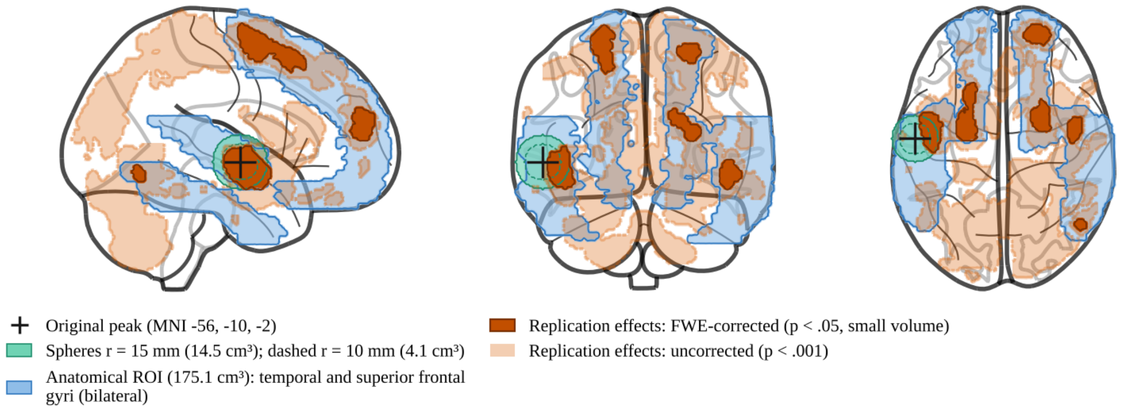



##### b. Unthresholded replication effect map (partial r)

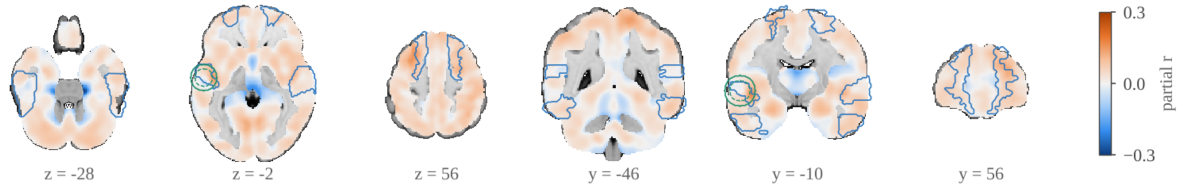



##### c. Largest replication effect per spatial criterion

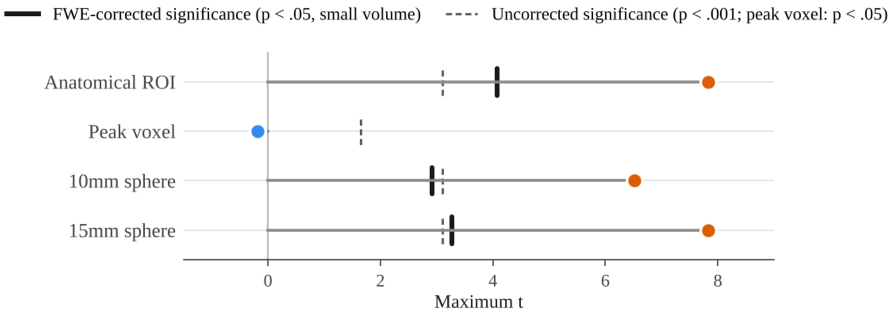



##### d. Replication design

*Predictor construct*
Anxious vs. non-anxious depression

*Operationalization*
HAMD-17 anxiety/somatization factor ≥ 7 (anxious) vs. < 7 (non-anxious), as in the original; MDD by SCID-IV (MINI in BiDirect)

*Replication sample*
N = 1,623 (MACS, MNC, BiDirect); patients with MDD

*Original sample*
N = 224; anxious n = 113, non-anxious n = 111; patients with MDD

*Model*
Cross-sectional two-group comparison, one-sided anxious > non-anxious; covariates not specified in the preregistration (model df imply 5 covariates)

*Note.* (a) Glass-brain projections of the spatial criteria: original peak (cross), spheres around the original peak (teal), anatomical ROI (blue) and replication effects in the original direction: dark orange, FWE-corrected $p < .05$ (small-volume correction within the respective spatial criterion); semi-transparent orange, uncorrected $p < .001$. (b) Unthresholded replication effect map (partial r). (c) Largest replication effect (maximum t) within each spatial criterion; orange = original direction, blue = opposite direction. (d) Replication design. Abbreviations: FWE, family-wise error; ROI, region of interest; TIV, total intracranial volume; MACS, Marburg-Münster Affective Disorders Cohort Study; MNC, Münster Neuroimaging Cohort; MDD, major depressive disorder; HC, healthy controls; SCID-IV, Structured Clinical Interview for DSM-IV; MINI, Mini-International Neuropsychiatric Interview; HAMD-17, Hamilton Depression Rating Scale, 17 items.

Figure S34. Replication of Zou et al. (2022): greater gray matter volume with higher physical activity (fusiform, precuneus, insula, inferior frontal gyrus)

**a. Spatial criteria and replication clusters**

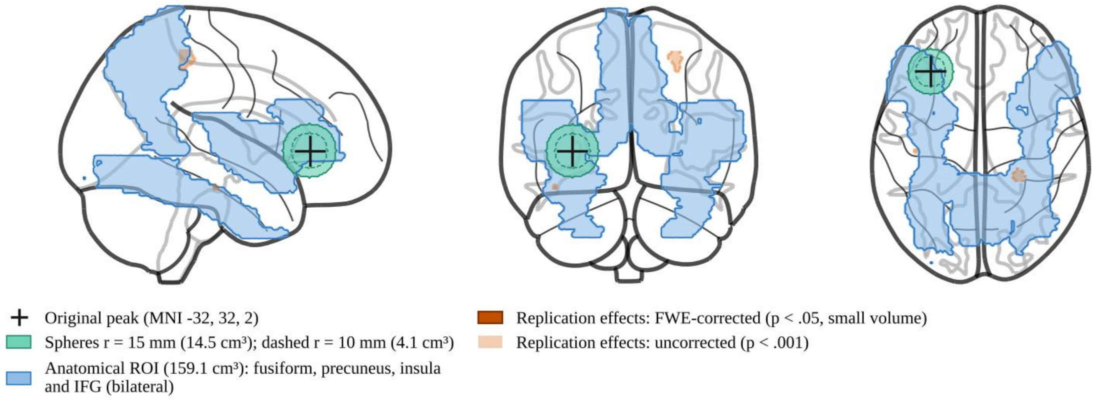


**b. Unthresholded replication effect map (partial r)**

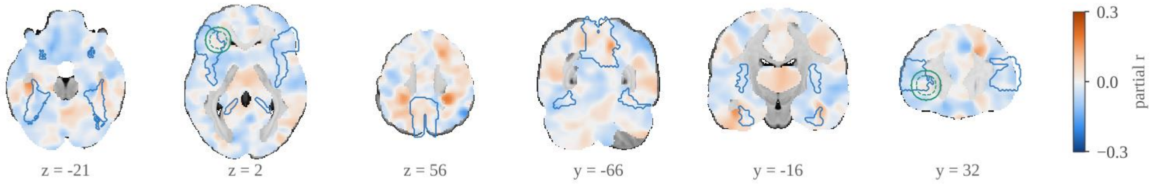


**c. Largest replication effect per spatial criterion**

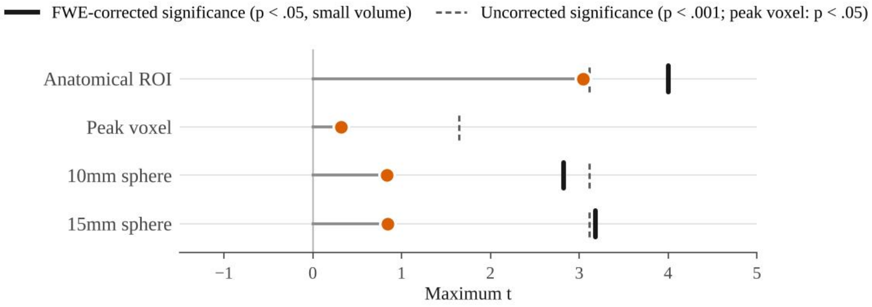


**d. Replication design**

*Predictor construct*
Physical activity

*Operationalization*
IPAQ total metabolic equivalent (MET-min/week; MACS 2-year follow-up), continuous (original: IPAQ-C)

*Replication sample*
N = 336 (MACS, MNC); young adults aged 18–35

*Original sample*
N = 251; young adults (college students, mean age 19 years)

*Model*
Cross-sectional multiple regression, one-sided positive association; covariates age, sex, TIV, scanner site

*Note.* (a) Glass-brain projections of the spatial criteria: original peak (cross), spheres around the original peak (teal), anatomical ROI (blue) and replication effects in the original direction: dark orange, FWE-corrected $p < .05$ (small-volume correction within the respective spatial criterion); semi-transparent orange, uncorrected $p < .001$. (b) Unthresholded replication effect map (partial r). (c) Largest replication effect (maximum t) within each spatial criterion; orange = original direction, blue = opposite direction. (d) Replication design. Abbreviations: FWE, family-wise error; ROI, region of interest; TIV, total intracranial volume; MACS, Marburg-Münster Affective Disorders Cohort Study; MNC, Münster Neuroimaging Cohort; MET, metabolic equivalent; IPAQ, International Physical Activity Questionnaire; IPAQ-C, International Physical Activity Questionnaire, Chinese version; IFG, inferior frontal gyrus.
